# AI-Enabled Electrocardiography for Heart Failure Prediction in Type 2 Diabetes: Insights from ECG-Flow-HF in the ACCORD Trial

**DOI:** 10.64898/2026.12.01.26369381

**Authors:** Seyed Reza Mirjalili, Zahra Heidari Meybodi, Koohyar Ahmadzadeh, Khashayar Farshid, Amirreza Sabhizadeh, Yalin Zheng, Gregory Y.H Lip, Rajiv Sankaranarayanan

## Abstract

**Background:** Type 2 diabetes mellitus (T2DM) increases heart failure (HF) risk two- to fourfold, but risk stratification is challenging. WATCH-DM and PREVENT-HF discriminate modestly. Natriuretic peptide thresholds are unstandardized; levels vary with age, chronic kidney disease (CKD), and obesity. AI-enabled electrocardiography (ECG) predicts HF but is unevaluated in diabetes.

**Methods:** In ACCORD participants without HF, baseline ECGs were analyzed with ECG-Flow-HF, a deep-learning model trained on >1 million ECGs. Cox models assessed associations; discrimination, reclassification and net benefit were compared with WATCH-DM and PREVENT-HF.

**Findings:** Of 8,458 participants (mean age 62.7 years; 38.6% women), 521 (6.2%) developed HF over a median 9.1(6.0–10.4) years. Independent of WATCH-DM components, the HR per SD of the ECG-Flow-HF 5-year output was 2.06(1.92–2.22). At 5 years (275 cases), AUC was 0.818 (0.795–0.841) for ECG-Flow-HF, 0.721(0.691–0.749) for WATCH-DM and 0.655 (0.622–0.688) for PREVENT-HF (both P<0.001); at 10 years the AUCs were 0.787, 0.696 and 0.652. The 5-year observed-to-expected ratio was 0.86(0.76–0.94) and the calibration slope 1.22(1.09–1.35). ECG-Flow-HF had 8.7(6.3–11.1) more true positives per 1,000 participants at a 5% threshold compared to WATCH-DM and adding that to WATCH-DM improved categorical reclassification (NRI 0.42 [0.33–0.56]). AUC exceeded 0.75 in participants with CKD (0.764), aged *≥*65 years (0.785) and with obesity (0.806).

**Interpretation:** ECG-Flow-HF supports HF risk assessment in T2DM. Prospective studies should test whether it is cost-effective versus natriuretic peptide-based screening, whether it monitors treatment response, and whether starting SGLT2 inhibitors, GLP-1 receptor agonists or lifestyle interventions guided by it reduces HF burden.

**Funding:** None.

**Evidence before this study:** People with diabetes are at increased risk of developing HF and are generally considered to have stage A HF. Risk models such as WATCH-DM, developed specifically for people with diabetes, and PREVENT-HF have been proposed to identify those at greatest risk, but their predictive performance remains modest. Annual natriuretic peptide testing has also been proposed for HF screening in this population. However, it may be difficult to implement widely, and peptide levels can be influenced by comorbidities common in diabetes, complicating the interpretation of thresholds. In addition, natriuretic peptides reflect myocardial stress and may identify an emerging HF process rather than predict risk before that process begins. AI-based ECG models have shown promising performance for HF prediction in previous studies, but they have not been evaluated specifically in people with diabetes.

**Added value of this study:** In this study, AI-based ECG analysis predicted HF better than the currently recommended risk models. Its performance remained clinically acceptable across subgroups with comorbidities that can influence natriuretic peptide levels, supporting its potential use in people with diabetes. In our previous studies, the model also outperformed NT-proBNP.

**Implications of all the available evidence:** These findings suggest that AI-based ECG analysis is a useful approach to HF screening in people with diabetes.

## Introduction

Diabetes is a major risk factor for heart failure (HF), creating a substantial clinical and economic burden. Of the estimated 38.4 million people with diabetes in the United States, up to 22% have HF^1^, and their risk of developing HF is two to four times that of people without diabetes^2^. HF can also emerge early: among people with newly diagnosed diabetes, it occurred more often than myocardial infarction (MI) or stroke over a median five-year follow-up^3^. Once it develops, HF is one of the strongest predictors of death in this population and carries a higher mortality risk than MI, stroke, or peripheral artery disease (PAD)^4^. The burden is also reflected in annual healthcare costs, which are approximately $26,544 per person for people with both diabetes and HF, compared with $12,229 for those with diabetes alone^5^. Despite these burdens, HF risk can be reduced through preventive measures, including blood pressure (BP) control, evidence-based medications such as angiotensin-converting enzyme inhibitors (ACEI) and sodium–glucose cotransporter 2 (SGLT2) inhibitors, and lifestyle and weight management^6,7^.

Although HF is often preventable, it remains underdiagnosed in people with diabetes^8^. Recommended approaches for early HF diagnosis include assessing symptoms at every clinical visit, measuring N-terminal pro-B-type natriuretic peptide (NT-proBNP) annually, and using clinical risk prediction tools such as PREVENT-HF and WATCH-DM^6,9–12^. However, diagnosis is challenging because approximately 75% of HF cases in this population involve preserved ejection fraction (HFpEF), which can be difficult to identify^9^. Symptoms may overlap with those of obesity and physical deconditioning^13,14^, and natriuretic peptide levels are lower in people with obesity and higher with age, atrial fibrillation (AF), and chronic kidney disease (CKD), all common in diabetes^6,14^. In addition, echocardiographic criteria for diastolic dysfunction vary^15^, and echocardiography is resource-intensive and operator-dependent, limiting its use as a universal screening tool^15^.

Recent studies suggest that artificial intelligence (AI) analysis of electrocardiograms (ECGs) may improve HF detection and prediction compared with conventional ECG interpretation^16–23^. Because ECGs are relatively inexpensive, widely accessible, and less operator-dependent than echocardiography, they may offer a practical approach to HF risk assessment^24,25^. We previously developed ECG-Flow-HF, a survival-based AI-ECG model trained on more than one million ECGs^26^. In an external cohort of individuals without cardiovascular disease symptoms, it significantly outperformed PREVENT-HF and other previously developed AI-based ECG models^26^. As people with diabetes may already undergo ECG testing when symptoms or signs of cardiac or vascular disease are present^6^, such ECGs could also provide an opportunity for opportunistic HF risk assessment.

Despite these promising findings, to our knowledge the performance of AI-based ECG models for HF prediction has not been evaluated specifically in a population with diabetes. This is an important gap because people with diabetes face a substantially elevated risk of HF, yet its early detection remains challenging. We therefore evaluated ECG-Flow-HF in people with diabetes to determine its ability to predict incident HF and assess its potential value for improving risk assessment in this high-risk population.

## Methods

### Study population

This study was a post-hoc analysis of the Action to Control Cardiovascular Risk in Diabetes (ACCORD) trial (NCT00000620), a multicenter randomized controlled trial (RCT) conducted at 77 sites in the United States and Canada. Recruitment took place in two phases: a vanguard phase from January to June 2001 and the main recruitment phase from February 2003 to October 2005. The trial enrolled 10,251 adults aged 40–79 years with type 2 diabetes (T2DM) of more than three months’ duration and a baseline glycated hemoglobin (HbA1c) of at least 7.5%. Participants had either established cardiovascular disease (aged 40–79 years) or, if aged 55–79 years, evidence of atherosclerosis, albuminuria, left ventricular hypertrophy (LVH), or at least two additional cardiovascular risk factors^27^.

All participants were randomized to intensive glucose-lowering therapy, targeting an HbA1c below 6.0%, or standard therapy, targeting 7.0–7.9%. In the factorial design, 5,518 participants were also assigned to the lipid trial, comparing simvastatin plus fenofibrate with simvastatin plus placebo; the remaining 4,733 participants entered the BP trial, which compared systolic blood pressure (SBP) targets of <120 mmHg and <140 mmHg^27^. The intensive glucose-lowering intervention was discontinued in February 2008, after a mean of 3.5 years, because all-cause mortality was higher in the intensive-treatment group (hazard ratio [HR], 1.22; 95% confidence interval [CI], 1.01–1.46)^28^. Participants assigned to intensive glucose lowering were transitioned to standard therapy and followed until the planned end of the trial. The lipid and BP trials continued until June 2009^29,30^.

After the RCT surviving participants were invited to join the ACCORD Follow-On Study (ACCORDION), an observational follow-up study. Of 9,533 survivors, 8,601 (90.2%) enrolled; follow-up data were collected from May 2011 through October 2014^31^. The protocol of study was approved by the institutional review board or ethics committee at each participating center and by a review panel at the National Heart, Lung, and Blood Institute^27^. All participants provided written informed consent. This analysis included participants who had a baseline ECG that met the ECG-Flow-HF model’s quality-control criteria, had no history of HF at baseline, and had available follow-up data on HF. Reporting follows the TRIPOD+AI statement^32^.

### Outcome Definition

The primary outcome was incident HF, defined as the first hospitalization for HF or death attributed to HF during follow-up. In ACCORD, HF events were prospectively ascertained at scheduled study visits, with telephone follow-up for participants who missed a visit, and were adjudicated by an independent committee using predefined criteria. Adjudicators were unaware of treatment assignments. HF hospitalization required documented clinical and radiologic evidence of HF and congestion. HF death required clinical, radiologic, or postmortem evidence of HF, without evidence of an acute ischemic event. Participants were followed until the first HF event, death, or the end of available follow-up; those without an HF event were censored at their last follow-up. Death from any cause before the occurrence of HF was treated as a competing event^27,29^. In ACCORDION, participants were assessed in person or contacted by telephone to ascertain the same outcomes, with each event supported by clinical documentation. Full central adjudication was not repeated; instead, a random 10% of ACCORDION outcomes underwent adjudication for quality control. In the United States, deaths were also verified through the National Death Index^31^.

### Exposure Variable (ECG-Flow-HF)

Baseline resting 12-lead ECGs were recorded by trained staff following a standardized procedure with a GE Marquette MAC 1200 device (500-Hz sampling frequency). Digital raw recordings were sent to the EPICARE core laboratory at Wake Forest School of Medicine for visual quality assessment and automated analysis using GE Marquette 12-SL software (version 2001)^33^.

ECG-Flow-HF is a survival-based deep-learning model that uses ECG waveforms to estimate the risk of incident HF across a 3- to 15-year prediction horizon^26^. It builds on ECGFlow, a foundational one-dimensional vision transformer pretrained through self-supervised masked-autoencoder learning on 800,035 unlabeled 12-lead ECGs from MIMIC-IV-ECG^34,35^. For ECG-Flow-HF, the pretrained model was adapted using 938,380 ECGs from the Harvard and Emory datasets to predict HF incidence^26^. Before analysis, a fixed preprocessing pipeline was applied to each ECG: waveforms were resampled to 500 Hz, eight independent leads (I, II, and V1–V6) were retained, and signals were converted to microvolts, band-pass filtered, and scaled. The model’s pooled ECG representation was used by a survival head to estimate risk across yearly intervals. The model weights were not retrained, fine-tuned or recalibrated on ACCORD data. Further details of the model’s development and external validation have been reported previously^26^ and are provided in the **Supplementary Materials**.

### Statistical analysis

All analyses were conducted on a secure online server using Python version 3.11. Baseline characteristics were compared between participants who did and did not develop HF. Continuous variables were compared using Welch’s *t* test or Mann–Whitney *U* test, as appropriate, and categorical variables using the *χ*^2^ test. All tests were two-sided, with *p* < 0.05 considered statistically significant.

The primary analysis was discrimination for HF within 5 years, measured by the time-dependent area under the receiver operating characteristic curve (AUC) of the ECG-Flow-HF 5-year output compared with WATCH-DM. Five years was chosen because it lies within the randomized phase, in which HF events were adjudicated; and because it is the horizon for which WATCH-DM was developed. Results at 3, 8 and 10 years, comparisons with PREVENT-HF and all other analyses were secondary, and subgroup analyses were exploratory. The 3-, 5-, and 10-year ECG-Flow-HF outputs were evaluated separately. Cumulative HF incidence across output quartiles was estimated using the Aalen–Johansen method, treating death without prior HF as a competing event. HF incidence was reported per 1,000 person-years. To examine the shape of the association between ECG-Flow-HF output and HF incidence, we fitted restricted cubic splines with four knots at the 5th, 35th, 65th, and 95th percentiles. These analyses were adjusted for age and sex, with the median output as the reference value.

Each ECG-Flow-HF output was analyzed in two separate ways: continuously, after standardization to a mean of 0 and standard deviation (SD) of 1, with associations reported per SD increase; and categorically, after division into quartiles, with the lowest quartile as the reference group. Because the association of the 5-year output with HF was not linear on the probability scale, HRs were also estimated per SD of the complementary log–log transform of the output, ln(*−*ln(1 *−* output)), on which the association was linear. The proportional-hazards assumption was assessed with Schoenfeld residuals, and HRs were also estimated within three periods of follow-up (0–3 years, 3–6 years and more than 6 years)

Associations with incident HF were estimated using cause-specific Cox proportional hazards models, in which deaths without HF were censored, and Fine–Gray sub distribution hazards models, in which such deaths were treated as competing events. The Fine–Gray models used inverse-probability-of-censoring-weighted counting-process data and robust standard errors. Four models were fitted: an unadjusted model (Model 1), a model adjusted for age and sex (Model 2), a model adjusted for the components of PREVENT-HF^12^ (Model 3) and a model adjusted for the components of WATCH-DM^11^ (Model 4). Two sensitivity models were adjusted for the PREVENT-HF 10-year risk on the log-odds scale (S1) or the WATCH-DM integer score (S2) instead of their components. Further information about PREVENT-HF and WATCH-DM is provided in **Supplementary Materials**. In sensitivity analyses, models were stratified by the factorial treatment arm and adjusted for baseline thiazolidinedione and insulin use.

Discrimination for HF at 3, 5, 8 and 10 years was assessed using the time-dependent AUC and the area under the precision–recall curve (AUPRC), using the ECG-Flow-HF output that corresponded to each horizon. Both measures were estimated with a cumulative/dynamic approach and inverse-probability-of-censoring weights; participants censored before the horizon received a weight of zero, participants who died without HF before the horizon were counted as non-cases, and AUPRC was estimated as the weighted average precision. Time-dependent AUC was also estimated for each year of follow-up, with 95% bootstrap confidence bands. Discrimination over the full follow-up was summarized with Harrell’s C-index, with deaths without HF treated as censored. Differences in AUC and AUPRC between models were assessed using 2,000 paired bootstrap resamples, with the combined models refitted in each resample, to obtain 95% CIs and two-sided P values. ECG-Flow-HF was compared with PREVENT-HF and WATCH-DM, and with combined models that added the ECG-Flow-HF output to the linear predictor of each score. To reduce optimism, the linear predictor of each combined Cox model was estimated using five-fold cross-fitting, and each combined model was compared with its own benchmark score and ECG-Flow-HF alone. All comparisons were performed in the same participants, restricted to those with complete PREVENT-HF and WATCH-DM inputs.

The incremental value of adding ECG-Flow-HF to each score was assessed with the continuous (category-free) net reclassification improvement (NRI), the categorical NRI and the integrated discrimination improvement (IDI). These used absolute 5- and 10-year risks from cross-fitted Fine–Gray models and the same inverse-probability-of-censoring-weighted case and control definitions as the time-dependent AUC. Risk categories were <2.5%, 2.5% to <5%, 5% to <10% and *≥*10% at 5 years, and <5%, 5% to <10%, 10% to <20% and *≥*20% at 10 years. These categories were chosen before the analysis; no treatment thresholds are established for HF prevention. CIs came from 500 bootstrap resamples in which the models were refitted.

Calibration was assessed at 5 and 10 years with the ratio of observed to expected events (O/E), using the Aalen–Johansen estimate of observed risk; the calibration slope; and plots of observed against predicted risk by tenths of predicted risk. Three versions of the ECG-Flow-HF risk were examined: the raw model output; the output converted to absolute risk with a recalibration formula that had been estimated in the Multi-Ethnic Study of Atherosclerosis (MESA) and was applied here without refitting:

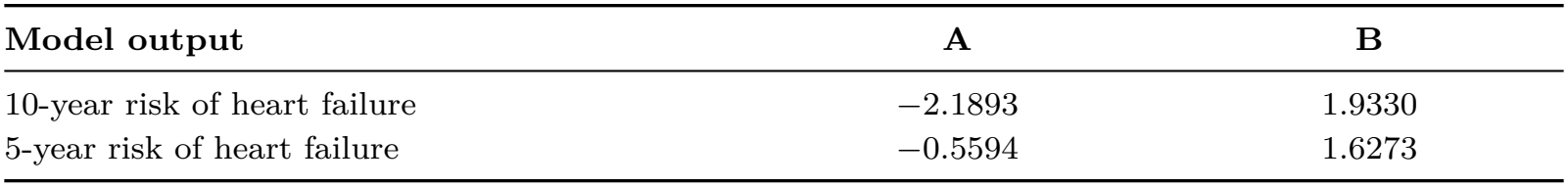

; and the output recalibrated within ACCORD by five-fold cross-fitting. The independently (MESA) calibrated risk was the primary measure of absolute risk. Calibration was also examined within subgroups.

Clinical utility was assessed with decision curve analysis. Net benefit was calculated across threshold probabilities of 1–30% for 5-year HF and 1–40% for 10-year HF, using the Aalen–Johansen cumulative incidence of HF among participants above each threshold, with death without HF as a competing event. Treat-all and treat-none strategies served as references. Because no treatment threshold is established for HF prevention, results are shown across the full range of thresholds, and sensitivity, specificity and predictive values are reported at 5-year risks of 5% and 10%.

Subgroup analyses estimated age- and sex-adjusted HRs per SD and time-dependent AUCs by age (<65 or *≥*65 years), sex, race, glycemia trial group, BP or lipid trial group, CKD (estimated glomerular filtration rate [eGFR] <60 mL/min/1.73 m^2^ or urine albumin-to-creatinine ratio *≥*30 mg/g), obesity (body mass index [BMI] *≥*30 kg/m^2^) and AF or atrial flutter on the baseline ECG (Minnesota code 8.3). Effect modification was assessed using likelihood-ratio tests of the interaction between ECG-Flow-HF output and the subgroup variable. Subgroup AUC CIs were calculated using 500 bootstrap resamples. Interaction P values were adjusted for multiple testing with the Holm method.

Several sensitivity analyses were performed: restricting events to the randomized phase; conducting landmark analyses beginning 1 and 2 years after randomization; applying inverse-probability-of-censoring weights based on baseline covariates; restricting the analysis to participants with complete follow-up; and comparing PREVENT-HF with ECG-Flow-HF in PREVENT-HF’s intended population (participants aged 30–79 years without baseline cardiovascular disease).

The standardized logit of the phenotype output of ECG-Flow-HF was regressed on characteristics with an expected direction, adjusted for age and sex, using linear regression with heteroscedasticity-robust (HC1) standard errors, in all participants and in those who developed HF. Characteristics expected to be associated with an output more typical of HF with reduced ejection fraction (HFrEF) were male sex, prior MI, prior coronary revascularization, history of cardiovascular disease, Q waves, QRS duration, complete left bundle branch block (LBBB), heart rate and current smoking; those expected to be associated with a more HFpEF-like output were female sex, older age, higher BMI or obesity, higher SBP and AF.

Finally, ECG-Flow-HF was compared with baseline ECG measurements and Minnesota-coded findings from the central ECG reading. The measurements included QRS duration, Cornell voltage, corrected QT interval (QTc), heart rate, and PR interval; coded findings included LVH, AF or flutter, Q waves, and complete LBBB. Each measure was evaluated individually and then jointly in a multivariable Cox model using five-fold cross-fitting. These comparisons were restricted to participants with all required ECG measurements available.

## Results

Of the 10,251 participants enrolled in the ACCORD trial, 1,368 had no ECG assigned to the baseline visit, 15 had a baseline ECG that did not meet the ECG-Flow-HF quality-control criteria, and 1 had no record of baseline HF history. After excluding a further 409 participants with HF at baseline, the analytic cohort comprised 8,458 participants (mean age 62.7 [SD 6.6] years; 38.6% women; 18.4% Black) (**Figure 1**). Over a median follow-up of 9.1 (interquartile range 6.0–10.4) years (68,637 person-years), 521 (6.2%) participants developed incident HF (7.6 per 1,000 person-years). Participants without a baseline ECG resembled included participants in age, sex, cardiovascular history and later HF incidence (5-year cumulative incidence 3.0% vs 3.4%), whereas those excluded for HF at baseline were older and more often had cardiovascular disease (**Tables S1 and S2**).

**Figure 1.**
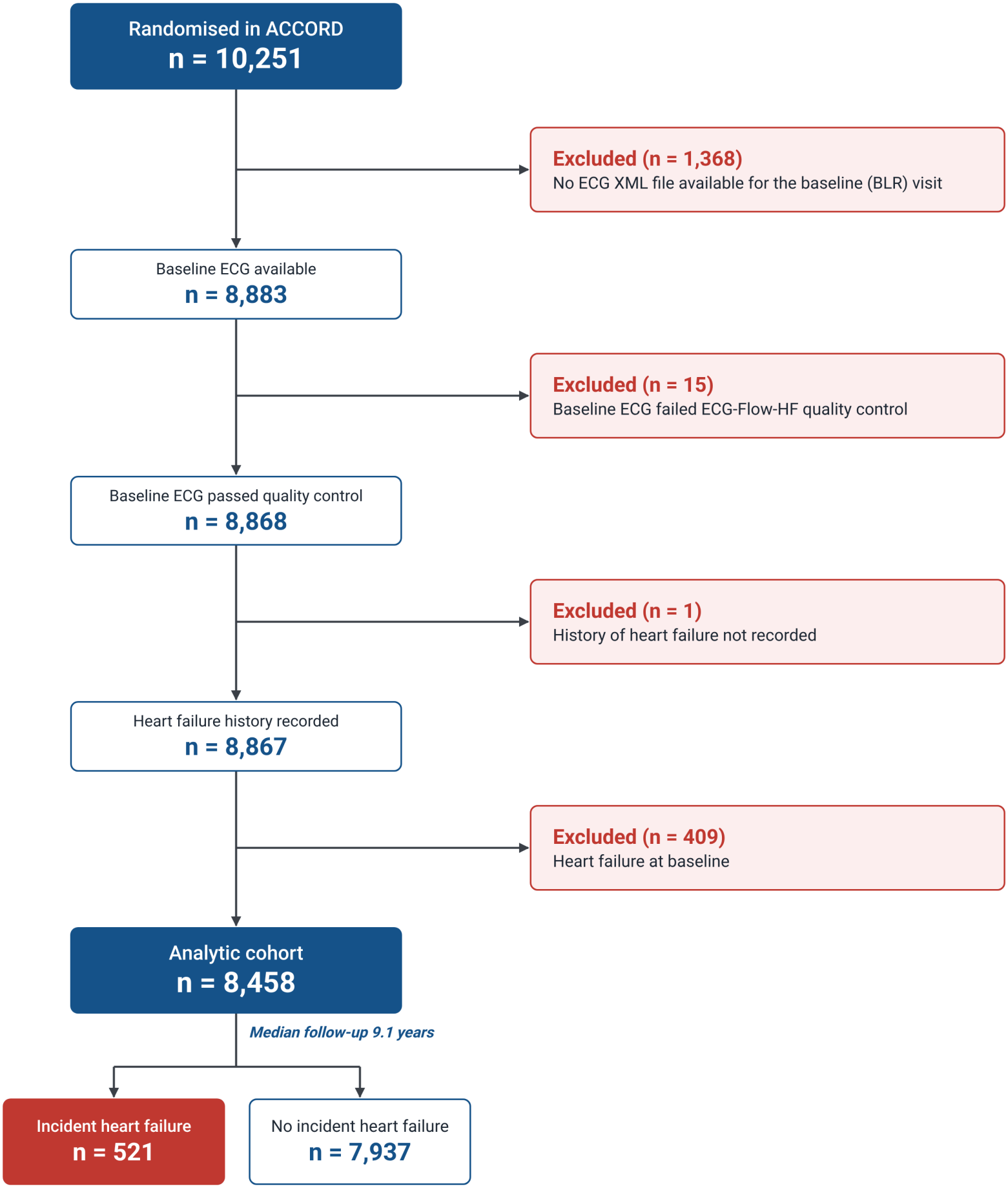
Study Flow Chart Of 10,251 participants randomized in ACCORD, 1,368 had no ECG assigned to the baseline visit, 15 had a baseline ECG that failed ECG-Flow-HF quality control, 1 had no record of HF history, and 409 had HF at baseline. The analytic cohort comprised 8,458 participants, of whom 521 developed incident HF over a median follow-up of 9.1 years. ACCORD, Action to Control Cardiovascular Risk in Diabetes; ECG, electrocardiogram; HF, heart failure.

Compared with those who remained free of HF, participants who developed HF were older (65.0 vs 62.5 years), were less often women (31.7% vs 39.1%) and more often had a history of cardiovascular disease (56.4% vs 31.8%), with a longer diabetes duration (12.8 vs 10.5 years), lower eGFR (80.9 vs 86.8 mL/min/1.73 m^2^) and higher urine albumin-to-creatinine ratio (median 38.0 vs 13.0 mg/g). On the baseline ECG, they had a longer QRS duration (100.4 vs 94.4 ms) and QTc (427.0 vs 420.3 ms) and more frequent Q waves (32.2% vs 18.3%). Allocation to glycaemia, BP and lipid trial arms did not differ between groups (**Table 1**).

**Table 1.**
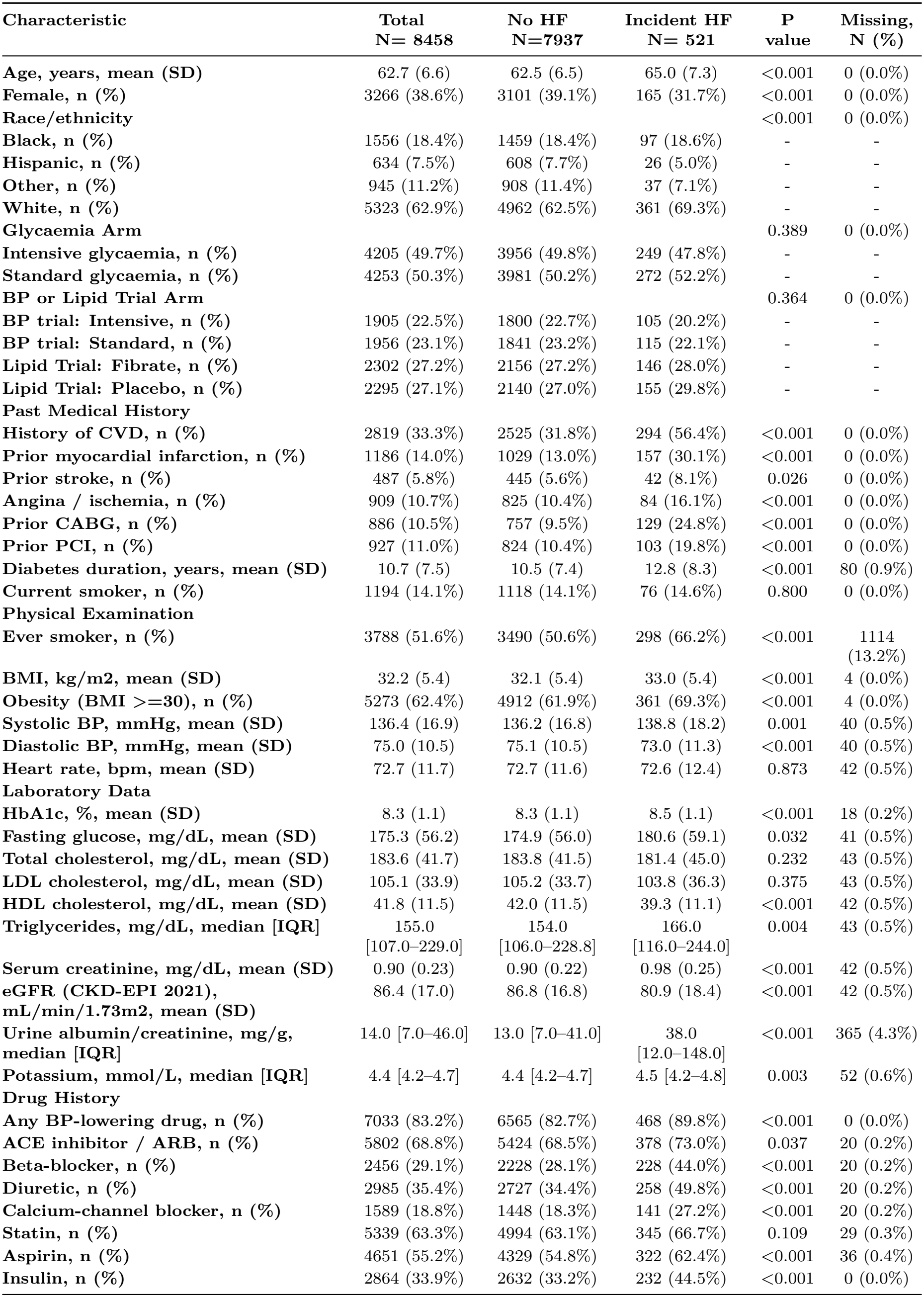
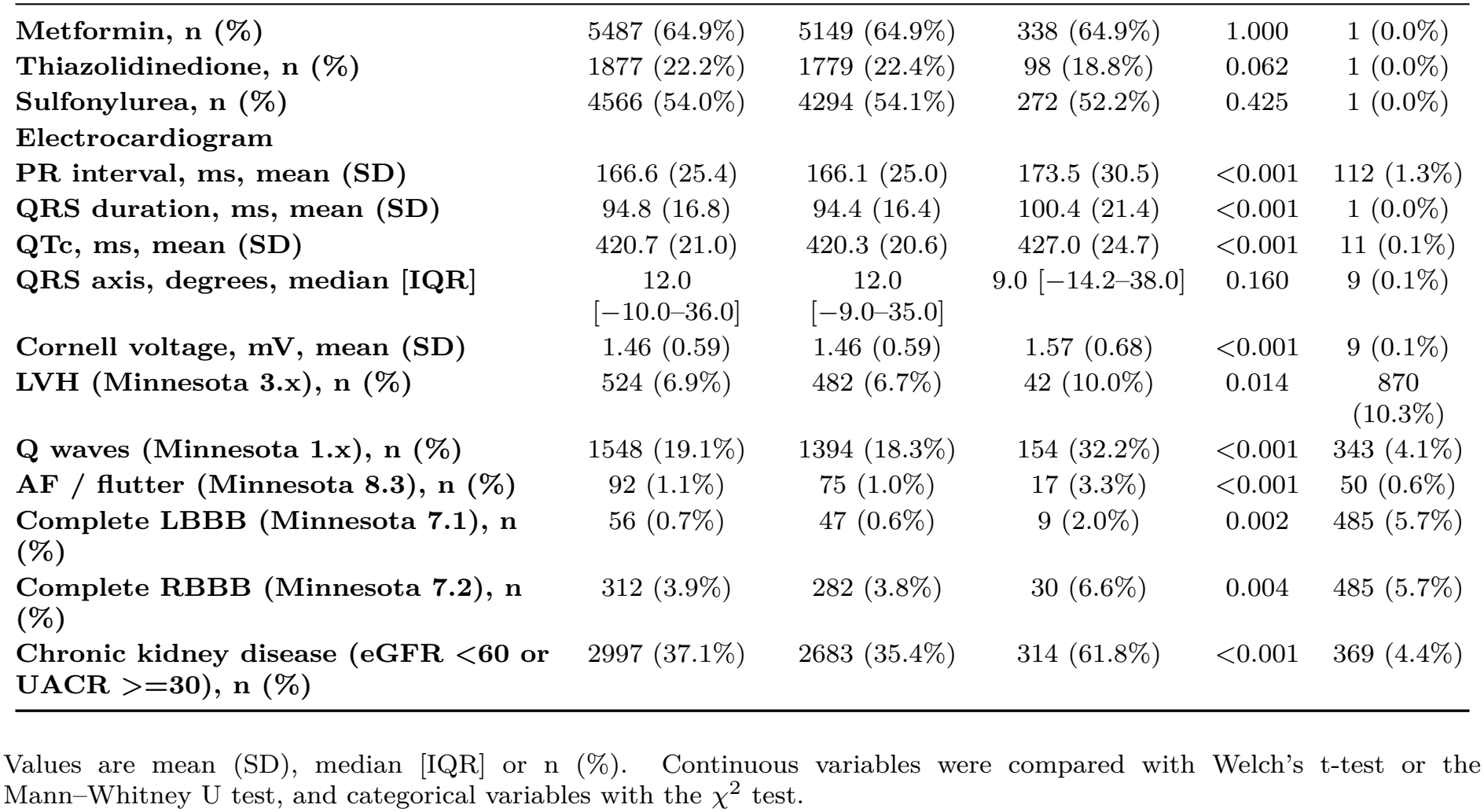
Baseline Characteristics of the Study Population.

| **Characteristic** | **Total<br>N= 8458** | **No HF<br>N=7937** | **Incident HF<br>N= 521** | **P value** | **Missing, N (%)** |
|---|---|---|---|---|---|
| **Age, years, mean (SD)** | 62.7 (6.6) | 62.5 (6.5) | 65.0 (7.3) | <0.001 | 0 (0.0%) |
| **Female, n (%)** | 3266 (38.6%) | 3101 (39.1%) | 165 (31.7%) | <0.001 | 0 (0.0%) |
| **Race/ethnicity** |  |  |  | <0.001 | 0 (0.0%) |
| **Black, n (%)** | 1556 (18.4%) | 1459 (18.4%) | 97 (18.6%) | - | - |
| **Hispanic, n (%)** | 634 (7.5%) | 608 (7.7%) | 26 (5.0%) | - | - |
| **Other, n (%)** | 945 (11.2%) | 908 (11.4%) | 37 (7.1%) | - | - |
| **White, n (%)** | 5323 (62.9%) | 4962 (62.5%) | 361 (69.3%) | - | - |
| **Glycaemia Arm** |  |  |  | 0.389 | 0 (0.0%) |
| **Intensive glycaemia, n (%)** | 4205 (49.7%) | 3956 (49.8%) | 249 (47.8%) | - | - |
| **Standard glycaemia, n (%)** | 4253 (50.3%) | 3981 (50.2%) | 272 (52.2%) | - | - |
| **BP or Lipid Trial Arm** |  |  |  | 0.364 | 0 (0.0%) |
| **BP trial: Intensive, n (%)** | 1905 (22.5%) | 1800 (22.7%) | 105 (20.2%) | - | - |
| **BP trial: Standard, n (%)** | 1956 (23.1%) | 1841 (23.2%) | 115 (22.1%) | - | - |
| **Lipid Trial: Fibrate, n (%)** | 2302 (27.2%) | 2156 (27.2%) | 146 (28.0%) | - | - |
| **Lipid Trial: Placebo, n (%)** | 2295 (27.1%) | 2140 (27.0%) | 155 (29.8%) | - | - |
| **Past Medical History** |  |  |  |  |  |
| **History of CVD, n (%)** | 2819 (33.3%) | 2525 (31.8%) | 294 (56.4%) | <0.001 | 0 (0.0%) |
| **Prior myocardial infarction, n (%)** | 1186 (14.0%) | 1029 (13.0%) | 157 (30.1%) | <0.001 | 0 (0.0%) |
| **Prior stroke, n (%)** | 487 (5.8%) | 445 (5.6%) | 42 (8.1%) | 0.026 | 0 (0.0%) |
| **Angina / ischemia, n (%)** | 909 (10.7%) | 825 (10.4%) | 84 (16.1%) | <0.001 | 0 (0.0%) |
| **Prior CABG, n (%)** | 886 (10.5%) | 757 (9.5%) | 129 (24.8%) | <0.001 | 0 (0.0%) |
| **Prior PCI, n (%)** | 927 (11.0%) | 824 (10.4%) | 103 (19.8%) | <0.001 | 0 (0.0%) |
| **Diabetes duration, years, mean (SD)** | 10.7 (7.5) | 10.5 (7.4) | 12.8 (8.3) | <0.001 | 80 (0.9%) |
| **Current smoker, n (%)** | 1194 (14.1%) | 1118 (14.1%) | 76 (14.6%) | 0.800 | 0 (0.0%) |
| **Physical Examination** |  |  |  |  |  |
| **Ever smoker, n (%)** | 3788 (51.6%) | 3490 (50.6%) | 298 (66.2%) | <0.001 | 1114 (13.2%) |
| **BMI, kg/m2, mean (SD)** | 32.2 (5.4) | 32.1 (5.4) | 33.0 (5.4) | <0.001 | 4 (0.0%) |
| **Obesity (BMI >=30), n (%)** | 5273 (62.4%) | 4912 (61.9%) | 361 (69.3%) | <0.001 | 4 (0.0%) |
| **Systolic BP, mmHg, mean (SD)** | 136.4 (16.9) | 136.2 (16.8) | 138.8 (18.2) | 0.001 | 40 (0.5%) |
| **Diastolic BP, mmHg, mean (SD)** | 75.0 (10.5) | 75.1 (10.5) | 73.0 (11.3) | <0.001 | 40 (0.5%) |
| **Heart rate, bpm, mean (SD)** | 72.7 (11.7) | 72.7 (11.6) | 72.6 (12.4) | 0.873 | 42 (0.5%) |
| **Laboratory Data** |  |  |  |  |  |
| **HbA1c, %, mean (SD)** | 8.3 (1.1) | 8.3 (1.1) | 8.5 (1.1) | <0.001 | 18 (0.2%) |
| **Fasting glucose, mg/dL, mean (SD)** | 175.3 (56.2) | 174.9 (56.0) | 180.6 (59.1) | 0.032 | 41 (0.5%) |
| **Total cholesterol, mg/dL, mean (SD)** | 183.6 (41.7) | 183.8 (41.5) | 181.4 (45.0) | 0.232 | 43 (0.5%) |
| **LDL cholesterol, mg/dL, mean (SD)** | 105.1 (33.9) | 105.2 (33.7) | 103.8 (36.3) | 0.375 | 43 (0.5%) |
| **HDL cholesterol, mg/dL, mean (SD)** | 41.8 (11.5) | 42.0 (11.5) | 39.3 (11.1) | <0.001 | 42 (0.5%) |
| **Triglycerides, mg/dL, median [IQR]** | 155.0 [107.0–229.0] | 154.0 [106.0–228.8] | 166.0 [116.0–244.0] | 0.004 | 43 (0.5%) |
| **Serum creatinine, mg/dL, mean (SD)** | 0.90 (0.23) | 0.90 (0.22) | 0.98 (0.25) | <0.001 | 42 (0.5%) |
| **eGFR (CKD-EPI 2021), mL/min/1.73m2, mean (SD)** | 86.4 (17.0) | 86.8 (16.8) | 80.9 (18.4) | <0.001 | 42 (0.5%) |
| **Urine albumin/creatinine, mg/g, median [IQR]** | 14.0 [7.0–46.0] | 13.0 [7.0–41.0] | 38.0 [12.0–148.0] | <0.001 | 365 (4.3%) |
| **Potassium, mmol/L, median [IQR]** | 4.4 [4.2–4.7] | 4.4 [4.2–4.7] | 4.5 [4.2–4.8] | 0.003 | 52 (0.6%) |
| **Drug History** |  |  |  |  |  |
| **Any BP-lowering drug, n (%)** | 7033 (83.2%) | 6565 (82.7%) | 468 (89.8%) | <0.001 | 0 (0.0%) |
| **ACE inhibitor / ARB, n (%)** | 5802 (68.8%) | 5424 (68.5%) | 378 (73.0%) | 0.037 | 20 (0.2%) |
| **Beta-blocker, n (%)** | 2456 (29.1%) | 2228 (28.1%) | 228 (44.0%) | <0.001 | 20 (0.2%) |
| **Diuretic, n (%)** | 2985 (35.4%) | 2727 (34.4%) | 258 (49.8%) | <0.001 | 20 (0.2%) |
| **Calcium-channel blocker, n (%)** | 1589 (18.8%) | 1448 (18.3%) | 141 (27.2%) | <0.001 | 20 (0.2%) |
| **Statin, n (%)** | 5339 (63.3%) | 4994 (63.1%) | 345 (66.7%) | 0.109 | 29 (0.3%) |
| **Aspirin, n (%)** | 4651 (55.2%) | 4329 (54.8%) | 322 (62.4%) | <0.001 | 36 (0.4%) |
| **Insulin, n (%)** | 2864 (33.9%) | 2632 (33.2%) | 232 (44.5%) | <0.001 | 0 (0.0%) |
| **Metformin, n (%)** | 5487 (64.9%) | 5149 (64.9%) | 338 (64.9%) | 1.000 | 1 (0.0%) |
| **Thiazolidinedione, n (%)** | 1877 (22.2%) | 1779 (22.4%) | 98 (18.8%) | 0.062 | 1 (0.0%) |
| **Sulfonylurea, n (%)** | 4566 (54.0%) | 4294 (54.1%) | 272 (52.2%) | 0.425 | 1 (0.0%) |
| **Electrocardiogram** |  |  |  |  |  |
| **PR interval, ms, mean (SD)** | 166.6 (25.4) | 166.1 (25.0) | 173.5 (30.5) | <0.001 | 112 (1.3%) |
| **QRS duration, ms, mean (SD)** | 94.8 (16.8) | 94.4 (16.4) | 100.4 (21.4) | <0.001 | 1 (0.0%) |
| **QTc, ms, mean (SD)** | 420.7 (21.0) | 420.3 (20.6) | 427.0 (24.7) | <0.001 | 11 (0.1%) |
| **QRS axis, degrees, median [IQR]** | 12.0 [−10.0–36.0] | 12.0 [−9.0–35.0] | 9.0 [−14.2–38.0] | 0.160 | 9 (0.1%) |
| **Cornell voltage, mV, mean (SD)** | 1.46 (0.59) | 1.46 (0.59) | 1.57 (0.68) | <0.001 | 9 (0.1%) |
| **LVH (Minnesota 3.x), n (%)** | 524 (6.9%) | 482 (6.7%) | 42 (10.0%) | 0.014 | 870 (10.3%) |
| **Q waves (Minnesota 1.x), n (%)** | 1548 (19.1%) | 1394 (18.3%) | 154 (32.2%) | <0.001 | 343 (4.1%) |
| **AF / flutter (Minnesota 8.3), n (%)** | 92 (1.1%) | 75 (1.0%) | 17 (3.3%) | <0.001 | 50 (0.6%) |
| **Complete LBBB (Minnesota 7.1), n (%)** | 56 (0.7%) | 47 (0.6%) | 9 (2.0%) | 0.002 | 485 (5.7%) |
| **Complete RBBB (Minnesota 7.2), n (%)** | 312 (3.9%) | 282 (3.8%) | 30 (6.6%) | 0.004 | 485 (5.7%) |
| **Chronic kidney disease (eGFR <60 or UACR >=30), n (%)** | 2997 (37.1%) | 2683 (35.4%) | 314 (61.8%) | <0.001 | 369 (4.4%) |

Values are mean (SD), median [IQR] or n (%). Continuous variables were compared with Welch's t-test or the Mann–Whitney U test, and categorical variables with the χ<sup>2</sup> test.

The cumulative incidence of HF increased progressively across quartiles of the ECG-Flow-HF output (**Figure 2**). For the 5-year output, incidence rates were 1.25, 2.76, 7.27 and 21.15 per 1,000 person-years from the lowest to the highest quartile, and the HR for the highest versus the lowest quartile was 11.40 (95% CI 7.31–17.78) after adjustment for WATCH-DM components (**Table S3**). In restricted cubic spline analysis adjusted for age and sex, the risk of HF rose steadily with the output, with no threshold. For the 5-year output the association was non-linear on the probability scale (P for non-linearity <0.001) and linear after complementary log–log transformation (P=0.72); for the 10-year output it was linear on both scales (P=0.90 and P=0.75) (**Figures S1 and S2, Table S4**).

**Figure 2.**
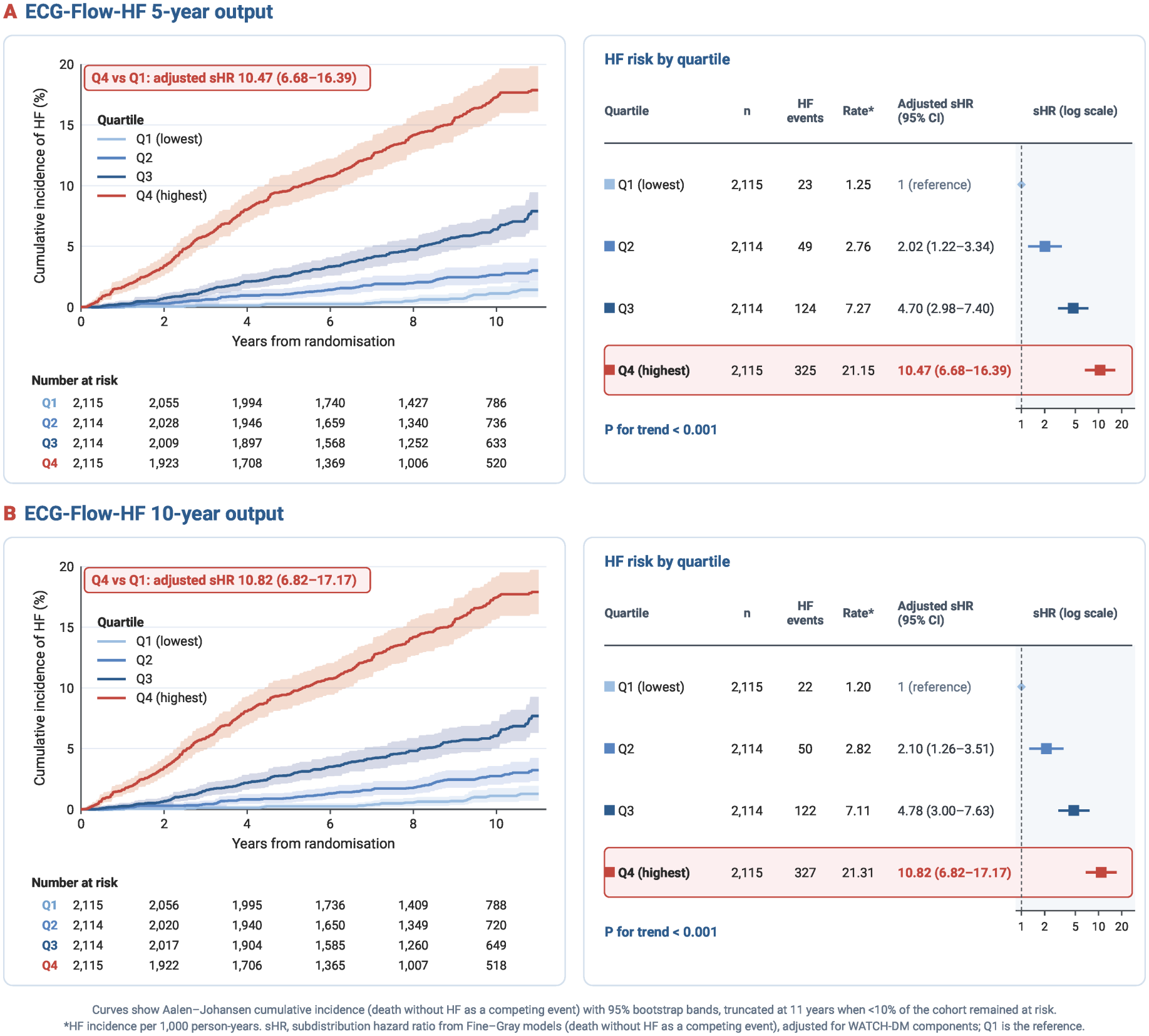
Cumulative Incidence by ECG-Flow-HF Quartiles Cumulative incidence of HF by quartile of the ECG-Flow-HF 5-year output (A) and 10-year output (B), estimated with the Aalen–Johansen method with death without HF as a competing event. Shaded bands are 95% bootstrap confidence intervals (2,000 resamples). Curves stop at 11 years, when fewer than 10% of the cohort remained at risk; the number at risk is shown below each panel. Incidence rates and HRs by quartile are given in Table S3. CI, confidence interval; HF, heart failure; HR, hazard ratio; Q, quartile.

Each 1-SD increase in the ECG-Flow-HF 5-year output was associated with a higher risk of incident HF in the unadjusted model (HR 2.31, 95% CI 2.17–2.46). The association remained after adjustment for age and sex (HR 2.24, 95% CI 2.10–2.39) and for the WATCH-DM components (HR 2.06, 95% CI 1.92–2.22). With death without HF as a competing event, the Fine–Gray subdistribution HR was slightly lower (Model 4: 1.98, 95% CI 1.84–2.13). Results for the 3- to 10-year outputs are shown in **Table 2**, and the quartile-based analysis in **Table S3**. The proportional-hazards assumption was not met (Schoenfeld test P<0.001). After adjustment for WATCH-DM components, the HR per SD of the 5-year output was 2.29 (95% CI 2.04–2.56) in years 0–3, 1.93 (1.70–2.19) in years 3–6 and 1.97 (1.76–2.21) thereafter, so the overall HR is an average over follow-up (**Table S5**). Stratification by treatment arm and adjustment for baseline thiazolidinedione and insulin use did not change the association (HR 2.08, 95% CI 1.93–2.24; **Table S6**). In subgroups, the HR per SD ranged from 1.95 to 2.47, except in the 92 participants with AF or flutter, in whom it was imprecise (1.47, 95% CI 0.90–2.41; 17 events) (**Table S7**). The association was weaker in participants with CKD than in those without (HR 1.95, 95% CI 1.78–2.13, vs 2.47, 95% CI 2.22–2.74; P for interaction <0.001) and in participants aged 65 years or older than in younger participants (2.00, 95% CI 1.82–2.20, vs 2.46, 95% CI 2.26–2.68; P for interaction 0.001); both remained significant after Holm correction (adjusted P<0.01). There was no evidence of effect modification by sex, race, obesity or treatment arm (P for interaction 0.11–0.99).

**Table 2.** Association of ECG-Flow-HF with Incident Heart Failure.

| **Model** | ***n*** | **HF events** | **ECG-Flow-HF 3-year output** |  | **ECG-Flow-HF 5-year output** |  | **ECG-Flow-HF 10-year output** |  |
|  |  |  | **Cause-specific HR (95% CI)** | **Fine-Gray HR (95% CI)** | **Cause-specific HR (95% CI)** | **Fine-Gray HR (95% CI)** | **Cause-specific HR (95% CI)** | **Fine-Gray HR (95% CI)** |
|---|---|---|---|---|---|---|---|---|
| **Main models** |  |  |  |  |  |  |  |  |
| Model 1: unadjusted | 8,458 | 521 | 2.11 (2.00–2.23) | 2.01 (1.90–2.13) | 2.31 (2.17–2.46) | 2.20 (2.07–2.34) | 3.25 (2.92–3.61) | 3.05 (2.75–3.39) |
| Model 2: age and sex | 8,458 | 521 | 2.06 (1.95–2.18) | 1.97 (1.85–2.09) | 2.24 (2.10–2.39) | 2.14 (2.01–2.28) | 3.10 (2.78–3.45) | 2.93 (2.63–3.27) |
| Model 3: PREVENT-HF components | 8,373 | 516 | 2.01 (1.90–2.13) | 1.92 (1.80–2.04) | 2.18 (2.04–2.33) | 2.08 (1.95–2.23) | 3.00 (2.69–3.35) | 2.85 (2.54–3.19) |
| Model 4: WATCH-DM components | 8,371 | 516 | 1.91 (1.79–2.04) | 1.83 (1.71–1.96) | 2.06 (1.92–2.22) | 1.98 (1.84–2.13) | 2.75 (2.44–3.09) | 2.61 (2.32–2.95) |
| **Sensitivity analyses** |  |  |  |  |  |  |  |  |
| S1: PREVENT-HF score | 8,373 | 516 | 1.99 (1.88–2.11) | 1.91 (1.79–2.03) | 2.17 (2.03–2.32) | 2.08 (1.95–2.23) | 2.99 (2.68–3.34) | 2.84 (2.53–3.18) |
| S2: WATCH-DM score | 8,371 | 516 | 1.89 (1.78–2.02) | 1.81 (1.69–1.93) | 2.05 (1.91–2.20) | 1.96 (1.82–2.11) | 2.75 (2.46–3.09) | 2.61 (2.33–2.94) |

Hazard ratios are per 1-SD increase in each ECG-Flow-HF output. Cause-specific hazard ratios were estimated with Cox proportional hazards models in which deaths without HF were censored; Fine-Gray hazard ratios were estimated with Fine–Gray models in which deaths without HF were treated as competing events. All P values were <0.001.
PREVENT-HF components: age, sex, systolic blood pressure, body mass index, eGFR (race-free 2021 CKD-EPI equation), current smoking and use of blood-pressure-lowering medication. WATCH-DM components: age, body mass index, systolic and diastolic blood pressure, fasting plasma glucose, serum creatinine, HDL cholesterol, QRS duration, prior myocardial infarction and prior coronary artery bypass grafting. Sensitivity models were adjusted for the PREVENT-HF 10-year risk estimate (log-odds; S1) or the WATCH-DM integer score (S2) instead of their individual components.
Abbreviations: ACCORD, Action to Control Cardiovascular Risk in Diabetes; CI, confidence interval; CKD-EPI, Chronic Kidney Disease Epidemiology Collaboration; eGFR, estimated glomerular filtration rate; HDL, high-density lipoprotein; HF, heart failure; HR, hazard ratio; SD, standard deviation.

Discrimination was assessed in the 8,371 participants with complete PREVENT-HF and WATCH-DM inputs (**Table S8, Figure 3**). In the primary analysis of HF within 5 years (275 events), the ECG-Flow-HF 5-year output had an AUC of 0.818 (95% CI 0.795–0.841), compared with 0.721 (95% CI 0.691–0.749) for WATCH-DM (P<0.001) and 0.655 (95% CI 0.622–0.688) for PREVENT-HF (P<0.001). Its AUPRC was 0.146 (95% CI 0.119–0.182), compared with 0.082 (95% CI 0.067–0.104) for WATCH-DM (P<0.001), against a weighted cumulative incidence of 3.4%. ECG-Flow-HF also discriminated better than WATCH-DM at 3 years (AUC 0.825 vs 0.700; 168 cases), 8 years (0.799 vs 0.716; 406 cases) and 10 years (0.787 vs 0.696; 481 cases)(**Tables S8 and S9**). Over the whole follow-up, Harrell’s C-index was 0.794 (95% CI 0.775–0.811) for ECG-Flow-HF, 0.710 (95% CI 0.687–0.733) for WATCH-DM and 0.659 (95% CI 0.635–0.684) for PREVENT-HF. In the yearly analysis, the AUC of ECG-Flow-HF remained between 0.76 and 0.84 from year 1 to year 11, whereas that of WATCH-DM ranged from 0.68 to 0.72 (**Figure S3**). Adding WATCH-DM to ECG-Flow-HF gave a 5-year AUC of 0.832 (95% CI 0.810–0.853); in a paired comparison the gain over ECG-Flow-HF alone was small but statistically significant (ΔAUC 0.011[0.003-0.020]; P=0.002), with no gain in AUPRC (P=0.92). Adding PREVENT-HF gave no significant gain (P=0.29) (**Table S9**).

**Figure 3.**
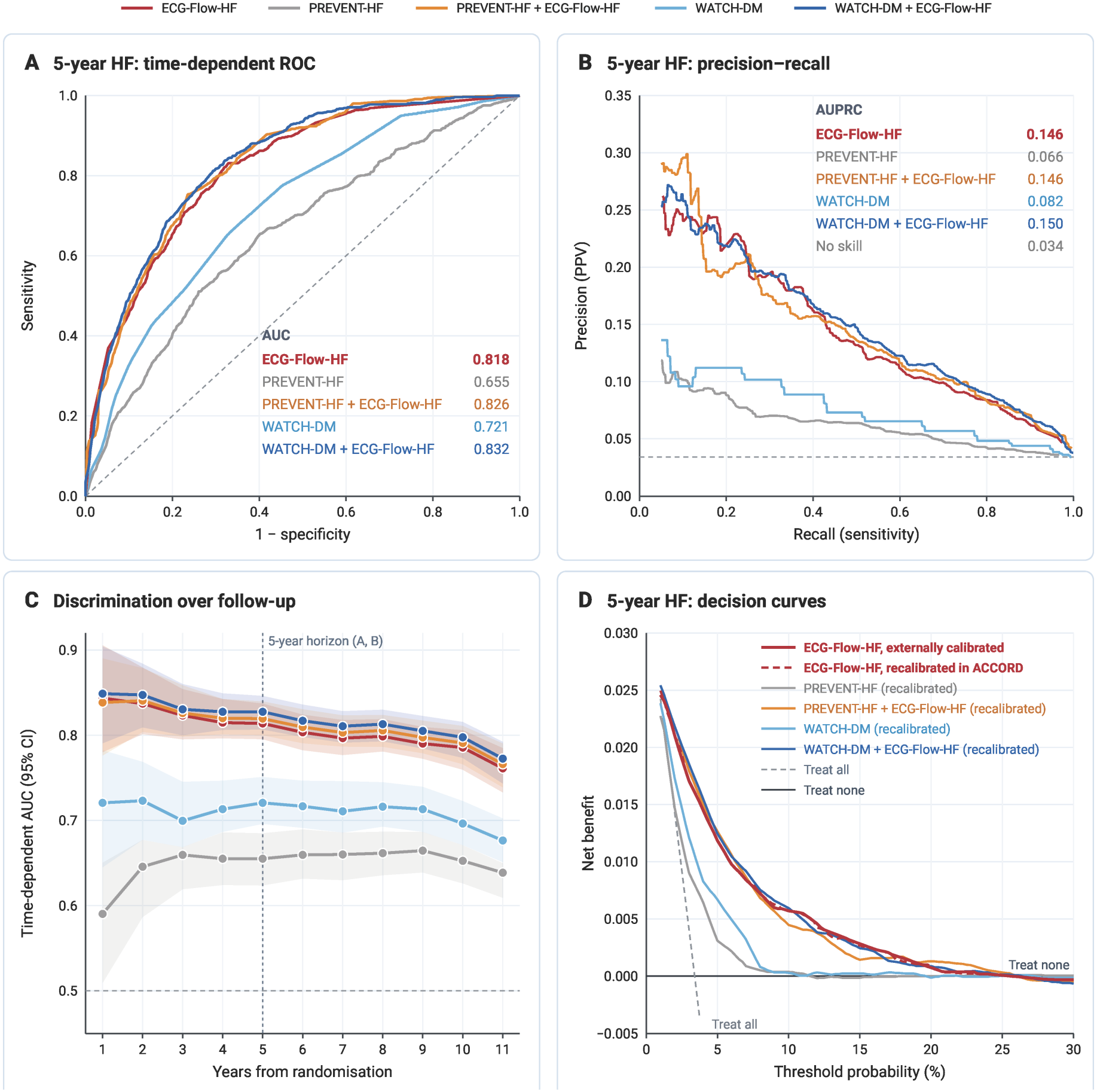
Discrimination and Clinical Utility of ECG-Flow-HF for Incident Heart Failure (A) Time-dependent receiver operating characteristic (ROC) curves and (B) precision–recall curves for HF within 5 years. The panels show the ECG-Flow-HF 5-year output, WATCH-DM, PREVENT-HF and the combined models that added the ECG-Flow-HF output to each score. The dashed line in (A) marks chance discrimination. The dashed line in (B) marks the no-skill AUPRC, which equals the weighted 5-year cumulative incidence (3.4%). (C) Time-dependent AUC for each year of follow-up from randomization, with 95% bootstrap confidence bands. The vertical dotted line marks the 5-year horizon used in panels A, B and D. (D) Decision curves for HF within 5 years. ECG-Flow-HF risks are shown after external calibration with the MESA formula, applied without refitting (solid line), and after recalibration within ACCORD (dashed line). Benchmark scores and combined models were recalibrated within ACCORD. Treat all and treat none are the reference strategies. The analyses include the 8,371 participants with complete PREVENT-HF and WATCH-DM inputs (275 HF events by 5 years). Time-dependent AUC and AUPRC were estimated with a cumulative/dynamic approach and inverse-probability-of-censoring weights, and deaths without HF were counted as non-cases. Combined models were fitted as Cox models with five-fold cross-fitting. AUC, area under the receiver operating characteristic curve; AUPRC, area under the precision–recall curve; CI, confidence interval; ECG, electrocardiogram; HF, heart failure; MESA, Multi-Ethnic Study of Atherosclerosis; PPV, positive predictive value; ROC, receiver operating characteristic.

At 5 years, the AUC of ECG-Flow-HF was higher than that of WATCH-DM in every subgroup (**Table S10**). ECG-Flow-HF’s AUC was lower in participants with CKD than in those without (0.764, 95% CI 0.724–0.800, vs 0.845, 95% CI 0.805–0.878) and in participants aged 65 years or older than in younger participants (0.785, 95% CI 0.743–0.818, vs 0.833, 95% CI 0.804–0.862). However, it was comparable in women and men (0.806 vs 0.822), in Black and White participants (0.815 vs 0.801), across the glycaemia arms (0.795 intensive vs 0.844 standard) and in participants with and without obesity (0.806 vs 0.838). Among the 90 participants with AF or flutter on the baseline ECG there were only nine HF events by 5 years, so discrimination could not be assessed reliably.

Results were similar in sensitivity analyses (**Table S11**). When only events in the randomized phase were counted (308 events), the 5-year AUC was 0.816 (95% CI 0.791–0.841) for ECG-Flow-HF and 0.715 (95% CI 0.685–0.745) for WATCH-DM, and the HR per SD of the 5-year output adjusted for WATCH-DM components was 2.11 (95% CI 1.92–2.32). In landmark analyses starting 1 and 2 years after baseline, the AUC for HF by 5 years was 0.811 and 0.803 for ECG-Flow-HF and 0.721 and 0.719 for WATCH-DM. Covariate-dependent censoring weights and restriction to participants with complete follow-up gave the same AUC (0.819). In participants within the intended population of PREVENT-HF (n = 5,573), the 5-year AUC was 0.832 (95% CI 0.795–0.864) for ECG-Flow-HF and 0.691 (95% CI 0.642–0.732) for PREVENT-HF (**Table S12**).

The raw ECG-Flow-HF output overestimated absolute risk (O/E 0.22 at 5 years and 0.13 at 10 years). With the independent MESA formula, applied without refitting, the mean predicted 5-year risk was 4.0% against an observed risk of 3.4% (O/E 0.86, 95% CI 0.76–0.94; calibration slope 1.22, 95% CI 1.09–1.35); at 10 years it was 8.7% against 6.8% (O/E 0.79, 95% CI 0.73–0.86; slope 1.09, 95% CI 0.99–1.19) (**Figure S4, Table S13**). Calibration differed between subgroups: at 5 years, O/E was 1.25 (95% CI 1.08–1.41) in participants with CKD and 0.51 (95% CI 0.40–0.61) in those without, 0.97 in participants aged 65 years or older and 0.78 in younger participants, and 0.93 in men and 0.72 in women (**Table S14**).

Adding ECG-Flow-HF to WATCH-DM improved reclassification of 5-year HF risk (categorical NRI 0.424, 95% CI 0.331–0.557; events 0.312, non-events 0.112; IDI 0.039, 95% CI 0.026–0.054), with similar results at 10 years (categorical NRI 0.404, 95% CI 0.325–0.494) (**Tables S15 and S16**).

In decision curve analysis with independently calibrated risks, ECG-Flow-HF had a higher net benefit than treating all or no participants and than WATCH-DM at 5-year risk thresholds of 5%, 10% and 15% (**Figure S5, Table S17**). At a 5% threshold, which classified 26.4% of participants as high risk, it identified 8.7 (95% CI 6.3–11.1) more true positives per 1,000 participants than the published WATCH-DM risks. At a 5-year risk of 5% or more, sensitivity was 71.9%, specificity 75.4%, positive predictive value 9.3% and negative predictive value 98.7% (**Table S18**).

Regarding the ECG-Flow-HF subtype output, in age- and sex-adjusted analyses among participants who developed HF, female sex (*β −*1.22 SD, 95% CI *−*1.42 to *−*1.02) and obesity (*β −*0.31, 95% CI *−*0.53 to *−*0.10) were associated with a more HFpEF-like output. Prior MI (*β* 0.67, 95% CI 0.44 to 0.90), prior coronary artery bypass grafting (CABG) or percutaneous coronary intervention (PCI) (*β* 0.48, 95% CI 0.27 to 0.69), Q waves on the baseline ECG (*β* 0.93, 95% CI 0.70 to 1.15) and QRS duration of 120 ms or more (*β* 0.96, 95% CI 0.68 to 1.25) were associated with a more HFrEF-like output (all P*≤*0.004) (**Figure S6**).

Finally, ECG-Flow-HF was compared with conventional measures from the central ECG reading in the 7,409 participants who had all of these measures (**Table S19**). At 5 years, the ECG-Flow-HF 5-year output had an AUC of 0.819 (95% CI 0.792–0.844). The multivariable conventional ECG model, which combined QRS duration, Cornell voltage, QTc, heart rate, PR interval and Minnesota-coded LVH, Q waves, AF/flutter and complete LBBB, had an AUC of 0.656 (95% CI 0.617–0.696, P<0.001).

## Discussion

In this study, ECG-Flow-HF, a survival-based deep-learning model using a single 12-lead ECG, significantly outperformed clinical risk models for predicting incident HF, including PREVENT-HF and WATCH-DM, the latter specifically developed for individuals with diabetes. Second, ECG-Flow-HF demonstrated clinically acceptable discrimination (AUC >0.75) and consistently outperformed WATCH-DM across subgroups defined by sex, obesity, and CKD, conditions that may complicate HF risk assessment using NT-proBNP. However, its performance in patients with AF could not be evaluated. Third, incorporating WATCH-DM into ECG-Flow-HF resulted in a small but statistically significant improvement in AUC (approximately 0.01), which was not considered clinically meaningful, with no improvement in AUPRC. Finally, the model’s HF phenotype predictions showed clinically plausible associations: an HFrEF prediction was associated with a history of CABG or MI, whereas obesity was more frequently associated with an HFpEF prediction.

Predicting HF is clinically valuable because it can identify people with diabetes for whom preventive measures may reduce future HF risk. Several evidence-based options are available: the American Diabetes Association (ADA) Standards of Care, 2026 recommend an SGLT2 inhibitor with proven HF-prevention benefit for people with T2DM who have asymptomatic (stage B) HF or are at high risk for, or have established, cardiovascular disease^6^. A meta-analysis found that SGLT2 inhibitors reduced first HF hospitalization by approximately 27% among patients with T2DM without HF at baseline (HR, 0.73; 95% CI, 0.63–0.85)^36^, while large observational cohorts have reported a similar reduction in incident HF (HR, 0.70; 95% CI, 0.63–0.78)^37^. A recent meta-analysis showed that glucagon-like peptide-1 (GLP-1) receptor agonists reduced new-onset HF by 23% (HR 0.77; 95% CI 0.65–0.93) in people with T2DM^38^. Other preventive approaches may also reduce HF risk. In an individual-participant meta-analysis of 51 trials, each 5-mmHg reduction in SBP was associated with an 8% lower risk of HF among people with T2DM (HR, 0.92; 95% CI, 0.86–0.99); the absolute risk reduction was about twice that observed in people without diabetes (*−*0.77% vs *−*0.39%), reflecting the higher baseline risk in T2DM^39^. Angiotensin receptor blockers (ARBs) have also been associated with an approximately 30% reduction in HF risk among patients with diabetes^40^. In addition, a lifestyle intervention reduced HFpEF risk among participants with baseline NT-proBNP *≥*125 pg/mL (HR, 0.47; 95% CI, 0.24–0.90; *P* for interaction = 0.003) but had no effect on HFrEF^41^. Risk assessment may also inform diabetes treatment selection, since thiazolidinediones and saxagliptin have been associated with increased HF risk, whereas the effect of insulin remains less certain^9^.

Despite these opportunities, there is no consensus on how best to assess HF risk in people with diabetes^42^. The 2025 American Heart Association (AHA) scientific statement on risk-based HF prevention recommends the PREVENT-HF equation as the first step in estimating HF risk^7^. However, PREVENT-HF was derived in adults without cardiovascular disease and was not designed specifically for people with diabetes^12^. This may partly explain why PREVENT-HF was the weakest model in our study. WATCH-DM, by contrast, was developed specifically to predict incident HF in people with diabetes, and in external validation its discrimination was modest and similar to that of the TRS-HFDM score, although it is more practical for primary prevention^43,44^. Nevertheless, ECG-Flow-HF significantly outperformed WATCH-DM in our analysis, despite WATCH-DM’s development in the ACCORD population. ECG-Flow-HF also has a practical advantage: it needs only a single ECG, whereas WATCH-DM needs ten variables from the medical history, physical examination, laboratory tests and the ECG itself. A model with a single input may be easier to embed in routine care and less affected by missing data, which in clinical practice often limits the use of multivariable risk scores or requires imputation.

Beyond clinical risk scores, guidelines recommend natriuretic peptide testing to refine HF risk assessment in people with diabetes. The ADA Standards of Care recommend measuring B-type natriuretic peptide (BNP) or NT-proBNP, followed by echocardiography when levels are abnormal, to identify stage B HF^6^. The AHA statement positions biomarkers after clinical risk equations as a step to reclassify risk^7^. Natriuretic peptide-based screening has shown clinical value. In STOP-HF, BNP-guided screening with collaborative care reduced left ventricular (LV) dysfunction with or without HF in people with cardiovascular risk factors^45^. In TARTAN-HF, NT-proBNP screening identified previously unrecognized HF, mostly HFpEF, in about one in four people with diabetes^46^. However, these findings also show that natriuretic peptides largely reflect myocardial stress that is already present, often at a stage when HF is already established^47^. Prevention would benefit from identifying risk earlier, before structural and hemodynamic abnormalities develop^7^. In our previous study of a multi-ethnic cohort free of cardiovascular disease at baseline, ECG-Flow-HF predicted incident HF significantly better than NT-proBNP^26^. One possible explanation is that the ECG captures subtle electrical changes that precede overt dysfunction. These may include early LV systolic or diastolic dysfunction, LVH and remodeling, conduction and repolarization abnormalities, and features related to biological age^18,48^. Detecting these changes earlier would leave more time for prevention. Natriuretic peptide levels are also influenced by conditions common in diabetes. They are higher with older age, AF and CKD, and lower with obesity. This has led to different proposed cut-points across patient groups and complicates their use in routine practice^49^. In our cohort, 62% of participants had obesity and 37% had CKD. ECG-Flow-HF nevertheless discriminated well across subgroups defined by age, obesity, and CKD.

### Clinical Implication

Taken together, our findings suggest that AI-enabled ECG analysis could support earlier HF risk assessment and prevention in people with diabetes. ECGs are already widely recorded in this population. Guidelines recommend a resting ECG in people with diabetes who have hypertension or suspected cardiovascular disease, and abnormalities such as Q waves or LVH prompt further cardiovascular evaluation^6,50^. AI analysis could therefore extract additional prognostic information from ECGs that are already part of routine care, without extra tests or visits. Because ECG-Flow-HF needs only the ECG waveform, it could also be integrated into electronic health records or ECG management systems to flag high-risk patients automatically. Several questions should be answered before clinical adoption. First, prospective screening trials, similar in design to STOP-HF and TARTAN-HF, are needed to test whether an AI-ECG-guided strategy improves the detection of stage B and unrecognized HF in people with diabetes compared with an NT-proBNP-guided strategy. Second, longer-term trials should evaluate whether starting preventive therapies such as SGLT2 inhibitors on the basis of AI-ECG risk reduces incident symptomatic HF and mortality. Finally, studies should examine whether AI-ECG-estimated risk changes in response to interventions such as BP lowering, SGLT2 inhibitors, ACEI, GLP-1 receptor agonists or weight management. This would show whether the model could also be used to monitor treatment response.

### Limitation

This study has several limitations. First, NT-proBNP was not measured in ACCORD, so we could not compare ECG-Flow-HF directly with natriuretic peptides. However, in our previous study in MESA, ECG-Flow-HF predicted incident HF better than NT-proBNP, and also better than cardiac magnetic resonance measures of LV mass, LV volumes and LV ejection fraction^26^. Second, the outcome included only HF hospitalizations and HF deaths, so milder HF managed in outpatient settings may have been missed. In addition, antihypertensive treatment in the BP trial, including diuretics, may have masked HF symptoms and led to some misclassification of HF events. At baseline, 22% of participants were taking a thiazolidinedione, which can cause fluid retention, and the intensive glycaemia strategy increased its use. Results were unchanged after stratification by treatment arm and adjustment for baseline thiazolidinedione and insulin use, but treatment after randomization may still have affected event rates and the performance of the baseline scores. Third, this was a post hoc analysis of a trial population selected for poor glycemic control and high cardiovascular risk, which may not represent the broader population with diabetes seen in routine care. Participants were enrolled between 2001 and 2005, before SGLT2 inhibitors and GLP-1 receptor agonists were widely used. HF incidence and the performance of risk models may therefore differ under current treatment. In addition, ACCORD did not record ejection fraction at the time of HF diagnosis, so the subtype output of ECG-Flow-HF could not be validated against HF phenotype. However, its associations with clinical characteristics were consistent with established differences between HFpEF and HFrEF: female sex and obesity were associated with a more HFpEF-like output, whereas prior MI, prior coronary revascularization and Q waves were associated with a more HFrEF-like output. Fourth, baseline HF was defined by recorded history, without natriuretic peptides or imaging, so unrecognized HF may have been present. Fifth, follow-up after the randomized phase came from ACCORDION, the times of HF events in the two outcome files had to be reconciled, and only 32% of participants were still followed at 10 years, so the 10-year estimates depend on the censoring weights. Finally, ACCORD was conducted only in the United States and Canada, so our findings need validation in other regions and healthcare systems.

## Conclusion

In people with diabetes, ECG-Flow-HF, an AI model that uses a single 12-lead ECG, discriminated incident HF better than the clinical risk scores WATCH-DM and PREVENT-HF. AI-enabled ECG analysis may therefore offer a simple and scalable approach to HF risk assessment in this high-risk population. Prospective studies are needed to determine whether this approach improves outcomes and is cost-effective compared with natriuretic peptide-based screening, and whether initiating SGLT2 inhibitors, GLP-1 receptor agonists and lifestyle interventions on the basis of AI-ECG risk reduces the burden of HF.

## Declarations

### Conflict of interest

GYHL reports institutional consultancy, advisory and/or speaker roles for BMS/Pfizer, Boehringer Ingelheim, Anthos, Novartis, J&J/Janssen, Regeneron, Boston Scientific, Huawei (No fees are received personally). All the disclosures happened outside the submitted work. RS has received research grants from the British Heart Foundation, Biotronik, and AstraZeneca and has served in advisory and consulting roles or received speaker honoraria from AstraZeneca, Bayer, Medtronic, Roche, Novartis, Vifor, Pharma cosmos, Novo Nordisk, Daiichi Sankyo, Pfizer, and Boehringer Ingelheim. SRM has previously been a researcher for HeartLung.AI Technologies. However, no fees or other financial support were received by SRM, either directly or indirectly, in relation to this project, and there is no connection between the present project and the company. All the disclosures happened outside the submitted work. The other authors did not report conflicts of interest to disclose outside of the submitted work.

### Funding

No funding was received for this work. There was no funder, so no funder had a role in study design, data collection, data analysis, data interpretation or writing of the report.

### Data availability

Action to Control Cardiovascular Risk in Diabetes (ACCORD) data are available to approved researchers through the NHLBI BioData Catalyst and dbGaP (phs003562.v1.p1; phs003551.v1.p1). The authors are not permitted to share individual-level data.

### Code availability

The development record of ECG-Flow-HF (the code for cohort construction, model training and internal validation in HEEDB, and the analysis notebook of the external validation in ACCORD) is kept in a private GitHub repository: https://github.com/Rezamrj/ECG-Flow-HF-Records. The repository is not public; requests for access can be addressed to the authors.

## Acknowledgment

This work was prepared using Action to Control Cardiovascular Risk in Diabetes (ACCORD) Research Materials obtained from the NHLBI BioData Catalyst and does not necessarily reflect the opinions or views of the ACCORD or the NHLBI.

## Ethics approval and consent to participate

According to the University of Liverpool Central Research Ethics Committee, the secondary analysis of de-identified data does not require institutional ethical approval.

## Author contributions

Seyed Reza Mirjalili conceived and designed the study, obtained access to the data, performed the analyses, drafted the manuscript and revised it in response to the co-authors’ comments. Zahra Heidari Meybodi participated in data analysis evaluation and reviewing the manuscript, Koohyar Ahmadzadeh, Khashayar Farshid, Amirreza Sabhizadeh, Yalin Zheng, Gregory Y.H. Lip and Rajiv Sankaranarayanan critically reviewed the manuscript and provided comments. All authors approved the final version.

## AI disclosure

An AI language model (ChatGPT) was used solely for language editing; the authors reviewed all text and take full responsibility for the content.

## Abbreviations

ACCORD: Action to Control Cardiovascular Risk in Diabetes
ACCORDION: ACCORD Follow-on Study
ACEI: Angiotensin-converting enzyme inhibitor
ADA: American Diabetes Association
AF: Atrial fibrillation
AHA: American Heart Association
AI: Artificial intelligence
AI-ECG: Artificial intelligence-enabled electrocardiography
ARB: Angiotensin receptor blocker
AUC: Area under the receiver operating characteristic curve
AUPRC: Area under the precision–recall curve
BMI: Body mass index
BNP: B-type natriuretic peptide
BP: Blood pressure
CABG: Coronary artery bypass grafting
CI: Confidence interval
CKD: Chronic kidney disease
CKD-EPI: Chronic Kidney Disease Epidemiology Collaboration
ECG: Electrocardiogram/electrocardiography
eGFR: Estimated glomerular filtration rate
GLP-1 RA: Glucagon-like peptide-1 receptor agonist
HbA1c: Glycated hemoglobin
HF: Heart failure
HFpEF: Heart failure with preserved ejection fraction
HFrEF: Heart failure with reduced ejection fraction
HR: Hazard ratio
IDI: Integrated discrimination improvement
IQR: Interquartile range
LBBB: Left bundle branch block
LV: Left ventricular
LVH: Left ventricular hypertrophy
MESA: Multi-Ethnic Study of Atherosclerosis
MI: Myocardial infarction
NHLBI: National Heart, Lung, and Blood Institute
NRI: Net reclassification improvement
NT-proBNP: N-terminal pro-B-type natriuretic peptide
PAD: Peripheral artery disease
PCI: Percutaneous coronary intervention
PREVENT-HF: Predicting Risk of cardiovascular disease EVENTs – heart failure equation
QTc: Corrected QT interval
RCT: Randomized controlled trial
ROC: Receiver operating characteristic
SBP: Systolic blood pressure
SD: Standard deviation
SGLT2: Sodium–glucose cotransporter 2
STOP-HF: St Vincent’s Screening to Prevent Heart Failure
T2DM: Type 2 diabetes mellitus
TARTAN-HF: Targeted Assessment in High-Risk Patients with Diabetes to Identify Undiagnosed Heart Failure
TRS-HFDM: TIMI Risk Score for Heart Failure in Diabetes

---

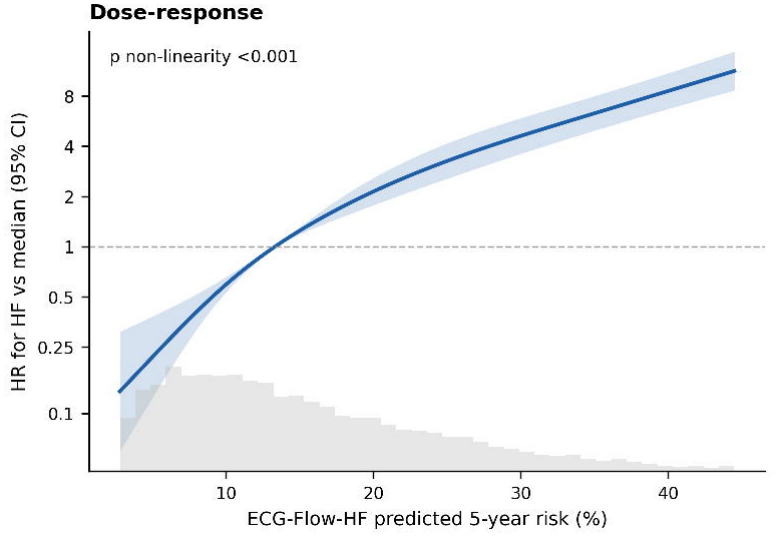

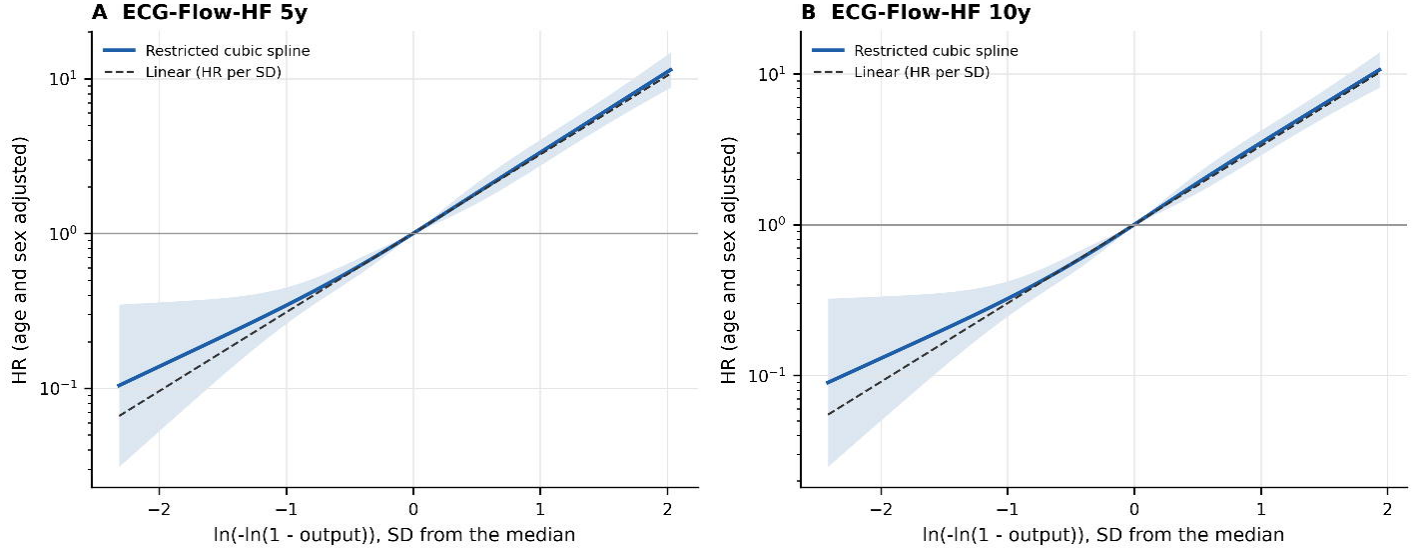

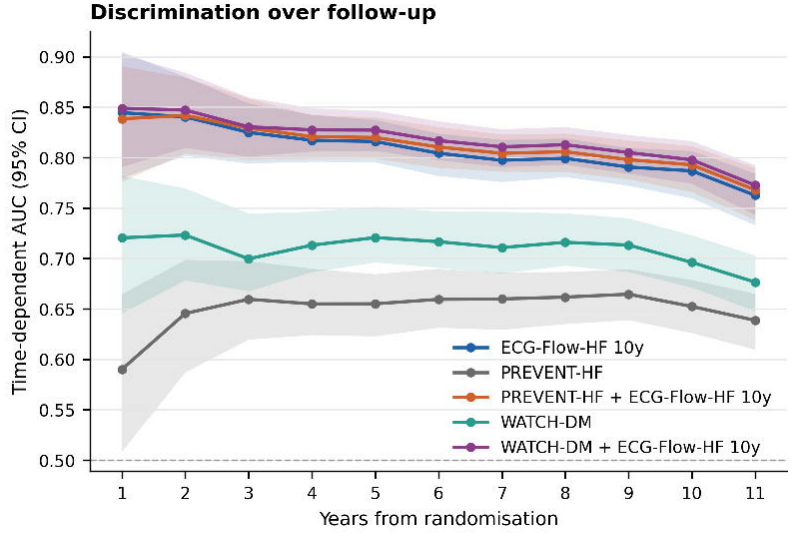

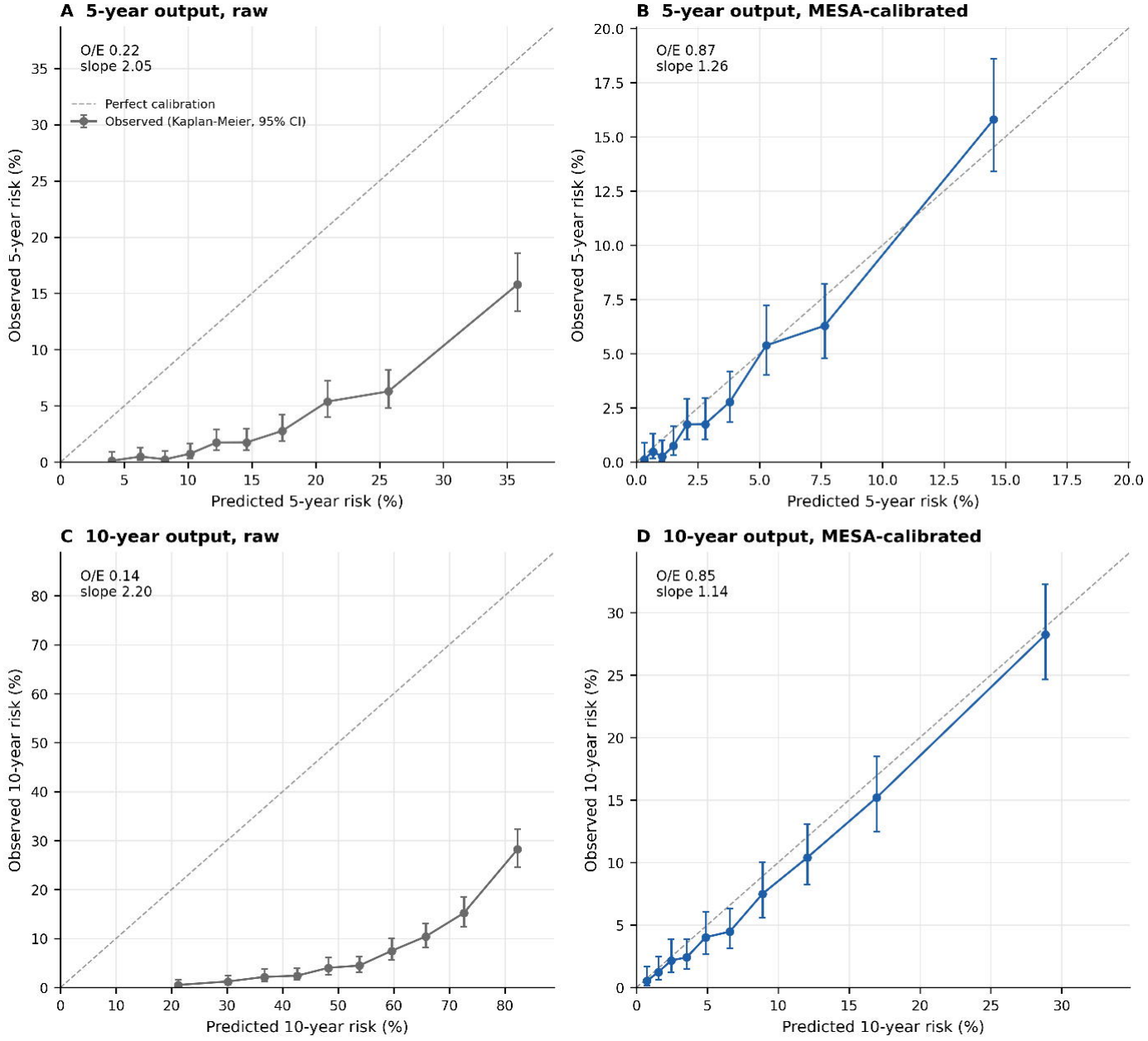

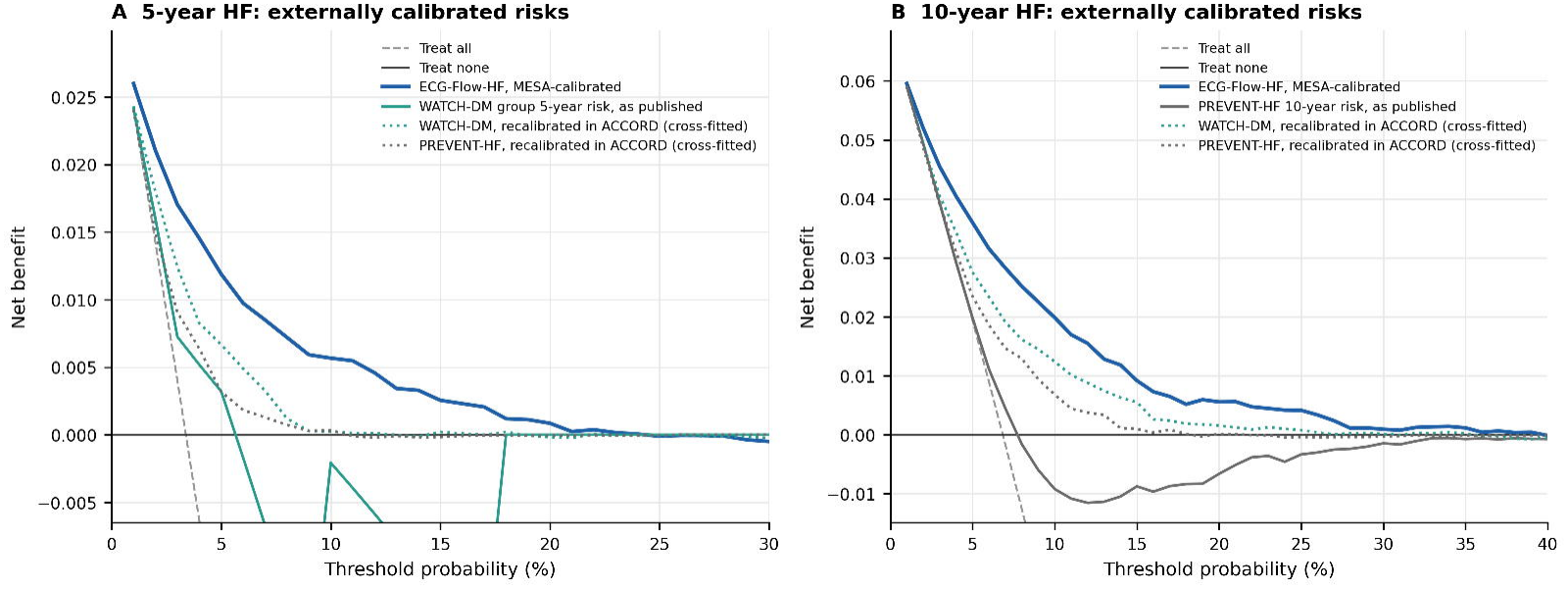

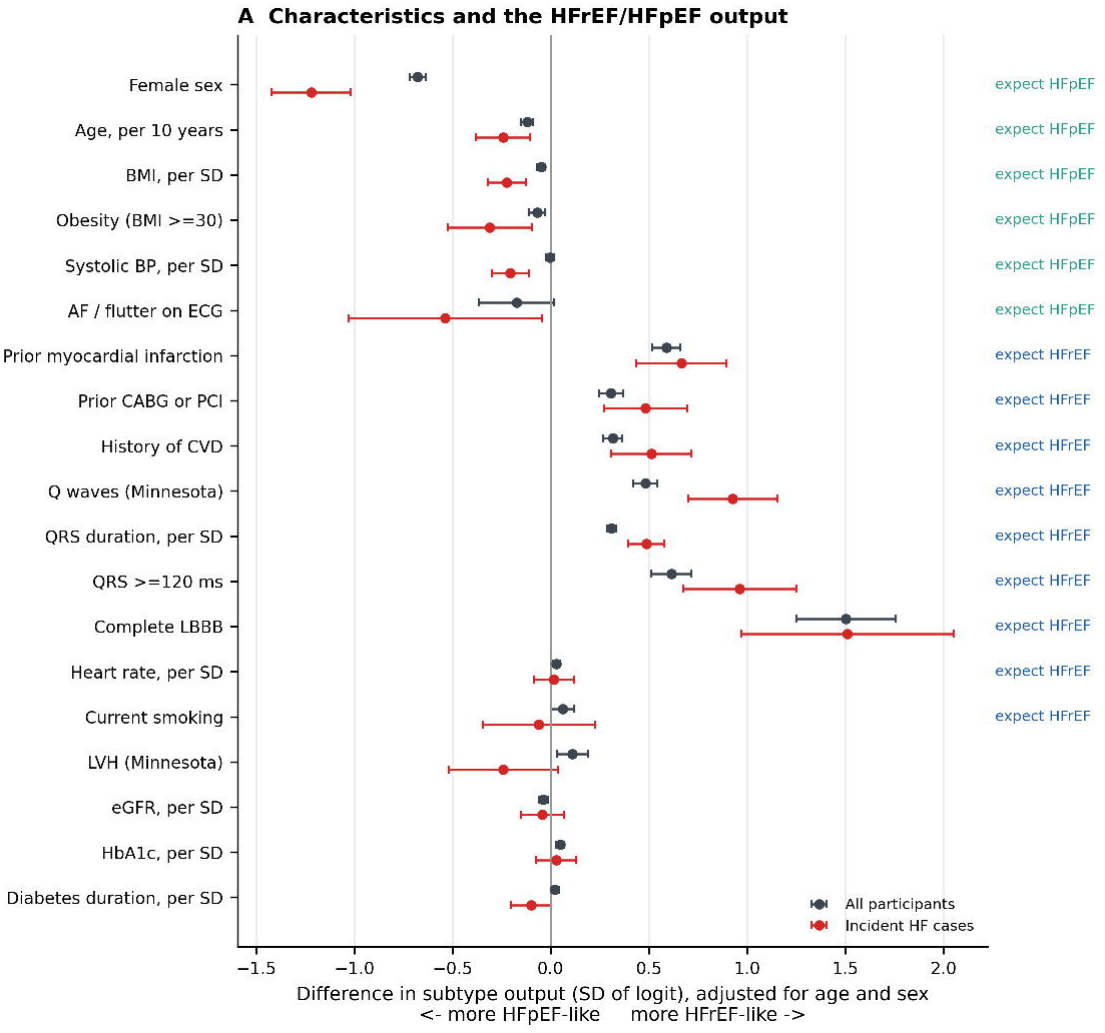

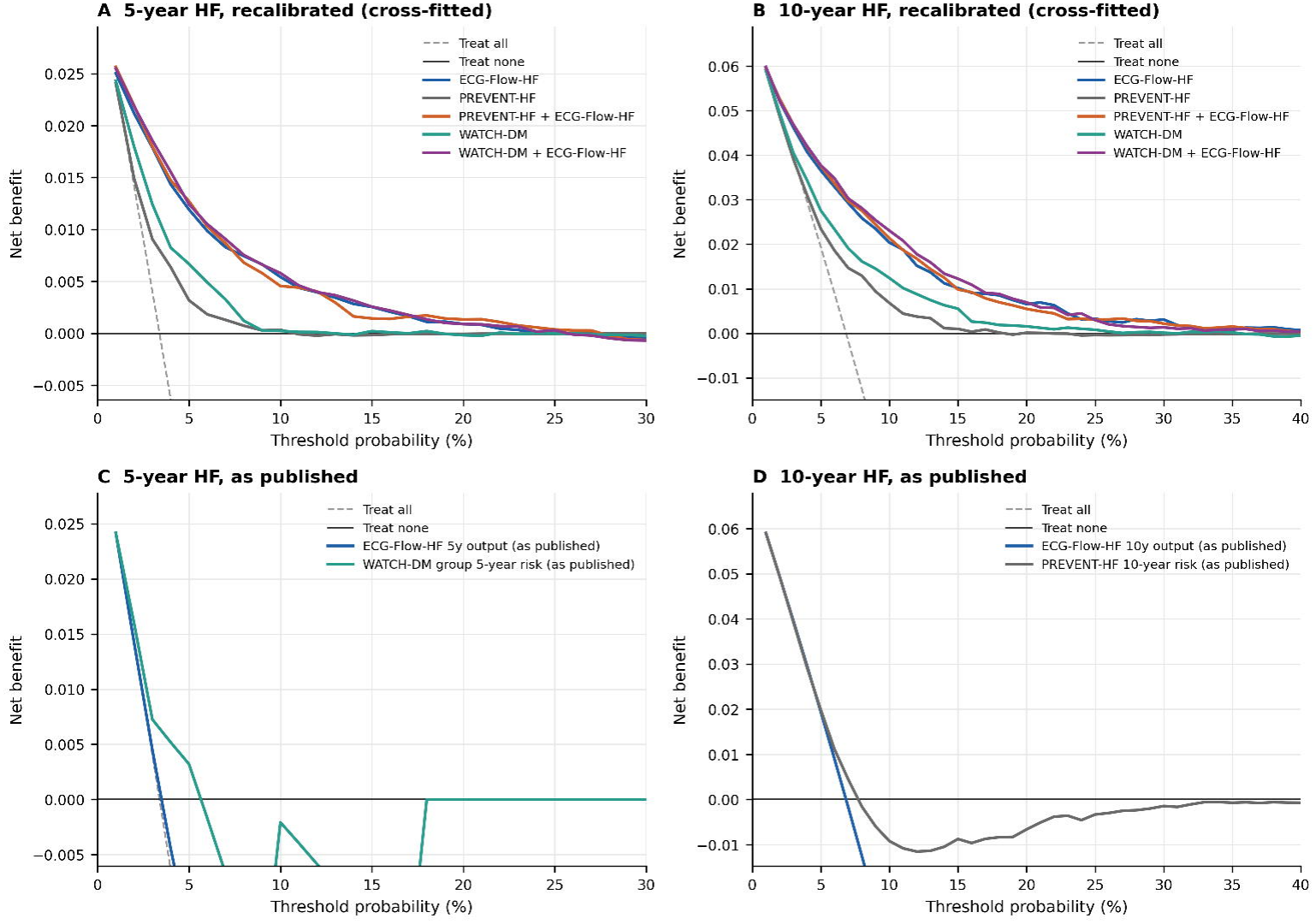

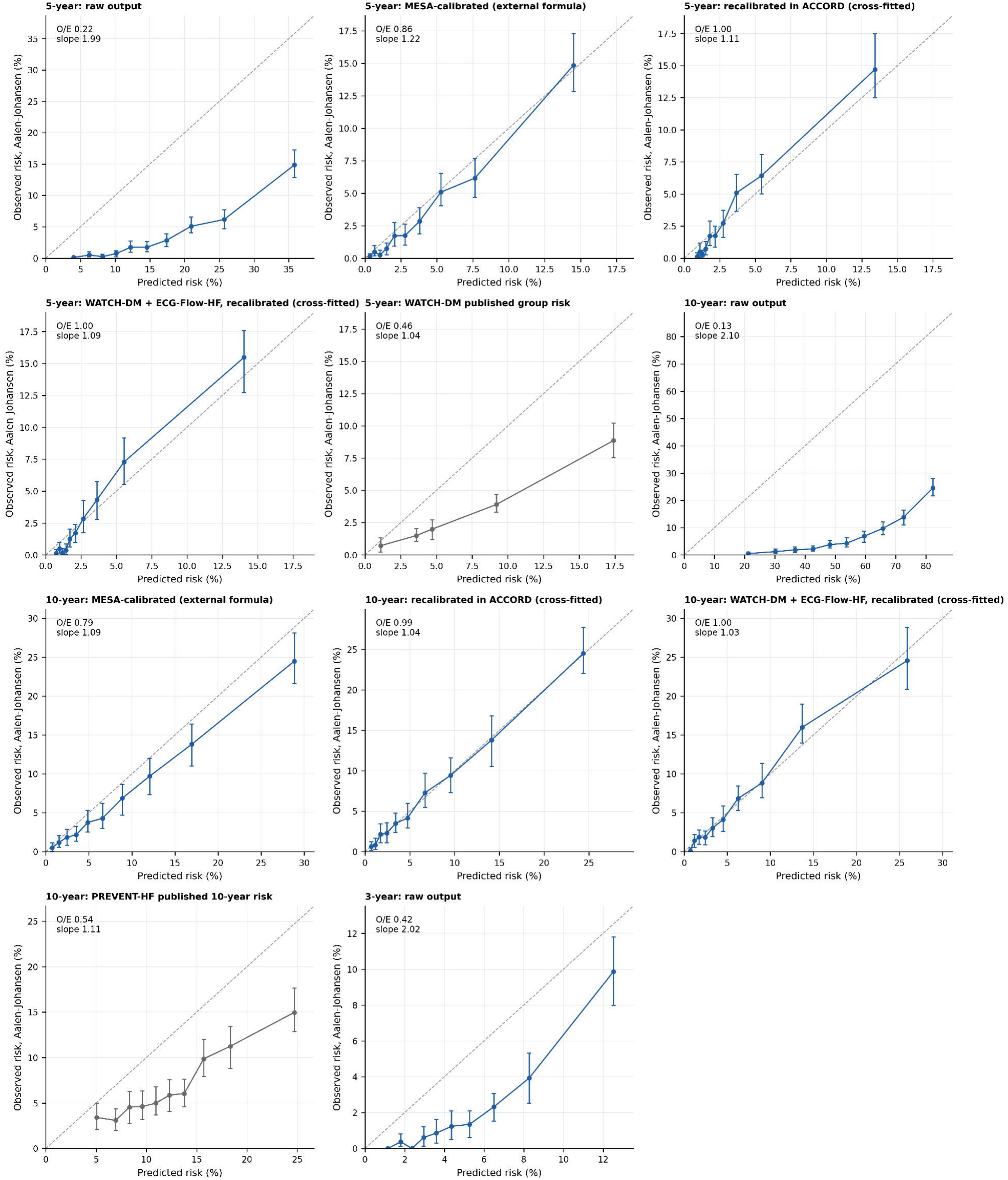

## Notes

### Clinical Trial

NCT00000620

### Summary of Updates

This version has been revised to update the following: Outcome ascertainment: HF events from the ACCORD trial and ACCORDION outcome files were reconciled, and the ACCORDION outcome procedures are now described. The number of incident HF events changed from 509 to 521. Primary analysis: a prespecified primary analysis is now stated. It is discrimination for HF within 5 years by the ECG-Flow-HF 5-year output compared with WATCH-DM, because 5 years lies within the adjudicated randomized phase and matches the WATCH-DM horizon. Results at 3, 8 and 10 years are secondary. The abstract, results and figures were updated accordingly. Calibration: calibration analyses were added, using a recalibration formula derived in MESA and applied without refitting, together with recalibration within ACCORD and calibration by subgroup. Decision curve analysis now uses the externally calibrated risks. Sensitivity, specificity and predictive values at selected risk thresholds were added. New analyses were added: tests of proportional hazards with hazard ratios by period of follow-up, and a complementary log-log transformation of the output. Further additions are stratification by treatment arm with adjustment for baseline thiazolidinedione and insulin use, and paired comparisons at 3, 5, 8 and 10 years with refitted bootstrap. There are also sensitivity analyses restricted to the randomized phase, landmark analyses, covariate-dependent censoring weights, complete follow-up, and the intended population of PREVENT-HF. Subgroup interaction P values were adjusted with the Holm method. Effect modification by CKD and age is now reported. A comparison of participants with and without an available baseline ECG was added. The text states that model weights were not retrained or recalibrated in ACCORD. Figures: Figure 3 was redesigned to show ROC curves, precision-recall curves, discrimination over follow-up and decision curves at 5 years. The calibration figure is in the Supplementary Material. Supplementary Material was expanded, and supplementary tables and figures were renumbered to follow the order of citation. The Discussion was revised. It now reports that adding WATCH-DM to ECG-Flow-HF gave a small but significant improvement in discrimination. Limitations were added on baseline HF definition, thiazolidinedione use and reconciliation of follow-up between the two outcome files. Abbreviations were made consistent, and typographical errors were corrected. The main conclusions are unchanged.

