## Supplementary Materials for "AI-Enabled Electrocardiography for Heart Failure Prediction in Type 2 Diabetes: Insights from ECG-Flow-HF in the ACCORD Trial"

Supplementary Material

Seyed Reza Mirjalili[1], Zahra Heidari Meybodi[1], Koohyar Ahmadzadeh[1], Khashayar Farshid[1], Amirreza Sabhizadeh[1], Yalin Zheng[1], Gregory Y.H Lip[*1,2,3], Rajiv Sankaranarayanan[*1,4]

[1]Institute of Life Course and Medical Sciences, University of Liverpool, Liverpool, United Kingdom
[2]Department of Clinical Medicine, Aalborg University, Aalborg, Denmark
[3]Department of Cardiology, Lipidology and Internal Medicine with Intensive Coronary Care Unit, Medical University of Bialystok, Bialystok, Poland
[4]University Hospitals of Liverpool Group, Liverpool, UK

Preprint – not peer reviewed

| | | |
|---|---|---|
| S5 | Hazard Ratios by Period of Follow-up | 11 |
| S6 | Association of ECG-Flow-HF with Incident Heart Failure After Stratification by Treatment Arm | 12 |
| S7 | Association of the ECG-Flow-HF 5-Year Output with Incident Heart Failure Across Subgroups | 13 |
| S8 | Discrimination of ECG-Flow-HF, WATCH-DM, PREVENT-HF and Combined Models | 14 |
| S9 | Paired Comparisons of Discrimination at 3, 5, 8 and 10 Years, Including Combined Models Against ECG-Flow-HF Alone | 16 |
| S10 | Discrimination for 5-Year Heart Failure Across Subgroups | 18 |
| S11 | Sensitivity Analyses of Discrimination for Heart Failure by 5 Years | 20 |
| S12 | ECG-Flow-HF and PREVENT-HF in the Intended Population of PREVENT-HF | 21 |
| S13 | Calibration of ECG-Flow-HF, WATCH-DM and PREVENT-HF | 22 |
| S14 | Calibration of the External Formula by Subgroup | 23 |
| S15 | Risk Reclassification After Adding ECG-Flow-HF to WATCH-DM and PREVENT-HF | 25 |
| S16 | Reclassification with Confidence Intervals from a Bootstrap in Which Models Were Refitted | 26 |
| S17 | Net Benefit of Externally Calibrated ECG-Flow-HF at Selected Thresholds | 27 |
| S18 | Operating Characteristics at Selected Risk Thresholds | 28 |
| S19 | Discrimination of ECG-Flow-HF Compared with Conventional ECG Measures | 29 |

### List of Figures

| | | |
|---|---|---|
| S1 | Association Between ECG-Flow-HF Predicted Risk and Incident Heart Failure | 31 |
| S2 | Association Between the ECG-Flow-HF Output and Incident Heart Failure on the Complementary Log–Log Scale | 32 |
| S3 | Time-Dependent AUC by Year of Follow-up | 33 |
| S4 | Calibration of ECG-Flow-HF Before and After External Recalibration | 34 |
| S5 | Decision Curves with Externally Calibrated Risks | 35 |
| S6 | Construct Validity of the ECG-Flow-HF Subtype Output | 36 |
| S7 | Decision Curve Analysis for 5-Year and 10-Year Heart Failure | 37 |
| S8 | Calibration Before and After Recalibration | 38 |

### ECG-Flow-HF model

#### Data Sources

Model development, internal validation, and hold-out testing used the Harvard–Emory ECG Database (HEEDB)[1], a repository of approximately ten million 12-lead electrocardiograms (ECGs) acquired during routine clinical care at Massachusetts General Hospital (Harvard site; ~1.8 million patients) and Emory University Hospital (Emory site; ~350,000 patients), with linked International Classification of Diseases (ICD)-9 and ICD-10 diagnostic codes.

Heart failure (HF) cases were identified by the presence of at least one HF diagnostic code at either site: ICD-9 428.x and the hypertensive heart disease codes with HF (402.01, 402.11, 402.91, 404.01, 404.03, 404.11, 404.13, 404.91, 404.93), and ICD-10 I50.x, I11.0, I13.0, and I13.2. The index date was defined as the earliest recorded occurrence of any qualifying code. To ensure that the model learned pre-clinical rather than peri-diagnostic signal, ECGs were eligible only if acquired between 2-15 years before the index date; the 2-year blanking period excluded recordings obtained during the diagnostic work-up. Controls were patients with no HF code at any point in their record. Because controls have no diagnosis date, a pseudo-index date was defined as the date of the patient's last ECG, and the identical 2-to-15-year eligibility window was applied relative to that date so that case and control ECGs were sampled from equivalent positions in the patient record. In both arms, patients were required to have an ECG record spanning at least 2 years and at least one eligible ECG. Applying these criteria yielded 39,157 HF cases (Harvard 30,360; Emory 8,797) with 503,453 eligible ECGs and a control pool of 578,914 patients. Controls were matched to cases within site by patient-level propensity-score matching using logistic regression on mean age at ECG acquisition, sex, race, and mean ECG acquisition year, with 1:5 nearest-neighbor matching and a caliper of 0.2 standard deviations of the logit propensity score. The matched cohort comprised 35,542 cases and 176,750 controls. For each case, up to 25 eligible ECGs were retained; for each control, up to five ECGs closest to the pseudo-index date were retained, giving 938,380 ECGs in total. The cohort was partitioned into training, validation, and test sets by a patient-level 70/15/15 split stratified by site and case status, with an explicit check that no patient appeared in more than one partition (training 657,611 ECGs; validation 140,543; test 140,226). Complete data on matching covariates, waveform files, and outcome labels were required; no imputation was performed. Sample size was determined by the number of eligible patients in the source database rather than a formal power calculation, as no established sample-size methodology exists for high-dimensional waveform models.

HF subtype labels were derived for a secondary prediction task. Patients whose HF coding included systolic HF (ICD-10 I50.2x; ICD-9 428.2x) but not diastolic HF were labelled as reduced-ejection-fraction (HFrEF) phenotype, and those coded for diastolic HF (I50.3x; 428.3x) but not systolic HF as preserved-ejection-fraction (HFpEF) phenotype (9,184 and 11,001 patients in the matched cohort, respectively). Patients coded for both, for combined HF only, or for unspecified HF only and all controls carried no subtype label, and their subtype loss contribution was masked during training. We note explicitly that these ICD-based labels are proxies for the echocardiographic phenotype.

#### ECG Preprocessing and Cross-Cohort Harmonization

A shared, fixed preprocessing pipeline was applied identically to every recording in every cohort, without any statistics estimated from the data. Waveforms were resampled to 500 Hz by fast-Fourier-transform resampling to 5,000 samples per lead, and the eight independent leads (I, II, V1–V6) were retained, the remaining four being linear combinations of leads I and II. To harmonize sources by physics rather than by data-derived scaling, all recordings were first converted to physical microvolts using the device gain documented in each file's metadata, then filtered with a fixed fourth-order zero-phase Butterworth band-pass of 0.5–40 Hz and finally divided by a fixed constant of 1,000 (so that 1 mV corresponds to 1.0). This procedure preserves absolute voltage, which is itself clinically informative in HF. Because gains are device constants, the filter is fixed, and the scale is constant, no information from validation, test, or Action to Control Cardiovascular Risk in Diabetes (ACCORD) data can enter the transform, and the harmonization is free of leakage by construction.

#### Model Architecture and Training

The model was built on ECGFlow[2], a one-dimensional vision transformer (patch size 50, embedding dimension 800, 12 blocks; 92.7 million parameters) pretrained as a masked autoencoder on 800,035 unlabeled 12-lead ECGs from MIMIC-IV-ECG[3]. The encoder's 800-dimensional pooled representation fed two task-specific heads: a survival head (linear, $800 \rightarrow 15$) producing one hazard logit per yearly interval, and a subtype head (linear, $800 \rightarrow 1$) producing an HFrEF-phenotype logit. The joint loss was the discrete-time survival negative log-likelihood plus 0.4 times a binary cross-entropy on the subtype logit, the latter evaluated only on observations with a subtype label. The patch-embedding layer and the first eight transformer blocks were frozen, leaving the upper four blocks and both heads trainable (30.9 million parameters, 33.3%). The model was optimized with AdamW (peak learning rate $3 \times 10^{-5}$, weight decay $10^{-4}$) under a one-cycle schedule with 10% warm-up, batch size 128, and bfloat16 mixed precision, for eight epochs. Validation Harrell's C-index was computed after each epoch, and the best-performing checkpoint (epoch 7) was retained.

#### PREVENT-HF: Prediction of Risk and Events via a Validated Evaluation of New Tools for Heart Failure

PREVENT-HF was developed using a Cox proportional hazards model informed by longitudinal follow-up data encompassing more than 500,000 patient-years across ethnically diverse populations. The core model includes eight predictors: age, sex, systolic blood pressure (SBP), diabetes, current smoking, body mass index (BMI), estimated glomerular filtration rate (eGFR), and the use of antihypertensive medication. eGFR is calculated using the 2021 Chronic Kidney Disease Epidemiology Collaboration (CKD-EPI) creatinine-based equation. The model also allows the incorporation of additional variables, including the urinary albumin-to-creatinine ratio (UACR), hemoglobin A1c (HbA1c), and residential postcode, which can be used to derive an area-level social deprivation index and further refine individual risk estimates.

In the present study, we calculated 10-year PREVENT-HF risk estimates using the core predictors and the published equation and regression coefficients, applying them to our study population. PREVENT-HF was applied to all participants in the main analysis, including 46 participants outside its age range of 30–79 years and those with baseline cardiovascular disease, for whom it was not designed. A sensitivity analysis was restricted to its intended population (**Table S12**).[4]

#### WATCH-DM Risk Score

The integer-based WATCH-DM score was calculated as published by Segar et al[5]. Points were assigned as follows: age $<50$ years 0, 50–54 years 1, 55–59 years 2, 60–64 years 3, 65–69 years 4, 70–74 years 5 and $\geq 75$ years 6; BMI $<25$ $kg/m^2$ 0, 25–34 $kg/m^2$ 1, 35–39 $kg/m^2$ 2 and $\geq 40$ $kg/m^2$ 5; SBP $<100$ mmHg 0, 100–139 mmHg 1, 140–159 mmHg 2 and $\geq 160$ mmHg 3; diastolic blood pressure $<60$ mmHg 2, 60–79 mmHg 1 and $\geq 80$ mmHg 0; fasting plasma glucose $<125$ mg/dL 0, 125–199 mg/dL 1, 200–299 mg/dL 2 and $\geq 300$ mg/dL 3; serum creatinine $<1.0$ mg/dL 0, 1.0–1.49 mg/dL 2 and $\geq 1.5$ mg/dL 5; high-density lipoprotein (HDL) cholesterol $<30$ mg/dL 2, 30–59 mg/dL 1 and $\geq 60$ mg/dL 0; QRS duration $\geq 120$ ms 3; prior myocardial infarction 3; and prior coronary artery bypass grafting 2. Published 5-year HF risks were assigned by score group ($\leq 7$, 1.1%; 8–9, 3.6%; 10, 4.7%; 11–13, 9.2%; $\geq 14$, 17.4%). Missing prior myocardial infarction or coronary artery bypass grafting was taken as absent only in participants without baseline cardiovascular disease. Because WATCH-DM was derived in part from ACCORD participants, its performance in this cohort is likely to be optimistic[5].

#### Outcome construction

The data release contains two outcome files: one for the randomized phase of ACCORD and one for the ACCORD Follow-On Study (ACCORDION). HF was recorded in 444 participants in the trial file and 696 in the ACCORDION file; 425 had HF in both. The analysis therefore used the trial file for events and times during the randomized phase, and the ACCORDION file only for events after the end of each participant's trial follow-up. With this definition there were 521 incident HF events in the analytic cohort, of which 310 occurred in the randomized phase.

#### Calibration and recalibration

As ECG-Flow-HF was developed using a 1:5 case–control design, its raw output does not represent an absolute probability of developing HF. Rather, it provides a relative score that enables discrimination between individuals at different levels of risk. To convert this score into an absolute risk estimate suitable for population-based applications, we previously used the Multi-Ethnic Study of Atherosclerosis (MESA) cohort to derive a recalibration equation. In the present study, we applied this previously established recalibration equation, without modification or further adjustment using ACCORD data, to assess the model's calibration in the ACCORD population.

| **Model output** | **A** | **B** |
| --- | --- | --- |
| 10-year risk of heart failure | $-2.1893$ | 1.9330 |
| 5-year risk of heart failure | $-0.5594$ | 1.6273 |

For comparison, risks were also recalibrated within ACCORD: in five-fold cross-fitting, a Fine–Gray model with the standardized ECG-Flow-HF output (or benchmark score) as the only covariate was fitted in four folds, and the predicted cumulative incidence at the horizon was calculated for the held-out fold as:

The observed-to-expected ratio was the Aalen–Johansen cumulative incidence divided by the mean predicted risk. The calibration slope was the coefficient of in a Cox model with follow-up censored at the horizon; a slope of 1 is ideal.

#### Sensitivity analyses

Hazard ratios were re-estimated with stratification by the eight factorial treatment arms and adjustment for baseline thiazolidinedione and insulin use (**Table S6**), within periods of follow-up (**Table S5**) and after complementary log–log transformation of the output (**Table S4**). Discrimination was re-estimated by counting only events in the randomized phase, in landmark analyses starting 1 and 2 years after randomization, with censoring weights that depended on baseline covariates, and in participants with complete follow-up (**Table S11**).

**Table S1.** Baseline Characteristics of Included and Excluded Participants

| **Characteristic** | **Total N=10,251** | **Included N=8,458** | **Excluded N=1,793** | **P value** | **Missing, N (%)** |
|---|---|---|---|---|---|
| **Age, years, mean (SD)** | 62.8 (6.6) | 62.7 (6.6) | 63.2 (6.8) | 0.007 | 0 (0.0%) |
| **Female, n (%)** | 3952 (38.6%) | 3266 (38.6%) | 686 (38.3%) | 0.800 | 0 (0.0%) |
| **Race/ethnicity** | | | | $<0.001$ | 0 (0.0%) |
| **Black, n (%)** | 1953 (19.1%) | 1556 (18.4%) | 397 (22.1%) | - | - |
| **Hispanic, n (%)** | 737 (7.2%) | 634 (7.5%) | 103 (5.7%) | - | - |
| **Other, n (%)** | 1168 (11.4%) | 945 (11.2%) | 223 (12.4%) | - | - |
| **White, n (%)** | 6393 (62.4%) | 5323 (62.9%) | 1070 (59.7%) | - | - |
| **Glycaemia Arm** | | | | 0.184 | 0 (0.0%) |
| **Intensive glycaemia, n (%)** | 5128 (50.0%) | 4205 (49.7%) | 923 (51.5%) | - | - |
| **Standard glycaemia, n (%)** | 5123 (50.0%) | 4253 (50.3%) | 870 (48.5%) | - | - |
| **BP / Lipid Trial Arm** | | | | 0.044 | 0 (0.0%) |
| **BP trial: intensive, n (%)** | 2362 (23.0%) | 1905 (22.5%) | 457 (25.5%) | - | - |
| **BP trial: standard, n (%)** | 2371 (23.1%) | 1956 (23.1%) | 415 (23.1%) | - | - |
| **Lipid trial: fibrate, n (%)** | 2765 (27.0%) | 2302 (27.2%) | 463 (25.8%) | - | - |
| **Lipid trial: placebo, n (%)** | 2753 (26.9%) | 2295 (27.1%) | 458 (25.5%) | - | - |
| **Past Medical History** | | | | | |
| **History of CVD, n (%)** | 3609 (35.2%) | 2819 (33.3%) | 790 (44.1%) | $<0.001$ | 0 (0.0%) |
| **Prior myocardial infarction, n (%)** | 1590 (15.5%) | 1186 (14.0%) | 404 (22.5%) | $<0.001$ | 0 (0.0%) |
| **Prior stroke, n (%)** | 630 (6.1%) | 487 (5.8%) | 143 (8.0%) | $<0.001$ | 0 (0.0%) |
| **Angina/ischaemia, n (%)** | 1168 (11.4%) | 909 (10.7%) | 259 (14.4%) | $<0.001$ | 0 (0.0%) |
| **Prior CABG, n (%)** | 1171 (11.4%) | 886 (10.5%) | 285 (15.9%) | $<0.001$ | 0 (0.0%) |
| **Prior PCI, n (%)** | 1187 (11.6%) | 927 (11.0%) | 260 (14.5%) | $<0.001$ | 0 (0.0%) |
| **Diabetes duration, years, mean (SD)** | 10.8 (7.6) | 10.7 (7.5) | 11.5 (8.0) | $<0.001$ | 92 (0.9%) |
| **Current smoker, n (%)** | 1429 (13.9%) | 1194 (14.1%) | 235 (13.1%) | 0.278 | 0 (0.0%) |
| **Ever smoker, n (%)** | 4614 (51.7%) | 3788 (51.6%) | 826 (52.4%) | 0.551 | 1332 (13.0%) |
| **Physical Examination** | | | | | |
| **BMI, kg/$m^2$, mean (SD)** | 32.2 (5.4) | 32.2 (5.4) | 32.5 (5.5) | 0.008 | 6 (0.1%) |
| **Systolic BP, mmHg, mean (SD)** | 136.4 (17.1) | 136.4 (16.9) | 136.3 (18.1) | 0.955 | 46 (0.4%) |
| **Diastolic BP, mmHg, mean (SD)** | 74.9 (10.7) | 75.0 (10.5) | 74.5 (11.2) | 0.143 | 46 (0.4%) |
| **Heart rate, bpm, mean (SD)** | 72.7 (11.8) | 72.7 (11.7) | 72.5 (12.1) | 0.608 | 49 (0.5%) |
| **Laboratory Data** | | | | | |
| **HbA1c, %, mean (SD)** | 8.3 (1.1) | 8.3 (1.1) | 8.4 (1.1) | 0.006 | 22 (0.2%) |
| **Fasting glucose, mg/dL, mean (SD)** | 175.2 (56.2) | 175.3 (56.2) | 174.9 (55.9) | 0.792 | 53 (0.5%) |
| **Total cholesterol, mg/dL, mean (SD)** | 183.3 (41.9) | 183.6 (41.7) | 181.8 (42.5) | 0.091 | 55 (0.5%) |
| **LDL cholesterol, mg/dL, mean (SD)** | 104.9 (33.9) | 105.1 (33.9) | 103.8 (34.1) | 0.132 | 55 (0.5%) |
| **HDL cholesterol, mg/dL, mean (SD)** | 41.9 (11.6) | 41.8 (11.5) | 42.0 (12.1) | 0.606 | 54 (0.5%) |
| **Triglycerides, mg/dL, median [IQR]** | 155.0 [106.0–229.0] | 155.0 [107.0–229.0] | 154.0 [105.0–221.0] | 0.232 | 55 (0.5%) |
| **Serum creatinine, mg/dL, mean (SD)** | 0.91 (0.23) | 0.90 (0.23) | 0.95 (0.25) | $<0.001$ | 54 (0.5%) |
| **eGFR (CKD-EPI 2021), mL/min/1.73 $m^2$, mean (SD)** | 85.8 (17.2) | 86.4 (17.0) | 82.9 (18.1) | $<0.001$ | 54 (0.5%) |
| **Urine albumin/creatinine, mg/g, median [IQR]** | 14.0 [7.0–47.0] | 14.0 [7.0–46.0] | 15.0 [7.0–52.0] | 0.080 | 433 (4.2%) |
| **Potassium, mmol/L, median [IQR]** | 4.4 [4.2–4.7] | 4.4 [4.2–4.7] | 4.5 [4.2–4.8] | 0.001 | 65 (0.6%) |
| **Drug History** | | | | | |
| **Any BP-lowering drug, n (%)** | 8582 (83.7%) | 7033 (83.2%) | 1549 (86.4%) | $<0.001$ | 0 (0.0%) |
| **ACEI/ARB, n (%)** | 7102 (69.5%) | 5802 (68.8%) | 1300 (72.8%) | $<0.001$ | 27 (0.3%) |
| **Beta-blocker, n (%)** | 3079 (30.1%) | 2456 (29.1%) | 623 (34.9%) | $<0.001$ | 27 (0.3%) |
| **Diuretic, n (%)** | 3752 (36.7%) | 2985 (35.4%) | 767 (42.9%) | $<0.001$ | 27 (0.3%) |
| **Calcium-channel blocker, n (%)** | 1962 (19.2%) | 1589 (18.8%) | 373 (20.9%) | 0.049 | 27 (0.3%) |
| **Statin, n (%)** | 6500 (63.7%) | 5339 (63.3%) | 1161 (65.2%) | 0.157 | 40 (0.4%) |
| **Aspirin, n (%)** | 5579 (54.7%) | 4651 (55.2%) | 928 (52.1%) | 0.018 | 48 (0.5%) |
| **Insulin, n (%)** | 3582 (34.9%) | 2864 (33.9%) | 718 (40.0%) | $<0.001$ | 0 (0.0%) |
| **Metformin, n (%)** | 6554 (63.9%) | 5487 (64.9%) | 1067 (59.5%) | $<0.001$ | 1 (0.0%) |
| **Thiazolidinedione, n (%)** | 2258 (22.0%) | 1877 (22.2%) | 381 (21.2%) | 0.398 | 1 (0.0%) |
| **Sulfonylurea, n (%)** | 5474 (53.4%) | 4566 (54.0%) | 908 (50.6%) | 0.011 | 1 (0.0%) |
| **Electrocardiogram** | | | | | |

*Continued on next page*

*Table S1(continued)*

| Characteristic | Total N=10,251 | Included N=8,458 | Excluded N=1,793 | P value | Missing, N (%) |
|---|---|---|---|---|---|
| **ECG heart rate, bpm, mean (SD)** | 69.5 (11.6) | 69.5 (11.5) | 69.6 (12.1) | 0.914 | 45 (0.4%) |
| **PR interval, ms, mean (SD)** | 167.3 (26.5) | 166.6 (25.4) | 171.0 (31.1) | <0.001 | 216 (2.1%) |
| **QRS duration, ms, mean (SD)** | 95.3 (17.7) | 94.8 (16.8) | 97.8 (21.6) | <0.001 | 47 (0.5%) |
| **QTc, ms, mean (SD)** | 421.1 (21.9) | 420.7 (21.0) | 425.5 (29.4) | <0.001 | 1024 (10.0%) |
| **QRS axis, degrees, median [IQR]** | 11.0 [−10.0–35.0] | 12.0 [−10.0–36.0] | 9.0 [−13.8–34.0] | 0.060 | 1020 (10.0%) |
| **Cornell voltage, mV, mean (SD)** | 1.47 (0.60) | 1.46 (0.59) | 1.53 (0.70) | 0.008 | 1020 (10.0%) |
| **LVH (Minnesota 3.x), n (%)** | 563 (6.9%) | 524 (6.9%) | 39 (6.5%) | 0.801 | 2067 (20.2%) |
| **Q waves (Minnesota 1.x), n (%)** | 1741 (19.8%) | 1548 (19.1%) | 193 (28.0%) | <0.001 | 1446 (14.1%) |
| **AF/flutter (Minnesota 8.3), n (%)** | 126 (1.4%) | 92 (1.1%) | 34 (4.5%) | <0.001 | 1079 (10.5%) |
| **Complete LBBB (Minnesota 7.1), n (%)** | 70 (0.7%) | 56 (0.7%) | 14 (0.9%) | 0.615 | 641 (6.3%) |
| **Complete RBBB (Minnesota 7.2), n (%)** | 349 (3.6%) | 312 (3.9%) | 37 (2.3%) | 0.001 | 641 (6.3%) |
| **Risk Scores and Comorbidity Subgroups** | | | | | |
| **PREVENT-HF 10-year risk, %, mean (SD)** | 12.7 (5.8) | 12.6 (5.8) | 13.4 (6.1) | <0.001 | 104 (1.0%) |
| **WATCH-DM score, points, mean (SD)** | 10.8 (3.2) | 10.6 (3.1) | 11.5 (3.6) | <0.001 | 150 (1.5%) |
| **WATCH-DM very low (≤7), n (%)** | 1345 (13.3%) | 1153 (13.8%) | 192 (11.1%) | <0.001 | 150 (1.5%) |
| **WATCH-DM low (8–9), n (%)** | 2571 (25.5%) | 2194 (26.2%) | 377 (21.8%) | | |
| **WATCH-DM average (10), n (%)** | 1327 (13.1%) | 1137 (13.6%) | 190 (11.0%) | | |
| **WATCH-DM high (11–13), n (%)** | 3021 (29.9%) | 2513 (30.0%) | 508 (29.4%) | | |
| **WATCH-DM very high (≥14), n (%)** | 1837 (18.2%) | 1374 (16.4%) | 463 (26.8%) | | |
| **Chronic kidney disease, n (%)** | 3737 (38.1%) | 2997 (37.1%) | 740 (42.8%) | <0.001 | 435 (4.2%) |
| **Obesity (BMI ≥30 kg/$m^2$), n (%)** | 6422 (62.7%) | 5273 (62.4%) | 1149 (64.2%) | 0.165 | 6 (0.1%) |
| **Outcome** | | | | | |
| **Incident HF during follow-up, n (%)** | 715 (7.0%) | 521 (6.2%) | 194 (10.8%) | <0.001 | 0 (0.0%) |

Values are mean (SD), median [IQR] or n (%). Excluded participants comprise those without a baseline ECG (n = 1,368), with a baseline ECG that failed ECG-Flow-HF quality control (n = 15), without recorded HF history (n = 1) and with HF at baseline (n = 409). Continuous variables were compared with Welch's t-test or the Mann–Whitney U test, and categorical variables with the $\chi^2$ test. For variables with more than two categories, a single P value is shown on the first row. Missing values are given for all randomized participants.

ACEI, angiotensin-converting enzyme inhibitor; AF, atrial fibrillation; ARB, angiotensin receptor blocker; BMI, body mass index; BP, blood pressure; CABG, coronary artery bypass grafting; CKD-EPI, Chronic Kidney Disease Epidemiology Collaboration; CVD, cardiovascular disease; ECG, electrocardiogram; eGFR, estimated glomerular filtration rate; HbA1c, glycated hemoglobin; HDL, high-density lipoprotein; HF, heart failure; IQR, interquartile range; LBBB, left bundle branch block; LDL, low-density lipoprotein; LVH, left ventricular hypertrophy; PCI, percutaneous coronary intervention; QTc, corrected QT interval; RBBB, right bundle branch block; SD, standard deviation; UACR, urine albumin-to-creatinine ratio.

**Table S2.** Characteristics and Outcomes by Availability of the Baseline ECG

| Characteristic | Without ECG at the baseline visit | Baseline ECG, HF at baseline | Included |
| --- | --- | --- | --- |
| n | 1,368 | 409 | 8,458 |
| Age, years | 62.9 (6.6) | 64.1 (7.5) | 62.7 (6.6) |
| Female, % | 38.5 | 38.1 | 38.6 |
| History of CVD, % | 35.5 | 72.9 | 33.3 |
| Diabetes duration, years | 11.3 (7.9) | 12.2 (8.4) | 10.7 (7.5) |
| BMI | 32.3 (5.4) | 33.4 (5.6) | 32.2 (5.4) |
| SBP | 136.6 (17.3) | 135.3 (20.5) | 136.4 (16.9) |
| eGFR | 84.0 (17.7) | 79.1 (19.0) | 86.4 (17.0) |
| HbA1c | 8.4 (1.1) | 8.4 (1.0) | 8.3 (1.1) |
| Insulin, % | 36.3 | 51.8 | 33.9 |
| WATCH-DM score | 10.8 (3.3) | 13.6 (3.7) | 10.6 (3.1) |
| PREVENT-HF 10-y risk, % | 12.9 (5.8) | 15.3 (6.5) | 12.6 (5.8) |
| no baseline HF (n) | 1,283 | 0 | 8,458 |
| incident HF (n) | 78 | 0 | 521 |
| 5-y HF, Aalen-Johansen % | 3.08 | - | 3.38 |
| 10-y HF, Aalen-Johansen % | 7.02 | - | 6.85 |
| deaths (any, %) | 18.9 | 40.3 | 18.1 |

Values are mean (SD) or percentages unless stated. Cumulative incidence of HF was estimated with the Aalen–Johansen method among participants without HF at baseline. The 15 participants whose baseline ECG failed quality control and the one participant without recorded HF history are not shown. CVD, cardiovascular disease; eGFR, estimated glomerular filtration rate; HF, heart failure; SBP, systolic blood pressure.

**Table S3.** Incident Heart Failure by Quartile of the ECG-Flow-HF Outputs

| Quartile | Output range | n | HF events | Incidence per 1,000 PY | Model 1 Unadjusted | Model 2 Age and sex | Model 3 PREVENT-HF components | Model 4 WATCH-DM components |
| --- | --- | --- | --- | --- | --- | --- | --- | --- |
| **A. Cause-specific Cox models, HR (95% CI)** | | | | | | | | |
| **ECG-Flow-HF 3-year output** | | | | | | | | |
| Q1 (lowest) | 0.005–0.024 | 2,115 | 26 | 1.41 | 1 (reference) | 1 (reference) | 1 (reference) | 1 (reference) |
| Q2 | 0.024–0.039 | 2,114 | 42 | 2.36 | 1.69 (1.04–2.76) | 1.65 (1.01–2.69) | 1.60 (0.98–2.63) | 1.56 (0.95–2.57) |
| Q3 | 0.039–0.065 | 2,114 | 138 | 8.13 | 5.87 (3.86–8.93) | 5.48 (3.60–8.34) | 5.17 (3.37–7.95) | 4.71 (3.06–7.24) |
| Q4 (highest) | 0.065–0.261 | 2,115 | 315 | 20.38 | 14.80 (9.92–22.09) | 13.41 (8.97–20.04) | 12.13 (8.02–18.34) | 9.75 (6.41–14.84) |
| *P for trend* | | | | | $<0.001$ | $<0.001$ | $<0.001$ | $<0.001$ |
| **ECG-Flow-HF 5-year output** | | | | | | | | |
| Q1 (lowest) | 0.014–0.082 | 2,115 | 23 | 1.25 | 1 (reference) | 1 (reference) | 1 (reference) | 1 (reference) |
| Q2 | 0.082–0.133 | 2,114 | 49 | 2.76 | 2.24 (1.36–3.68) | 2.19 (1.33–3.59) | 2.14 (1.29–3.54) | 2.07 (1.25–3.43) |
| Q3 | 0.133–0.208 | 2,114 | 124 | 7.27 | 5.94 (3.80–9.27) | 5.56 (3.56–8.69) | 5.29 (3.35–8.36) | 4.84 (3.07–7.65) |
| Q4 (highest) | 0.208–0.608 | 2,115 | 325 | 21.15 | 17.40 (11.40–26.57) | 15.64 (10.23–23.93) | 14.24 (9.19–22.08) | 11.40 (7.31–17.78) |
| *P for trend* | | | | | $<0.001$ | $<0.001$ | $<0.001$ | $<0.001$ |
| **ECG-Flow-HF 10-year output** | | | | | | | | |
| Q1 (lowest) | 0.077–0.367 | 2,115 | 22 | 1.20 | 1 (reference) | 1 (reference) | 1 (reference) | 1 (reference) |
| Q2 | 0.367–0.511 | 2,114 | 50 | 2.82 | 2.38 (1.44–3.93) | 2.31 (1.40–3.81) | 2.21 (1.32–3.68) | 2.15 (1.29–3.59) |
| Q3 | 0.511–0.656 | 2,114 | 122 | 7.11 | 6.04 (3.83–9.51) | 5.64 (3.58–8.89) | 5.42 (3.40–8.63) | 4.92 (3.08–7.84) |
| Q4 (highest) | 0.657–0.966 | 2,115 | 327 | 21.31 | 18.27 (11.86–28.14) | 16.23 (10.51–25.06) | 14.81 (9.45–23.19) | 11.76 (7.46–18.54) |
| *P for trend* | | | | | $<0.001$ | $<0.001$ | $<0.001$ | $<0.001$ |
| **B. Fine–Gray subdistribution hazard models, HR (95% CI)** | | | | | | | | |
| **ECG-Flow-HF 3-year output** | | | | | | | | |
| Q1 (lowest) | 0.005–0.024 | 2,115 | 26 | 1.41 | 1 (reference) | 1 (reference) | 1 (reference) | 1 (reference) |
| Q2 | 0.024–0.039 | 2,114 | 42 | 2.36 | 1.65 (1.02–2.69) | 1.61 (0.99–2.62) | 1.58 (0.96–2.59) | 1.53 (0.93–2.51) |
| Q3 | 0.039–0.065 | 2,114 | 138 | 8.13 | 5.63 (3.71–8.53) | 5.28 (3.48–8.02) | 5.00 (3.26–7.66) | 4.55 (2.97–6.97) |
| Q4 (highest) | 0.065–0.261 | 2,115 | 315 | 20.38 | 13.44 (9.03–20.01) | 12.24 (8.19–18.29) | 11.16 (7.35–16.94) | 8.99 (5.89–13.72) |
| *P for trend* | | | | | $<0.001$ | $<0.001$ | $<0.001$ | $<0.001$ |
| **ECG-Flow-HF 5-year output** | | | | | | | | |
| Q1 (lowest) | 0.014–0.082 | 2,115 | 23 | 1.25 | 1 (reference) | 1 (reference) | 1 (reference) | 1 (reference) |
| Q2 | 0.082–0.133 | 2,114 | 49 | 2.76 | 2.18 (1.33–3.57) | 2.13 (1.30–3.49) | 2.09 (1.26–3.45) | 2.02 (1.22–3.34) |
| Q3 | 0.133–0.208 | 2,114 | 124 | 7.27 | 5.70 (3.66–8.86) | 5.37 (3.45–8.37) | 5.12 (3.25–8.07) | 4.70 (2.98–7.40) |
| Q4 (highest) | 0.208–0.608 | 2,115 | 325 | 21.15 | 15.71 (10.32–23.92) | 14.23 (9.29–21.79) | 13.04 (8.38–20.31) | 10.47 (6.68–16.39) |
| *P for trend* | | | | | $<0.001$ | $<0.001$ | $<0.001$ | $<0.001$ |
| **ECG-Flow-HF 10-year output** | | | | | | | | |

*Continued on next page*

*Table S3(continued)*

| Quartile | Output range | n | HF events | Incidence per 1,000 PY | Model 1 Unadjusted | Model 2 Age and sex | Model 3 PREVENT-HF components | Model 4 WATCH-DM components |
|---|---|---|---|---|---|---|---|---|
| Q1 (lowest) | 0.077–0.367 | 2,115 | 22 | 1.20 | 1 (reference) | 1 (reference) | 1 (reference) | 1 (reference) |
| Q2 | 0.367–0.511 | 2,114 | 50 | 2.82 | 2.32 (1.41–3.83) | 2.26 (1.37–3.72) | 2.16 (1.30–3.61) | 2.10 (1.26–3.51) |
| Q3 | 0.511–0.656 | 2,114 | 122 | 7.11 | 5.79 (3.69–9.10) | 5.46 (3.47–8.59) | 5.24 (3.29–8.35) | 4.78 (3.00–7.63) |
| Q4 (highest) | 0.657–0.966 | 2,115 | 327 | 21.31 | 16.48 (10.73–25.32) | 14.82 (9.58–22.94) | 13.59 (8.63–21.40) | 10.82 (6.82–17.17) |
| *P for trend* | | | | | $<0.001$ | $<0.001$ | $<0.001$ | $<0.001$ |

HRs compare each quartile with the lowest quartile (Q1) of the corresponding ECG-Flow-HF output. Incidence is per 1,000 person-years. In cause-specific Cox models, deaths without HF were censored; in Fine–Gray models, deaths without HF were treated as a competing event. Model 3 was adjusted for the PREVENT-HF components (age, sex, systolic blood pressure, body mass index, eGFR, current smoking and blood-pressure-lowering medication) and Model 4 for the WATCH-DM components (age, body mass index, systolic and diastolic blood pressure, fasting plasma glucose, serum creatinine, HDL cholesterol, QRS duration, prior myocardial infarction and prior coronary artery bypass grafting). Models 1–2 included 8,458 participants (521 events), Model 3, 8,373 (516 events) and Model 4 8,371 (516 events).

CI, confidence interval; eGFR, estimated glomerular filtration rate; HDL, high-density lipoprotein; HF, heart failure; HR, hazard ratio; PY, person-years; Q, quartile.

**Table S4.** Linearity of the Association on the Probability and Complementary Log–Log Scales

| Output | Scale | HR per SD, age and sex adjusted (95% CI) | P for non-linearity | P for proportional hazards |
| --- | --- | --- | --- | --- |
| ECG-Flow-HF (5-year output) | raw output (probability) | 2.24 (2.10–2.39) | $<0.001$ | $<0.001$ |
| ECG-Flow-HF (5-year output) | $\ln(-\ln(1 - \text{output}))$ | 3.23 (2.90–3.60) | 0.717 | $<0.001$ |
| ECG-Flow-HF (10-year output) | raw output (probability) | 3.10 (2.78–3.45) | 0.902 | $<0.001$ |
| ECG-Flow-HF (10-year output) | $\ln(-\ln(1 - \text{output}))$ | 3.32 (2.96–3.72) | 0.749 | $<0.001$ |

P for non-linearity is from a restricted cubic spline with four knots. On the complementary log–log scale the crude HR per SD of the 5-year output was 4.52 (95% CI 3.69–5.52) in years 0–3, 3.27 (2.69–3.99) in years 3–6 and 2.79 (2.37–3.30) thereafter. HR, hazard ratio.

**Table S5.** Hazard Ratios by Period of Follow-up

| Output | Adjustment | Period, years | HF events | HR per SD (95% CI) | P for heterogeneity |
|---|---|---|---|---|---|
| **ECG-Flow-HF (10-year output)** | **crude** | 0–3 | 169 | 4.33 (3.52–5.32) | 0.002 |
| **ECG-Flow-HF (10-year output)** | **crude** | 3–6 | 151 | 3.16 (2.60–3.84) | |
| **ECG-Flow-HF (10-year output)** | **crude** | 6-end | 201 | 2.71 (2.30–3.18) | |
| **ECG-Flow-HF (10-year output)** | **WATCH-DM components** | 0–3 | 168 | 3.58 (2.89–4.42) | 0.006 |
| **ECG-Flow-HF (10-year output)** | **WATCH-DM components** | 3–6 | 149 | 2.62 (2.14–3.20) | |
| **ECG-Flow-HF (10-year output)** | **WATCH-DM components** | 6-end | 199 | 2.37 (2.00–2.80) | |
| **ECG-Flow-HF (5-year output)** | **crude** | 0–3 | 169 | 2.57 (2.31–2.86) | 0.057 |
| **ECG-Flow-HF (5-year output)** | **crude** | 3–6 | 151 | 2.20 (1.95–2.47) | |
| **ECG-Flow-HF (5-year output)** | **crude** | 6-end | 201 | 2.18 (1.96–2.42) | |
| **ECG-Flow-HF (5-year output)** | **WATCH-DM components** | 0–3 | 168 | 2.29 (2.04–2.56) | 0.074 |
| **ECG-Flow-HF (5-year output)** | **WATCH-DM components** | 3–6 | 149 | 1.93 (1.70–2.19) | |
| **ECG-Flow-HF (5-year output)** | **WATCH-DM components** | 6-end | 199 | 1.97 (1.76–2.21) | |

Schoenfeld residual tests (log time): ECG-Flow-HF 3-year output $P=0.002$, 5-year output $P<0.001$, 10-year output $P<0.001$; WATCH-DM $P=0.66$; PREVENT-HF $P=0.47$. HF, heart failure; HR, hazard ratio.

**Table S6.** Association of ECG-Flow-HF with Incident Heart Failure After Stratification by Treatment Arm

| Output | Model | n | HF events | HR per SD (95% CI) | P value |
|---|---|---|---|---|---|
| ECG-Flow-HF (10-year output) | Crude, stratified by arm | 8,458 | 521 | 3.29 (2.95–3.66) | <0.001 |
| ECG-Flow-HF (10-year output) | Age and sex, stratified by arm | 8,458 | 521 | 3.13 (2.81–3.49) | <0.001 |
| ECG-Flow-HF (10-year output) | WATCH-DM components, stratified by arm | 8,371 | 516 | 2.79 (2.48–3.14) | <0.001 |
| ECG-Flow-HF (10-year output) | WATCH-DM components + TZD + insulin, stratified by arm | 8,370 | 516 | 2.77 (2.46–3.12) | <0.001 |
| ECG-Flow-HF (10-year output) | WATCH-DM components + TZD + insulin, unstratified (reference) | 8,370 | 516 | 2.73 (2.43–3.07) | <0.001 |
| ECG-Flow-HF (5-year output) | Crude, stratified by arm | 8,458 | 521 | 2.35 (2.20–2.50) | <0.001 |
| ECG-Flow-HF (5-year output) | Age and sex, stratified by arm | 8,458 | 521 | 2.27 (2.13–2.42) | <0.001 |
| ECG-Flow-HF (5-year output) | WATCH-DM components, stratified by arm | 8,371 | 516 | 2.09 (1.94–2.26) | <0.001 |
| ECG-Flow-HF (5-year output) | WATCH-DM components + TZD + insulin, stratified by arm | 8,370 | 516 | 2.08 (1.93–2.24) | <0.001 |
| ECG-Flow-HF (5-year output) | WATCH-DM components + TZD + insulin, unstratified (reference) | 8,370 | 516 | 2.05 (1.90–2.21) | <0.001 |

Cause-specific Cox models stratified by factorial treatment arm. Within treatment arms the C-index was 0.795 for ECG-Flow-HF (10-year output), 0.710 for WATCH-DM and 0.661 for PREVENT-HF. HF, heart failure; HR, hazard ratio; TZD, thiazolidinedione.

**Table S7.** Association of the ECG-Flow-HF 5-Year Output with Incident Heart Failure Across Subgroups

| Subgroup | n | HF events | HR per SD (95% CI) | P value | P for interaction |
|---|---|---|---|---|---|
| **Age** | | | | | |
| Age <65 years | 5,629 | 273 | 2.46 (2.26–2.68) | <0.001 | 0.001 |
| Age ≥65 years | 2,829 | 248 | 2.00 (1.82–2.20) | <0.001 | |
| **Sex** | | | | | |
| Female | 3,266 | 165 | 2.22 (1.97–2.50) | <0.001 | 0.990 |
| Male | 5,192 | 356 | 2.25 (2.08–2.43) | <0.001 | |
| **Race/ethnicity** | | | | | |
| Black | 1,556 | 97 | 2.33 (1.99–2.73) | <0.001 | 0.754 |
| Hispanic | 634 | 26 | 2.45 (1.88–3.19) | <0.001 | |
| Other | 945 | 37 | 2.43 (1.90–3.10) | <0.001 | |
| White | 5,323 | 361 | 2.16 (2.00–2.34) | <0.001 | |
| **Glycaemia arm** | | | | | |
| Intensive glycaemia | 4,205 | 249 | 2.19 (1.99–2.40) | <0.001 | 0.596 |
| Standard glycaemia | 4,253 | 272 | 2.31 (2.10–2.53) | <0.001 | |
| **BP or lipid trial arm** | | | | | |
| BP trial: intensive | 1,905 | 105 | 2.04 (1.76–2.36) | <0.001 | 0.109 |
| BP trial: standard | 1,956 | 115 | 2.25 (1.95–2.60) | <0.001 | |
| Lipid trial: fibrate | 2,302 | 146 | 2.24 (1.99–2.52) | <0.001 | |
| Lipid trial: placebo | 2,295 | 155 | 2.46 (2.17–2.79) | <0.001 | |
| **Chronic kidney disease** | | | | | |
| CKD (eGFR <60 or UACR ≥30) | 2,997 | 314 | 1.95 (1.78–2.13) | <0.001 | <0.001 |
| No CKD | 5,092 | 194 | 2.47 (2.22–2.74) | <0.001 | |
| **Obesity** | | | | | |
| No obesity (BMI <30 $kg/m^2$) | 3,181 | 160 | 2.33 (2.06–2.62) | <0.001 | 0.476 |
| Obesity (BMI ≥30 $kg/m^2$) | 5,273 | 361 | 2.17 (2.01–2.35) | <0.001 | |
| **AF or flutter on baseline ECG** | | | | | |
| AF/flutter | 92 | 17 | 1.47 (0.90–2.41) | 0.123 | 0.055 |
| No AF/flutter | 8,316 | 499 | 2.29 (2.14–2.44) | <0.001 | |

HRs are per 1-SD increase in the ECG-Flow-HF 5-year output, from cause-specific Cox models adjusted for age and sex. P for interaction was obtained from likelihood-ratio tests of the interaction between the ECG-Flow-HF output and the subgroup variable. After Holm correction for the eight interaction tests, the interactions with chronic kidney disease and age remained significant (adjusted $P<0.01$); subgroup analyses were exploratory. Chronic kidney disease was defined as eGFR <60 mL/min/1.73 $m^2$ or UACR ≥30 mg/g; AF or flutter was identified on the baseline ECG (Minnesota code 8.3).

AF, atrial fibrillation; BMI, body mass index; BP, blood pressure; CKD, chronic kidney disease; eGFR, estimated glomerular filtration rate; HF, heart failure; HR, hazard ratio; SD, standard deviation; UACR, urine albumin-to-creatinine ratio.

**Table S8.** Discrimination of ECG-Flow-HF, WATCH-DM, PREVENT-HF and Combined Models

| Model | AUC (95% CI) | AUPRC (95% CI) | $\Delta$AUC (95% CI) | P value | $\Delta$AUPRC (95% CI) | P value |
|---|---|---|---|---|---|---|
| **3-year HF (168 cases; weighted cumulative incidence 2.1%)** | | | | | | |
| ECG-Flow-HF (3-year output) | 0.825 (0.795–0.854) | 0.112 (0.084–0.155) | | | | |
| *vs WATCH-DM* | | | +0.126 (+0.082 to +0.170) | <0.001 | +0.059 (+0.026 to +0.100) | 0.003 |
| *vs PREVENT-HF* | | | +0.166 (+0.112 to +0.218) | <0.001 | +0.068 (+0.039 to +0.110) | <0.001 |
| WATCH-DM | 0.700 (0.660–0.740) | 0.053 (0.039–0.078) | | | | |
| PREVENT-HF | 0.660 (0.614–0.703) | 0.044 (0.034–0.062) | | | | |
| WATCH-DM + ECG-Flow-HF (vs WATCH-DM) | 0.833 (0.803–0.862) | 0.110 (0.084–0.149) | +0.134 (+0.102 to +0.168) | <0.001 | +0.056 (+0.033 to +0.087) | 0.002 |
| PREVENT-HF + ECG-Flow-HF (vs PREVENT-HF) | 0.834 (0.806–0.861) | 0.107 (0.083–0.146) | +0.175 (+0.133 to +0.217) | <0.001 | +0.064 (+0.039 to +0.098) | <0.001 |
| **5-year HF (275 cases; weighted cumulative incidence 3.4%)** | | | | | | |
| ECG-Flow-HF (5-year output) | 0.818 (0.795–0.841) | 0.146 (0.119–0.182) | | | | |
| *vs WATCH-DM* | | | +0.098 (+0.066 to +0.132) | <0.001 | +0.064 (+0.035 to +0.097) | <0.001 |
| *vs PREVENT-HF* | | | +0.163 (+0.123 to +0.203) | <0.001 | +0.079 (+0.050 to +0.112) | <0.001 |
| WATCH-DM | 0.721 (0.691–0.749) | 0.082 (0.067–0.104) | | | | |
| PREVENT-HF | 0.655 (0.622–0.688) | 0.066 (0.054–0.085) | | | | |
| WATCH-DM + ECG-Flow-HF (vs WATCH-DM) | 0.832 (0.810–0.853) | 0.150 (0.124–0.185) | +0.111 (+0.086 to +0.137) | <0.001 | +0.069 (+0.045 to +0.096) | <0.001 |
| PREVENT-HF + ECG-Flow-HF (vs PREVENT-HF) | 0.826 (0.804–0.847) | 0.146 (0.119–0.181) | +0.171 (+0.138 to +0.203) | <0.001 | +0.080 (+0.053 to +0.111) | <0.001 |
| **10-year HF (481 cases; weighted cumulative incidence 6.8%)** | | | | | | |
| ECG-Flow-HF (10-year output) | 0.787 (0.765–0.808) | 0.235 (0.202–0.279) | | | | |
| *vs WATCH-DM* | | | +0.091 (+0.061 to +0.121) | <0.001 | +0.084 (+0.050 to +0.124) | <0.001 |
| *vs PREVENT-HF* | | | +0.134 (+0.101 to +0.168) | <0.001 | +0.109 (+0.072 to +0.151) | <0.001 |
| WATCH-DM | 0.696 (0.669–0.723) | 0.151 (0.130–0.180) | | | | |
| PREVENT-HF | 0.652 (0.625–0.680) | 0.126 (0.109–0.150) | | | | |
| WATCH-DM + ECG-Flow-HF (vs WATCH-DM) | 0.798 (0.776–0.818) | 0.235 (0.203–0.274) | +0.102 (+0.077 to +0.126) | <0.001 | +0.084 (+0.058 to +0.112) | <0.001 |
| PREVENT-HF + ECG-Flow-HF (vs PREVENT-HF) | 0.793 (0.771–0.813) | 0.233 (0.201–0.275) | +0.140 (+0.112 to +0.170) | <0.001 | +0.107 (+0.076 to +0.142) | <0.001 |
| **Whole follow-up, Harrell's C-index (95% CI)** | | | | | | |

*Continued on next page*

*Table S8(continued)*

| Model | AUC (95% CI) | AUPRC (95% CI) | $\Delta$AUC (95% CI) | P value | $\Delta$AUPRC (95% CI) | P value |
|---|---|---|---|---|---|---|
| ECG-Flow-HF (10-year output) | 0.794 (0.775–0.811) | | | | | |
| WATCH-DM | 0.710 (0.687–0.733) | | | | | |
| PREVENT-HF | 0.659 (0.635–0.684) | | | | | |
| WATCH-DM + ECG-Flow-HF | 0.806 (0.789–0.823) | | | | | |
| PREVENT-HF + ECG-Flow-HF | 0.800 (0.783–0.817) | | | | | |

Analyses include the 8,371 participants with complete PREVENT-HF and WATCH-DM inputs. At each horizon, the horizon-matched ECG-Flow-HF output was used. Time-dependent AUC and AUPRC were estimated with a cumulative/dynamic approach and inverse-probability-of-censoring weights, with deaths without HF counted as controls; the AUPRC of a no-skill model equals the weighted cumulative incidence shown for each horizon. Combined models added the ECG-Flow-HF output to the benchmark in a Cox model with five-fold cross-fitting and were compared only with their own benchmark. Differences ($\Delta$) and two-sided P values were obtained from 2,000 paired bootstrap resamples (smallest attainable P value 0.001). Results at 8 years and comparisons of the combined models with ECG-Flow-HF alone are in Table S9. Because WATCH-DM was derived in part from ACCORD participants, its performance in this cohort is likely to be optimistic.

AUC, area under the receiver operating characteristic curve; AUPRC, area under the precision–recall curve; CI, confidence interval; HF, heart failure.

**Table S9.** Paired Comparisons of Discrimination at 3, 5, 8 and 10 Years, Including Combined Models Against ECG-Flow-HF Alone

| Horizon, years | Model | Compared with | $\Delta$AUC (95% CI) | P value | $\Delta$AUPRC (95% CI) | P value |
|---|---|---|---|---|---|---|
| 3 | ECG-Flow-HF (10-year output) | WATCH-DM | +0.125 (+0.084 to +0.169) | <0.001 | +0.044 (+0.016 to +0.076) | 0.006 |
| 3 | ECG-Flow-HF (10-year output) | PREVENT-HF | +0.165 (+0.114 to +0.217) | <0.001 | +0.053 (+0.029 to +0.086) | <0.001 |
| 3 | WATCH-DM + ECG-Flow-HF (10-year output) | WATCH-DM | +0.131 (+0.097 to +0.167) | <0.001 | +0.045 (+0.025 to +0.069) | <0.001 |
| 3 | PREVENT-HF + ECG-Flow-HF (10-year output) | PREVENT-HF | +0.170 (+0.126 to +0.213) | <0.001 | +0.051 (+0.030 to +0.078) | <0.001 |
| 3 | WATCH-DM + ECG-Flow-HF (10-year output) | ECG-Flow-HF (10-year output) | +0.006 (−0.004 to +0.015) | 0.34 | +0.001 (−0.018 to +0.020) | 0.91 |
| 3 | PREVENT-HF + ECG-Flow-HF (10-year output) | ECG-Flow-HF (10-year output) | +0.004 (−0.004 to +0.013) | 0.41 | −0.003 (−0.019 to +0.014) | 0.62 |
| 5 | ECG-Flow-HF (10-year output) | WATCH-DM | +0.095 (+0.064 to +0.128) | <0.001 | +0.052 (+0.025 to +0.081) | <0.001 |
| 5 | ECG-Flow-HF (10-year output) | PREVENT-HF | +0.161 (+0.122 to +0.200) | <0.001 | +0.067 (+0.041 to +0.096) | <0.001 |
| 5 | WATCH-DM + ECG-Flow-HF (10-year output) | WATCH-DM | +0.107 (+0.082 to +0.132) | <0.001 | +0.055 (+0.034 to +0.076) | <0.001 |
| 5 | PREVENT-HF + ECG-Flow-HF (10-year output) | PREVENT-HF | +0.165 (+0.132 to +0.199) | <0.001 | +0.067 (+0.042 to +0.091) | <0.001 |
| 5 | WATCH-DM + ECG-Flow-HF (10-year output) | ECG-Flow-HF (10-year output) | +0.011 (+0.003 to +0.020) | 0.002 | +0.003 (−0.013 to +0.017) | 0.92 |
| 5 | PREVENT-HF + ECG-Flow-HF (10-year output) | ECG-Flow-HF (10-year output) | +0.004 (−0.002 to +0.011) | 0.29 | −0.001 (−0.015 to +0.011) | 0.58 |
| 8 | ECG-Flow-HF (10-year output) | WATCH-DM | +0.083 (+0.054 to +0.113) | <0.001 | +0.069 (+0.037 to +0.106) | <0.001 |
| 8 | ECG-Flow-HF (10-year output) | PREVENT-HF | +0.138 (+0.106 to +0.171) | <0.001 | +0.097 (+0.064 to +0.134) | <0.001 |
| 8 | WATCH-DM + ECG-Flow-HF (10-year output) | WATCH-DM | +0.097 (+0.073 to +0.120) | <0.001 | +0.071 (+0.045 to +0.095) | <0.001 |
| 8 | PREVENT-HF + ECG-Flow-HF (10-year output) | PREVENT-HF | +0.144 (+0.117 to +0.173) | <0.001 | +0.094 (+0.062 to +0.123) | <0.001 |
| 8 | WATCH-DM + ECG-Flow-HF (10-year output) | ECG-Flow-HF (10-year output) | +0.013 (+0.006 to +0.021) | <0.001 | +0.003 (−0.022 to +0.018) | 0.87 |
| 8 | PREVENT-HF + ECG-Flow-HF (10-year output) | ECG-Flow-HF (10-year output) | +0.007 (+0.001 to +0.013) | 0.03 | −0.003 (−0.025 to +0.007) | 0.28 |
| 10 | ECG-Flow-HF (10-year output) | WATCH-DM | +0.091 (+0.061 to +0.121) | <0.001 | +0.084 (+0.050 to +0.124) | <0.001 |
| 10 | ECG-Flow-HF (10-year output) | PREVENT-HF | +0.134 (+0.101 to +0.168) | <0.001 | +0.109 (+0.072 to +0.151) | <0.001 |
| 10 | WATCH-DM + ECG-Flow-HF (10-year output) | WATCH-DM | +0.102 (+0.078 to +0.126) | <0.001 | +0.084 (+0.057 to +0.114) | <0.001 |
| 10 | PREVENT-HF + ECG-Flow-HF (10-year output) | PREVENT-HF | +0.140 (+0.112 to +0.170) | <0.001 | +0.107 (+0.071 to +0.143) | <0.001 |

*Continued on next page*

*Table S9(continued)*

| Horizon, years | Model | Compared with | $\Delta$AUC (95% CI) | P value | $\Delta$AUPRC (95% CI) | P value |
|---|---|---|---|---|---|---|
| 10 | WATCH-DM + ECG-Flow-HF (10-year output) | ECG-Flow-HF (10-year output) | +0.011 (+0.004 to +0.018) | <0.001 | +0.000 (−0.024 to +0.020) | 0.83 |
| 10 | PREVENT-HF + ECG-Flow-HF (10-year output) | ECG-Flow-HF (10-year output) | +0.006 (−0.001 to +0.013) | 0.08 | −0.002 (−0.024 to +0.012) | 0.51 |

All comparisons in this table use the ECG-Flow-HF output. Differences and P values are from 2,000 paired bootstrap resamples (smallest attainable P value 0.001); combined models were refitted in each resample

AUC, area under the receiver operating characteristic curve; AUPRC, area under the precision–recall curve.

**Table S10.** Discrimination for 5-Year Heart Failure Across Subgroups

| Subgroup | n | HF cases by 5 years | ECG-Flow-HF | WATCH-DM | PREVENT-HF |
| --- | --- | --- | --- | --- | --- |
| **A. AUC (95% CI)** | | | | | |
| **Age** | | | | | |
| Age <65 years | 5,567 | 147 | 0.833 (0.804–0.862) | 0.736 (0.698–0.770) | 0.629 (0.584–0.678) |
| Age ≥65 years | 2,804 | 128 | 0.785 (0.743–0.818) | 0.673 (0.620–0.715) | 0.634 (0.581–0.679) |
| **Sex** | | | | | |
| Female | 3,230 | 83 | 0.806 (0.763–0.843) | 0.717 (0.662–0.766) | 0.673 (0.619–0.728) |
| Male | 5,141 | 192 | 0.822 (0.795–0.849) | 0.715 (0.682–0.747) | 0.641 (0.605–0.682) |
| **Race/ethnicity** | | | | | |
| Black | 1,535 | 55 | 0.815 (0.769–0.860) | 0.674 (0.600–0.741) | 0.623 (0.552–0.693) |
| Hispanic | 625 | 13 | 0.940 (0.890–0.976) | 0.809 (0.702–0.899) | 0.566 (0.357–0.725) |
| Other | 930 | 18 | 0.836 (0.717–0.939) | 0.792 (0.708–0.876) | 0.680 (0.539–0.807) |
| White | 5,281 | 189 | 0.801 (0.770–0.830) | 0.714 (0.680–0.752) | 0.659 (0.620–0.700) |
| **Glycaemia arm** | | | | | |
| Intensive glycaemia | 4,164 | 148 | 0.795 (0.762–0.828) | 0.719 (0.682–0.754) | 0.631 (0.581–0.680) |
| Standard glycaemia | 4,207 | 127 | 0.844 (0.811–0.873) | 0.723 (0.685–0.765) | 0.683 (0.638–0.729) |
| **BP or lipid trial arm** | | | | | |
| BP trial: intensive | 1,897 | 51 | 0.774 (0.709–0.835) | 0.692 (0.624–0.764) | 0.596 (0.524–0.678) |
| BP trial: standard | 1,945 | 62 | 0.823 (0.779–0.866) | 0.731 (0.663–0.796) | 0.667 (0.595–0.735) |
| Lipid trial: fibrate | 2,272 | 72 | 0.818 (0.775–0.865) | 0.722 (0.664–0.777) | 0.659 (0.587–0.726) |
| Lipid trial: placebo | 2,257 | 90 | 0.840 (0.801–0.876) | 0.725 (0.676–0.774) | 0.678 (0.622–0.734) |
| **Chronic kidney disease** | | | | | |
| CKD (eGFR <60 or UACR ≥30) | 2,968 | 186 | 0.764 (0.724–0.800) | 0.662 (0.625–0.700) | 0.592 (0.544–0.634) |
| No CKD | 5,067 | 82 | 0.845 (0.805–0.878) | 0.732 (0.679–0.783) | 0.653 (0.588–0.710) |
| **Obesity** | | | | | |
| No obesity (BMI <30 kg/m$^2$) | 3,149 | 88 | 0.838 (0.796–0.874) | 0.722 (0.674–0.771) | 0.605 (0.542–0.666) |
| Obesity (BMI ≥30 kg/m$^2$) | 5,222 | 187 | 0.806 (0.777–0.836) | 0.717 (0.682–0.754) | 0.673 (0.634–0.711) |
| **AF or flutter on baseline ECG** | | | | | |
| AF/flutter | 90 | 9 | 0.698 (0.548–0.840) | 0.591 (0.373–0.798) | 0.498 (0.291–0.691) |
| No AF/flutter | 8,231 | 263 | 0.819 (0.795–0.844) | 0.721 (0.693–0.749) | 0.654 (0.621–0.685) |
| **B. AUPRC (95% CI)** | | | | | |
| **Age** | | | | | |
| Age <65 years | 5,567 | 147 | 0.142 (0.112–0.199) | 0.066 (0.052–0.085) | 0.054 (0.040–0.080) |
| Age ≥65 years | 2,804 | 128 | 0.154 (0.115–0.211) | 0.102 (0.073–0.147) | 0.080 (0.060–0.110) |
| **Sex** | | | | | |
| Female | 3,230 | 83 | 0.117 (0.082–0.184) | 0.112 (0.059–0.179) | 0.057 (0.040–0.091) |

*Continued on next page*

*Table S10(continued)*

| Subgroup | n | HF cases by 5 years | ECG-Flow-HF | WATCH-DM | PREVENT-HF |
|---|---|---|---|---|---|
| Male | 5,141 | 192 | 0.162 (0.128–0.206) | 0.082 (0.066–0.107) | 0.072 (0.056–0.100) |
| **Race/ethnicity** | | | | | |
| Black | 1,535 | 55 | 0.156 (0.105–0.262) | 0.110 (0.061–0.188) | 0.073 (0.046–0.135) |
| Hispanic | 625 | 13 | 0.234 (0.119–0.444) | 0.077 (0.033–0.176) | 0.034 (0.014–0.078) |
| Other | 930 | 18 | 0.238 (0.091–0.439) | 0.069 (0.033–0.152) | 0.052 (0.025–0.134) |
| White | 5,281 | 189 | 0.141 (0.111–0.182) | 0.084 (0.065–0.113) | 0.073 (0.057–0.100) |
| **Glycaemia arm** | | | | | |
| Intensive glycaemia | 4,164 | 148 | 0.138 (0.103–0.193) | 0.086 (0.065–0.122) | 0.068 (0.050–0.098) |
| Standard glycaemia | 4,207 | 127 | 0.159 (0.118–0.223) | 0.084 (0.058–0.120) | 0.068 (0.051–0.099) |
| **BP or lipid trial arm** | | | | | |
| BP trial: intensive | 1,897 | 51 | 0.124 (0.073–0.222) | 0.064 (0.041–0.119) | 0.044 (0.030–0.078) |
| BP trial: standard | 1,945 | 62 | 0.150 (0.100–0.244) | 0.103 (0.063–0.175) | 0.068 (0.045–0.120) |
| Lipid trial: fibrate | 2,272 | 72 | 0.135 (0.095–0.214) | 0.075 (0.053–0.110) | 0.066 (0.045–0.112) |
| Lipid trial: placebo | 2,257 | 90 | 0.197 (0.149–0.288) | 0.113 (0.075–0.172) | 0.097 (0.069–0.153) |
| **Chronic kidney disease** | | | | | |
| CKD (eGFR $<60$ or UACR $\geq 30$) | 2,968 | 186 | 0.178 (0.143–0.228) | 0.117 (0.096–0.155) | 0.090 (0.071–0.114) |
| No CKD | 5,067 | 82 | 0.115 (0.076–0.183) | 0.042 (0.030–0.072) | 0.041 (0.022–0.081) |
| **Obesity** | | | | | |
| No obesity (BMI $<30$ kg/$m^2$) | 3,149 | 88 | 0.145 (0.108–0.209) | 0.069 (0.050–0.105) | 0.051 (0.035–0.087) |
| Obesity (BMI $\geq 30$ kg/$m^2$) | 5,222 | 187 | 0.148 (0.116–0.191) | 0.090 (0.071–0.125) | 0.074 (0.058–0.100) |
| **AF or flutter on baseline ECG** | | | | | |
| AF/flutter | 90 | 9 | 0.179 (0.095–0.358) | 0.189 (0.070–0.459) | 0.150 (0.061–0.423) |
| No AF/flutter | 8,231 | 263 | 0.148 (0.122–0.184) | 0.080 (0.064–0.106) | 0.065 (0.051–0.085) |

Time-dependent AUC and AUPRC for HF within 5 years using the ECG-Flow-HF 5-year output, the WATCH-DM score and the PREVENT-HF 10-year risk, estimated with inverse-probability-of-censoring weights in participants with complete PREVENT-HF and WATCH-DM inputs. Confidence intervals were obtained from 500 bootstrap resamples. Estimates in small subgroups are imprecise: there were only nine HF events by 5 years among participants with AF or flutter and 13 among Hispanic participants.

AF, atrial fibrillation; AUC, area under the receiver operating characteristic curve; AUPRC, area under the precision–recall curve; BMI, body mass index; BP, blood pressure; CI, confidence interval; CKD, chronic kidney disease; eGFR, estimated glomerular filtration rate; HF, heart failure; UACR, urine albumin-to-creatinine ratio.

**Table S11.** Sensitivity Analyses of Discrimination for Heart Failure by 5 Years

| Analysis | ECG-Flow-HF output | n | HF cases | ECG-Flow-HF AUC (95% CI) | WATCH-DM AUC (95% CI) |
| --- | --- | --- | --- | --- | --- |
| Main analysis | 5-year | 8,371 | 275 | 0.818 (0.795–0.841) | 0.721 (0.691–0.749) |
| Main analysis | 10-year | 8,371 | 275 | 0.816 (0.792–0.838) | 0.721 (0.691–0.749) |
| Events in the randomized phase only | 5-year | 8,371 | 266 | 0.816 (0.791–0.841) | 0.715 (0.685–0.745) |
| Landmark at 1 year | 10-year | 8,130 | 230 | 0.811 (0.787–0.836) | 0.721 (0.690–0.752) |
| Landmark at 2 years | 10-year | 7,935 | 181 | 0.803 (0.772–0.830) | 0.719 (0.684–0.755) |
| Covariate-dependent censoring weights | 5-year | 8,371 | 275 | 0.819 | 0.721 |
| Participants with complete follow-up | 5-year | 7,637 | 275 | 0.819 (0.795–0.842) | 0.721 (0.693–0.750) |

Landmark analyses include participants who were free of HF and still followed at the landmark; the horizon is 5 years from randomization. In the analysis of the randomized phase (308 events in total), the HR per SD of the 5-year output adjusted for WATCH-DM components was 2.11 (95% CI 1.92–2.32) and Harrell's C-index was 0.815. AUC, area under the receiver operating characteristic curve; HF, heart failure.

**Table S12.** ECG-Flow-HF and PREVENT-HF in the Intended Population of PREVENT-HF

| Population | Horizon, years | Model | n | HF cases | AUC (95% CI) | AUPRC (95% CI) |
| --- | --- | --- | --- | --- | --- | --- |
| Age 30–79 years | 5 | ECG-Flow-HF (10-year output) | 8,325 | 270 | 0.816 (0.792–0.839) | 0.133 (0.110–0.166) |
| Age 30–79 years | 5 | PREVENT-HF | 8,325 | 270 | 0.652 (0.617–0.686) | 0.065 (0.052–0.083) |
| Age 30–79 years | 8 | ECG-Flow-HF (10-year output) | 8,325 | 400 | 0.801 (0.778–0.822) | 0.197 (0.167–0.238) |
| Age 30–79 years | 8 | PREVENT-HF | 8,325 | 400 | 0.660 (0.632–0.687) | 0.098 (0.083–0.118) |
| Age 30–79 years | 10 | ECG-Flow-HF (10-year output) | 8,325 | 473 | 0.787 (0.765–0.809) | 0.233 (0.200–0.279) |
| Age 30–79 years | 10 | PREVENT-HF | 8,325 | 473 | 0.649 (0.620–0.677) | 0.123 (0.105–0.148) |
| No baseline cardiovascular disease | 5 | ECG-Flow-HF (10-year output) | 5,585 | 119 | 0.831 (0.797–0.865) | 0.116 (0.086–0.171) |
| No baseline cardiovascular disease | 5 | PREVENT-HF | 5,585 | 119 | 0.689 (0.643–0.735) | 0.049 (0.036–0.075) |
| No baseline cardiovascular disease | 8 | ECG-Flow-HF (10-year output) | 5,585 | 175 | 0.812 (0.778–0.845) | 0.172 (0.130–0.233) |
| No baseline cardiovascular disease | 8 | PREVENT-HF | 5,585 | 175 | 0.696 (0.655–0.734) | 0.078 (0.060–0.110) |
| No baseline cardiovascular disease | 10 | ECG-Flow-HF (10-year output) | 5,585 | 205 | 0.803 (0.771–0.833) | 0.198 (0.153–0.265) |
| No baseline cardiovascular disease | 10 | PREVENT-HF | 5,585 | 205 | 0.680 (0.640–0.719) | 0.100 (0.075–0.140) |
| Age 30–79 years and no baseline cardiovascular disease | 5 | ECG-Flow-HF (10-year output) | 5,573 | 119 | 0.832 (0.795–0.864) | 0.116 (0.083–0.169) |
| Age 30–79 years and no baseline cardiovascular disease | 5 | PREVENT-HF | 5,573 | 119 | 0.691 (0.642–0.732) | 0.050 (0.036–0.076) |
| Age 30–79 years and no baseline cardiovascular disease | 8 | ECG-Flow-HF (10-year output) | 5,573 | 174 | 0.814 (0.781–0.845) | 0.173 (0.129–0.240) |
| Age 30–79 years and no baseline cardiovascular disease | 8 | PREVENT-HF | 5,573 | 174 | 0.695 (0.659–0.732) | 0.078 (0.061–0.110) |
| Age 30–79 years and no baseline cardiovascular disease | 10 | ECG-Flow-HF (10-year output) | 5,573 | 203 | 0.804 (0.772–0.834) | 0.199 (0.151–0.268) |
| Age 30–79 years and no baseline cardiovascular disease | 10 | PREVENT-HF | 5,573 | 203 | 0.678 (0.638–0.716) | 0.099 (0.074–0.141) |

PREVENT-HF was developed for adults aged 30–79 years without cardiovascular disease. AUC, area under the receiver operating characteristic curve; AUPRC, area under the precision–recall curve; HF, heart failure.

**Table S13.** Calibration of ECG-Flow-HF, WATCH-DM and PREVENT-HF

| Horizon, years | Risk | Mean predicted risk, % | Observed risk, % | O/E (95% CI) | Calibration slope (95% CI) |
|---|---|---|---|---|---|
| 3 | raw output | 4.9 | 2.1 | 0.421 (0.360–0.476) | 2.02 (1.74–2.30) |
| 5 | raw output | 15.5 | 3.4 | 0.219 (0.194–0.240) | 1.99 (1.77–2.20) |
| 5 | MESA-calibrated (external formula) | 4.0 | 3.4 | 0.857 (0.763–0.944) | 1.22 (1.09–1.35) |
| 5 | recalibrated in ACCORD | 3.4 | 3.4 | 0.996 (0.884–1.098) | 1.11 (1.01–1.21) |
| 5 | WATCH-DM + ECG-Flow-HF, recalibrated | 3.4 | 3.4 | 0.998 (0.889–1.100) | 1.09 (1.00–1.18) |
| 5 | WATCH-DM published group risk | 7.3 | 3.4 | 0.461 (0.412–0.505) | 1.04 (0.84–1.23) |
| 10 | raw output | 51.3 | 6.8 | 0.133 (0.122–0.145) | 2.10 (1.91–2.30) |
| 10 | MESA-calibrated (external formula) | 8.6 | 6.8 | 0.791 (0.725–0.862) | 1.09 (0.99–1.19) |
| 10 | recalibrated in ACCORD | 6.9 | 6.8 | 0.992 (0.910–1.081) | 1.04 (0.94–1.14) |
| 10 | WATCH-DM + ECG-Flow-HF, recalibrated | 6.9 | 6.8 | 0.996 (0.915–1.081) | 1.03 (0.95–1.12) |
| 10 | PREVENT-HF published 10-year risk | 12.6 | 6.8 | 0.545 (0.500–0.590) | 1.11 (0.91–1.31) |

8,371 participants with complete PREVENT-HF and WATCH-DM inputs. Observed risk is the Aalen–Johansen cumulative incidence. "MESA-calibrated" risks use the external formula without refitting; "recalibrated in ACCORD" risks were cross-fitted. O/E, observed-to-expected ratio.

**Table S14.** Calibration of the External Formula by Subgroup

| Horizon, years | Subgroup | n | HF events | Observed risk, % | Mean predicted risk, % | O/E (95% CI) | Calibration slope (95% CI) | AUC |
|---|---|---|---|---|---|---|---|---|
| 5 | all | 8,371 | 275 | 3.4 | 4.0 | 0.86 (0.76–0.95) | 1.22 (1.09–1.35) | 0.818 |
| 5 | Age <65 | 5,567 | 147 | 2.7 | 3.5 | 0.78 (0.66–0.91) | 1.31 (1.13–1.49) | 0.833 |
| 5 | Age ≥65 | 2,804 | 128 | 4.7 | 4.9 | 0.97 (0.82–1.12) | 1.08 (0.88–1.28) | 0.785 |
| 5 | Female | 3,230 | 83 | 2.7 | 3.7 | 0.72 (0.58–0.89) | 1.19 (0.95–1.43) | 0.806 |
| 5 | Male | 5,141 | 192 | 3.8 | 4.1 | 0.93 (0.80–1.06) | 1.22 (1.06–1.38) | 0.822 |
| 5 | Black | 1,535 | 55 | 3.8 | 3.9 | 0.98 (0.75–1.22) | 1.28 (0.99–1.58) | 0.815 |
| 5 | Hispanic | 625 | 13 | 2.2 | 3.3 | 0.67 (0.32–1.02) | 1.73 (1.23–2.24) | 0.94 |
| 5 | Other | 930 | 18 | 2.0 | 3.1 | 0.64 (0.39–0.95) | 1.30 (0.69–1.91) | 0.836 |
| 5 | White | 5,281 | 189 | 3.7 | 4.2 | 0.87 (0.76–0.99) | 1.15 (1.00–1.31) | 0.801 |
| 5 | Intensive glycaemia | 4,164 | 148 | 3.7 | 4.0 | 0.91 (0.78–1.06) | 1.10 (0.93–1.27) | 0.795 |
| 5 | Standard glycaemia | 4,207 | 127 | 3.1 | 3.9 | 0.80 (0.66–0.93) | 1.37 (1.17–1.58) | 0.844 |
| 5 | BP trial: intensive | 1,897 | 51 | 2.8 | 3.8 | 0.73 (0.53–0.92) | 1.03 (0.72–1.35) | 0.774 |
| 5 | BP trial: standard | 1,945 | 62 | 3.3 | 3.9 | 0.85 (0.65–1.07) | 1.27 (1.01–1.54) | 0.823 |
| 5 | Lipid trial: fibrate | 2,272 | 72 | 3.3 | 4.1 | 0.80 (0.62–0.96) | 1.17 (0.93–1.42) | 0.818 |
| 5 | Lipid trial: placebo | 2,257 | 90 | 4.1 | 4.0 | 1.02 (0.81–1.21) | 1.37 (1.12–1.61) | 0.84 |
| 5 | CKD (eGFR <60 or UACR ≥30) | 2,968 | 186 | 6.5 | 5.2 | 1.25 (1.08–1.41) | 0.99 (0.82–1.15) | 0.764 |
| 5 | No CKD | 5,067 | 82 | 1.7 | 3.3 | 0.51 (0.40–0.61) | 1.41 (1.16–1.65) | 0.845 |
| 5 | No obesity (BMI <30) | 3,149 | 88 | 2.9 | 3.5 | 0.83 (0.67–1.00) | 1.28 (1.04–1.51) | 0.838 |
| 5 | Obesity (BMI ≥30) | 5,222 | 187 | 3.7 | 4.2 | 0.87 (0.77–0.99) | 1.19 (1.03–1.35) | 0.806 |
| 5 | AF / flutter | 90 | 9 | - | - | - | - | - |
| 5 | No AF / flutter | 8,231 | 263 | 3.3 | 3.8 | 0.86 (0.77–0.96) | 1.25 (1.11–1.38) | 0.819 |
| 5 | inside 1st-99th centile of MESA (0.02-0.35) | 7,992 | 204 | 2.6 | 3.3 | 0.80 (0.69–0.90) | 1.26 (1.07–1.45) | 0.789 |
| 5 | above the MESA 99th centile (> 0.35) | 370 | 71 | 19.9 | 18.7 | 1.06 (0.84–1.29) | 0.68 (−0.06–1.42) | 0.579 |
| 5 | below the MESA 1st centile (< 0.02) | 9 | 0 | - | - | - | - | - |
| 10 | all | 8,371 | 481 | 6.8 | 8.6 | 0.79 (0.73–0.86) | 1.09 (0.99–1.19) | 0.787 |
| 10 | Age <65 | 5,567 | 253 | 5.4 | 7.5 | 0.72 (0.63–0.80) | 1.20 (1.06–1.34) | 0.802 |
| 10 | Age ≥65 | 2,804 | 228 | 9.7 | 10.8 | 0.89 (0.79–1.00) | 0.91 (0.76–1.06) | 0.749 |
| 10 | Female | 3,230 | 154 | 5.8 | 8.0 | 0.73 (0.62–0.84) | 1.04 (0.86–1.23) | 0.775 |
| 10 | Male | 5,141 | 327 | 7.5 | 9.1 | 0.82 (0.75–0.91) | 1.10 (0.98–1.22) | 0.79 |
| 10 | Black | 1,535 | 87 | 6.8 | 8.0 | 0.86 (0.68–1.02) | 1.19 (0.95–1.42) | 0.8 |
| 10 | Hispanic | 625 | 22 | 4.9 | 6.9 | 0.71 (0.43–1.01) | 0.94 (0.43–1.46) | 0.709 |
| 10 | Other | 930 | 35 | 4.7 | 6.7 | 0.71 (0.48–0.95) | 1.00 (0.64–1.36) | 0.783 |
| 10 | White | 5,281 | 337 | 7.4 | 9.4 | 0.79 (0.70–0.86) | 1.09 (0.96–1.21) | 0.786 |
| 10 | Intensive glycaemia | 4,164 | 231 | 6.4 | 8.8 | 0.73 (0.65–0.82) | 1.05 (0.91–1.20) | 0.787 |

*Continued on next page*

*Table S14(continued)*

| Horizon, years | Subgroup | n | HF events | Observed risk, % | Mean predicted risk, % | O/E (95% CI) | Calibration slope (95% CI) | AUC |
| --- | --- | --- | --- | --- | --- | --- | --- | --- |
| 10 | Standard glycaemia | 4,207 | 250 | 7.2 | 8.5 | 0.85 (0.74–0.95) | 1.12 (0.98–1.26) | 0.786 |
| 10 | BP trial: intensive | 1,897 | 95 | 6.1 | 8.3 | 0.73 (0.60–0.86) | 0.92 (0.70–1.14) | 0.757 |
| 10 | BP trial: standard | 1,945 | 105 | 6.7 | 8.4 | 0.80 (0.67–0.95) | 1.03 (0.81–1.24) | 0.763 |
| 10 | Lipid trial: fibrate | 2,272 | 139 | 7.2 | 8.9 | 0.81 (0.68–0.94) | 1.14 (0.96–1.33) | 0.804 |
| 10 | Lipid trial: placebo | 2,257 | 142 | 7.2 | 8.9 | 0.81 (0.69–0.94) | 1.21 (1.01–1.40) | 0.808 |
| 10 | CKD (eGFR $<$60 or UACR $\geq$30) | 2,968 | 293 | 11.5 | 11.1 | 1.03 (0.93–1.15) | 0.86 (0.73–1.00) | 0.729 |
| 10 | No CKD | 5,067 | 177 | 4.4 | 7.3 | 0.60 (0.52–0.68) | 1.22 (1.05–1.39) | 0.812 |
| 10 | No obesity (BMI $<$30) | 3,149 | 148 | 5.5 | 7.6 | 0.73 (0.62–0.85) | 1.04 (0.87–1.21) | 0.787 |
| 10 | Obesity (BMI $\geq$30) | 5,222 | 333 | 7.6 | 9.3 | 0.82 (0.74–0.90) | 1.11 (0.98–1.23) | 0.783 |
| 10 | AF / flutter | 90 | 15 | 19.3 | 23.9 | 0.81 (0.46–1.18) | 0.77 (−0.08–1.63) | 0.704 |
| 10 | No AF / flutter | 8,231 | 462 | 6.7 | 8.4 | 0.80 (0.73–0.87) | 1.11 (1.00–1.21) | 0.786 |
| 10 | inside 1st-99th centile of MESA (0.11-0.82) | 7,984 | 382 | 5.7 | 7.4 | 0.77 (0.70–0.85) | 1.12 (0.98–1.26) | 0.759 |
| 10 | above the MESA 99th centile ($>$ 0.82) | 380 | 99 | 31.3 | 35.7 | 0.88 (0.74–1.02) | 0.76 (0.05–1.46) | 0.574 |
| 10 | below the MESA 1st centile ($<$ 0.11) | 7 | 0 | - | - | - | - | - |

Not estimated (-) where there were fewer than 10 HF events. The last rows at each horizon divide participants by whether the ECG-Flow-HF output lay within the 1st to 99th centile of the outputs in MESA. O/E, observed-to-expected ratio.

**Table S15.** Risk Reclassification After Adding ECG-Flow-HF to WATCH-DM and PREVENT-HF

| **Comparison** | **Continuous NRI (95% CI)** | | | **Categorical NRI (95% CI)** | | | **IDI (95% CI)** |
|---|---|---|---|---|---|---|---|
| | **Events** | **Non-events** | **Total** | **Events** | **Non-events** | **Total** | |
| **5-year HF (275 cases, 7,536 non-events; risk categories <2.5%, 2.5% to <5%, 5% to <10%, ≥10%)** | | | | | | | |
| WATCH-DM + ECG-Flow-HF vs WATCH-DM | 0.351 (0.236 to 0.461) | 0.428 (0.408 to 0.449) | 0.779 (0.662 to 0.892) | 0.312 (0.222 to 0.398) | 0.112 (0.097 to 0.126) | 0.424 (0.334 to 0.557) | 0.0388 (0.0301 to 0.0478) |
| PREVENT-HF + ECG-Flow-HF vs PREVENT-HF | 0.381 (0.269 to 0.486) | 0.462 (0.442 to 0.481) | 0.842 (0.729 to 0.950) | 0.399 (0.311 to 0.480) | 0.215 (0.199 to 0.231) | 0.614 (0.524 to 0.699) | 0.0486 (0.0388 to 0.0587) |
| **10-year HF (481 cases, 3,587 non-events; risk categories <5%, 5% to <10%, 10% to <20%, ≥20%)** | | | | | | | |
| WATCH-DM + ECG-Flow-HF vs WATCH-DM | 0.386 (0.299 to 0.470) | 0.336 (0.303 to 0.367) | 0.722 (0.628 to 0.813) | 0.346 (0.281 to 0.411) | 0.059 (0.036 to 0.082) | 0.404 (0.335 to 0.473) | 0.0544 (0.0453 to 0.0633) |
| PREVENT-HF + ECG-Flow-HF vs PREVENT-HF | 0.425 (0.342 to 0.506) | 0.350 (0.318 to 0.380) | 0.775 (0.686 to 0.862) | 0.393 (0.322 to 0.463) | 0.143 (0.118 to 0.169) | 0.536 (0.460 to 0.616) | 0.0697 (0.0601 to 0.0795) |

Absolute 5- and 10-year HF risks were estimated with Fine–Gray models using five-fold cross-fitting, for each benchmark alone and with the horizon-matched ECG-Flow-HF output added. NRI and IDI were calculated with inverse-probability-of-censoring weights using the same case and control definitions as the time-dependent AUC; confidence intervals were obtained from 500 bootstrap resamples with predicted risks held fixed. Intervals from a bootstrap in which the models were refitted in each resample are given in Table S16. All total NRI and IDI values had $P < 0.001$. Analyses include 8,371 participants with complete PREVENT-HF and WATCH-DM inputs.

CI, confidence interval; HF, heart failure; IDI, integrated discrimination improvement; NRI, net reclassification improvement.

**Table S16.** Reclassification with Confidence Intervals from a Bootstrap in Which Models Were Refitted

| Horizon, years | Comparison | Categorical NRI, events | Categorical NRI, non-events | Categorical NRI, total | Continuous NRI, total | IDI |
| --- | --- | --- | --- | --- | --- | --- |
| 5 | PREVENT-HF + ECG-Flow-HF vs PREVENT-HF | 0.399 (0.302 to 0.465) | 0.215 (0.158 to 0.278) | 0.614 (0.484 to 0.711) | 0.842 (0.715 to 0.951) | 0.0486 (0.0348 to 0.0644) |
| 5 | WATCH-DM + ECG-Flow-HF vs WATCH-DM | 0.312 (0.222 to 0.400) | 0.112 (0.080 to 0.190) | 0.424 (0.331 to 0.557) | 0.779 (0.658 to 0.896) | 0.0388 (0.0259 to 0.0541) |
| 5 | ECG-Flow-HF vs WATCH-DM | 0.264 (0.147 to 0.356) | 0.102 (0.067 to 0.179) | 0.366 (0.233 to 0.503) | 0.570 (0.376 to 0.749) | 0.0345 (0.0196 to 0.0504) |
| 5 | ECG-Flow-HF vs PREVENT-HF | 0.334 (0.221 to 0.418) | 0.216 (0.161 to 0.275) | 0.550 (0.398 to 0.667) | 0.730 (0.538 to 0.879) | 0.0469 (0.0308 to 0.0642) |
| 10 | PREVENT-HF + ECG-Flow-HF vs PREVENT-HF | 0.393 (0.329 to 0.453) | 0.143 (0.090 to 0.201) | 0.536 (0.432 to 0.625) | 0.775 (0.682 to 0.858) | 0.0697 (0.0537 to 0.0866) |
| 10 | WATCH-DM + ECG-Flow-HF vs WATCH-DM | 0.346 (0.281 to 0.405) | 0.059 (0.012 to 0.129) | 0.404 (0.325 to 0.494) | 0.722 (0.621 to 0.803) | 0.0544 (0.0402 to 0.0694) |
| 10 | ECG-Flow-HF vs WATCH-DM | 0.271 (0.197 to 0.341) | 0.051 (0.004 to 0.122) | 0.323 (0.222 to 0.441) | 0.574 (0.437 to 0.691) | 0.0451 (0.0275 to 0.0619) |
| 10 | ECG-Flow-HF vs PREVENT-HF | 0.338 (0.265 to 0.412) | 0.140 (0.090 to 0.201) | 0.478 (0.368 to 0.590) | 0.654 (0.533 to 0.772) | 0.0665 (0.0492 to 0.0837) |

Risks from cross-fitted Fine–Gray models; 500 bootstrap resamples with models refitted in each. All $P=0.004$, the smallest value attainable with 500 resamples. Risk categories as in Table S15. IDI, integrated discrimination improvement; NRI, net reclassification improvement.

**Table S17.** Net Benefit of Externally Calibrated ECG-Flow-HF at Selected Thresholds

| Horizon, years | Threshold, % | Net benefit | Classified high risk, % | vs treat all | vs WATCH-DM integer score | vs WATCH-DM recalibrated in ACCORD | vs PREVENT-HF recalibrated in ACCORD |
|---|---|---|---|---|---|---|---|
| 5 | 5 | 0.0119 | 26.4 | +28.8 (+26.6 to +31.0) | +8.7 (+6.3 to +11.1) | +5.2 (+2.4 to +8.0) | +8.7 (+5.5 to +11.9) |
| 5 | 10 | 0.0057 | 8.8 | +79.1 (+75.8 to +82.4) | +7.7 (+5.1 to +10.5) | +5.4 (+2.9 to +8.1) | +5.3 (+2.7 to +8.1) |
| 5 | 15 | 0.0026 | 3.2 | +139.1 (+135.0 to +143.1) | +14.4 (+11.4 to +17.3) | +2.3 (+0.4 to +4.6) | +2.7 (+0.8 to +4.8) |
| 5 | 20 | 0.0009 | 1.3 | +208.5 (+203.9 to +213.0) | +0.9 (−0.5 to +2.3) | +1.0 (−0.5 to +2.7) | +0.9 (−0.4 to +2.4) |
| 10 | 5 | 0.036 | 54.1 | +16.6 (+14.3 to +18.7) | +16.1 (+13.8 to +18.4) | +8.4 (+5.3 to +11.7) | +12.5 (+9.3 to +15.9) |
| 10 | 10 | 0.0199 | 31 | +55.0 (+51.0 to +58.6) | +29.1 (+24.6 to +33.3) | +7.5 (+3.1 to +11.9) | +13.1 (+8.1 to +17.8) |
| 10 | 15 | 0.0092 | 18.4 | +105.2 (+99.8 to +110.3) | +17.9 (+13.3 to +22.7) | +3.7 (−0.6 to +7.8) | +8.2 (+3.5 to +12.8) |
| 10 | 20 | 0.0056 | 10.2 | +170.0 (+163.5 to +176.3) | +12.2 (+7.7 to +16.7) | +4.0 (−0.0 to +8.1) | +5.4 (+1.0 to +9.9) |

Differences are extra true positives per 1,000 participants (95% CI) at the same number of false positives. The published score is the WATCH-DM group risk at 5 years and the PREVENT-HF risk at 10 years. 2,000 bootstrap resamples.

**Table S18.** Operating Characteristics at Selected Risk Thresholds

| Horizon, years | Rule | Classified high risk, % (95% CI) | Sensitivity, % (95% CI) | Specificity, % (95% CI) | PPV, % (95% CI) | NPV, % (95% CI) | Number needed to screen (95% CI) |
| --- | --- | --- | --- | --- | --- | --- | --- |
| 5 | ECG-Flow-HF, MESA-calibrated 5-y risk $\geq$ 5% | 26.4 (25.4–27.3) | 71.9 (66.7–77.2) | 75.4 (74.5–76.4) | 9.3 (8.1–10.6) | 98.7 (98.4–99.0) | 41 (36–47) |
| 5 | ECG-Flow-HF, MESA-calibrated 5-y risk $\geq$ 10% | 8.8 (8.3–9.4) | 41.0 (35.0–47.1) | 92.4 (91.8–93.0) | 15.9 (13.2–18.8) | 97.8 (97.5–98.2) | 72 (60–88) |
| 5 | WATCH-DM high / very high (score $\geq$ 11; published 5-y risk $\geq$ 9.2%) | 46.4 (45.4–47.5) | 77.5 (72.6–82.5) | 54.6 (53.4–55.6) | 5.6 (4.9–6.4) | 98.6 (98.2–98.9) | 38 (34–44) |
| 5 | ECG-Flow-HF top 46% (same share flagged as WATCH-DM $\geq$ 11) | 46.4 (45.3–47.6) | 89.1 (85.4–92.7) | 55.2 (54.0–56.3) | 6.5 (5.7–7.3) | 99.3 (99.1–99.5) | 33 (29–38) |
| 10 | ECG-Flow-HF, MESA-calibrated 10-y risk $\geq$ 10% | 31.0 (30.0–31.9) | 71.3 (66.8–75.6) | 71.8 (70.4–73.2) | 15.7 (14.1–17.4) | 97.1 (96.6–97.6) | 20 (18–23) |
| 10 | ECG-Flow-HF, MESA-calibrated 10-y risk $\geq$ 20% | 10.2 (9.6–10.8) | 36.2 (31.8–40.4) | 91.9 (91.1–92.8) | 24.8 (21.5–28.3) | 95.1 (94.6–95.7) | 40 (35–47) |
| 10 | PREVENT-HF published 10-y risk $\geq$ 10% | 61.7 (60.6–62.7) | 77.9 (74.1–81.5) | 39.9 (38.3–41.6) | 8.7 (7.9–9.6) | 96.1 (95.3–96.8) | 19 (17–21) |
| 10 | PREVENT-HF published 10-y risk $\geq$ 20% | 10.5 (9.8–11.1) | 22.9 (19.1–26.9) | 90.5 (89.6–91.5) | 15.1 (12.4–17.8) | 94.1 (93.5–94.7) | 64 (53–79) |

ECG-Flow-HF risks are from the external (MESA) formula. NPV, negative predictive value; PPV, positive predictive value.

**Table S19.** Discrimination of ECG-Flow-HF Compared with Conventional ECG Measures

| Model or measure | AUC (95% CI) | AUPRC (95% CI) | ΔAUC vs conventional model (95% CI) | P value | ΔAUPRC vs conventional model (95% CI) | P value |
|---|---|---|---|---|---|---|
| **3-year HF (118 cases; weighted cumulative incidence 1.6%)** | | | | | | |
| ECG-Flow-HF (3-year output) | 0.823 (0.787–0.856) | 0.109 (0.074–0.166) | +0.169 (+0.120 to +0.217) | <0.001 | +0.079 (+0.045 to +0.131) | <0.001 |
| Conventional ECG model (multivariable) | 0.654 (0.607–0.703) | 0.030 (0.023–0.043) | Reference | | Reference | |
| QRS duration | 0.602 (0.551–0.653) | 0.024 (0.018–0.038) | −0.053 (−0.104 to −0.003) | 0.039 | −0.006 (−0.017 to +0.007) | 0.238 |
| Cornell voltage | 0.580 (0.528–0.635) | 0.024 (0.018–0.039) | −0.074 (−0.134 to −0.011) | 0.020 | −0.006 (−0.016 to +0.006) | 0.272 |
| QTc | 0.609 (0.556–0.661) | 0.029 (0.021–0.045) | −0.046 (−0.096 to +0.003) | 0.070 | −0.002 (−0.011 to +0.011) | 0.819 |
| Heart rate | 0.505 (0.450–0.559) | 0.018 (0.014–0.025) | −0.149 (−0.212 to −0.086) | <0.001 | −0.012 (−0.023 to −0.004) | 0.002 |
| PR interval | 0.560 (0.507–0.613) | 0.023 (0.017–0.034) | −0.094 (−0.154 to −0.035) | 0.003 | −0.008 (−0.017 to +0.002) | 0.105 |
| LVH (Minnesota code) | 0.530 (0.501–0.561) | 0.018 (0.015–0.023) | −0.124 (−0.178 to −0.075) | <0.001 | −0.012 (−0.023 to −0.006) | <0.001 |
| Q waves (Minnesota code) | 0.542 (0.505–0.583) | 0.018 (0.015–0.023) | −0.112 (−0.156 to −0.067) | <0.001 | −0.012 (−0.022 to −0.007) | <0.001 |
| AF/flutter (Minnesota code) | 0.500 (0.500–0.500) | 0.016 (0.014–0.019) | −0.154 (−0.203 to −0.107) | <0.001 | −0.014 (−0.025 to −0.008) | <0.001 |
| Complete LBBB | 0.504 (0.500–0.514) | 0.025 (0.014–0.042) | −0.150 (−0.199 to −0.103) | <0.001 | −0.006 (−0.023 to +0.013) | 0.410 |
| **5-year HF (198 cases; weighted cumulative incidence 2.8%)** | | | | | | |
| ECG-Flow-HF (5-year output) | 0.819 (0.792–0.844) | 0.142 (0.111–0.190) | +0.163 (+0.122 to +0.202) | <0.001 | +0.090 (+0.063 to +0.133) | <0.001 |
| Conventional ECG model (multivariable) | 0.656 (0.617–0.696) | 0.052 (0.042–0.067) | Reference | | Reference | |
| QRS duration | 0.596 (0.556–0.637) | 0.038 (0.032–0.050) | −0.060 (−0.098 to −0.021) | 0.004 | −0.013 (−0.026 to −0.003) | 0.015 |
| Cornell voltage | 0.576 (0.535–0.616) | 0.040 (0.032–0.054) | −0.080 (−0.129 to −0.032) | <0.001 | −0.012 (−0.023 to +0.000) | 0.054 |
| QTc | 0.590 (0.548–0.632) | 0.048 (0.037–0.067) | −0.066 (−0.106 to −0.027) | 0.002 | −0.004 (−0.016 to +0.011) | 0.534 |
| Heart rate | 0.543 (0.501–0.586) | 0.033 (0.027–0.041) | −0.113 (−0.166 to −0.061) | <0.001 | −0.019 (−0.033 to −0.008) | 0.002 |
| PR interval | 0.569 (0.529–0.609) | 0.036 (0.029–0.046) | −0.087 (−0.131 to −0.045) | <0.001 | −0.016 (−0.030 to −0.006) | 0.002 |
| LVH (Minnesota code) | 0.517 (0.496–0.538) | 0.029 (0.025–0.034) | −0.139 (−0.178 to −0.100) | <0.001 | −0.023 (−0.037 to −0.015) | <0.001 |
| Q waves (Minnesota code) | 0.557 (0.527–0.589) | 0.033 (0.027–0.039) | −0.099 (−0.136 to −0.062) | <0.001 | −0.019 (−0.032 to −0.011) | <0.001 |
| AF/flutter (Minnesota code) | 0.500 (0.500–0.500) | 0.028 (0.024–0.031) | −0.156 (−0.196 to −0.117) | <0.001 | −0.024 (−0.038 to −0.016) | <0.001 |
| Complete LBBB | 0.502 (0.500–0.508) | 0.032 (0.025–0.043) | −0.153 (−0.193 to −0.114) | <0.001 | −0.019 (−0.036 to −0.006) | 0.009 |
| **10-year HF (364 cases; weighted cumulative incidence 5.9%)** | | | | | | |
| ECG-Flow-HF (10-year output) | 0.780 (0.754–0.805) | 0.224 (0.185–0.269) | +0.157 (+0.124 to +0.189) | <0.001 | +0.126 (+0.089 to +0.163) | <0.001 |
| Conventional ECG model (multivariable) | 0.623 (0.593–0.655) | 0.099 (0.082–0.125) | Reference | | Reference | |
| QRS duration | 0.564 (0.532–0.598) | 0.076 (0.066–0.092) | −0.059 (−0.093 to −0.026) | <0.001 | −0.022 (−0.045 to −0.007) | 0.005 |
| Cornell voltage | 0.536 (0.503–0.570) | 0.075 (0.064–0.097) | −0.087 (−0.123 to −0.048) | <0.001 | −0.024 (−0.046 to −0.005) | 0.019 |
| QTc | 0.566 (0.533–0.597) | 0.089 (0.072–0.113) | −0.057 (−0.091 to −0.025) | <0.001 | −0.010 (−0.029 to +0.006) | 0.234 |
| Heart rate | 0.518 (0.483–0.552) | 0.065 (0.056–0.077) | −0.105 (−0.149 to −0.064) | <0.001 | −0.033 (−0.058 to −0.017) | <0.001 |
| PR interval | 0.562 (0.528–0.595) | 0.080 (0.068–0.098) | −0.061 (−0.094 to −0.029) | 0.002 | −0.019 (−0.041 to −0.002) | 0.035 |
| LVH (Minnesota code) | 0.517 (0.500–0.534) | 0.062 (0.055–0.070) | −0.106 (−0.136 to −0.077) | <0.001 | −0.036 (−0.062 to −0.023) | <0.001 |
| Q waves (Minnesota code) | 0.543 (0.520–0.566) | 0.067 (0.058–0.076) | −0.080 (−0.110 to −0.050) | <0.001 | −0.032 (−0.056 to −0.019) | <0.001 |
| AF/flutter (Minnesota code) | 0.500 (0.500–0.500) | 0.059 (0.053–0.066) | −0.123 (−0.155 to −0.093) | <0.001 | −0.039 (−0.065 to −0.025) | <0.001 |

*Continued on next page*

*Table S19(continued)*

| Model or measure | AUC (95% CI) | AUPRC (95% CI) | ΔAUC vs conventional model (95% CI) | P value | ΔAUPRC vs conventional model (95% CI) | P value |
|---|---|---|---|---|---|---|
| Complete LBBB | 0.501 (0.500–0.504) | 0.061 (0.055–0.069) | −0.122 (−0.153 to −0.092) | <0.001 | −0.037 (−0.063 to −0.022) | <0.001 |
| **Whole follow-up, Harrell's C-index (95% CI)** | | | | | | |
| ECG-Flow-HF (10-year output) | 0.790 (0.769–0.810) | - | - | - | - | - |
| Conventional ECG model (multivariable) | 0.628 (0.599–0.658) | - | - | - | - | - |
| QRS duration | 0.566 (0.537–0.597) | - | - | - | - | - |
| Cornell voltage | 0.545 (0.514–0.575) | - | - | - | - | - |
| QTc | 0.569 (0.539–0.600) | - | - | - | - | - |
| Heart rate | 0.525 (0.494–0.555) | - | - | - | - | - |
| PR interval | 0.560 (0.528–0.591) | - | - | - | - | - |
| LVH (Minnesota code) | 0.517 (0.502–0.533) | - | - | - | - | - |
| Q waves (Minnesota code) | 0.550 (0.527–0.572) | - | - | - | - | - |
| AF/flutter (Minnesota code) | 0.500 (0.500–0.500) | - | - | - | - | - |
| Complete LBBB | 0.502 (0.500–0.505) | - | - | - | - | - |

Analyses include the 7,409 participants with all central ECG Reading Center measures. At each horizon, the horizon-matched ECG-Flow-HF output was used. The conventional ECG model combined QRS duration, Cornell voltage, QTc, heart rate, PR interval and Minnesota-coded LVH, Q waves, AF/flutter and complete LBBB in a Cox model with five-fold cross-fitting. Time-dependent AUC and AUPRC were estimated with inverse-probability-of-censoring weights; differences (Δ) and two-sided P values were obtained from 2,000 paired bootstrap resamples. Heart rate is the rate from the central ECG reading. An AUC of 0.500 for AF/flutter reflects that very few participants had AF or flutter on the baseline ECG.

AF, atrial fibrillation; AUC, area under the receiver operating characteristic curve; AUPRC, area under the precision–recall curve; CI, confidence interval; ECG, electrocardiogram; HF, heart failure; LBBB, left bundle branch block; LVH, left ventricular hypertrophy; QTc, corrected QT interval.

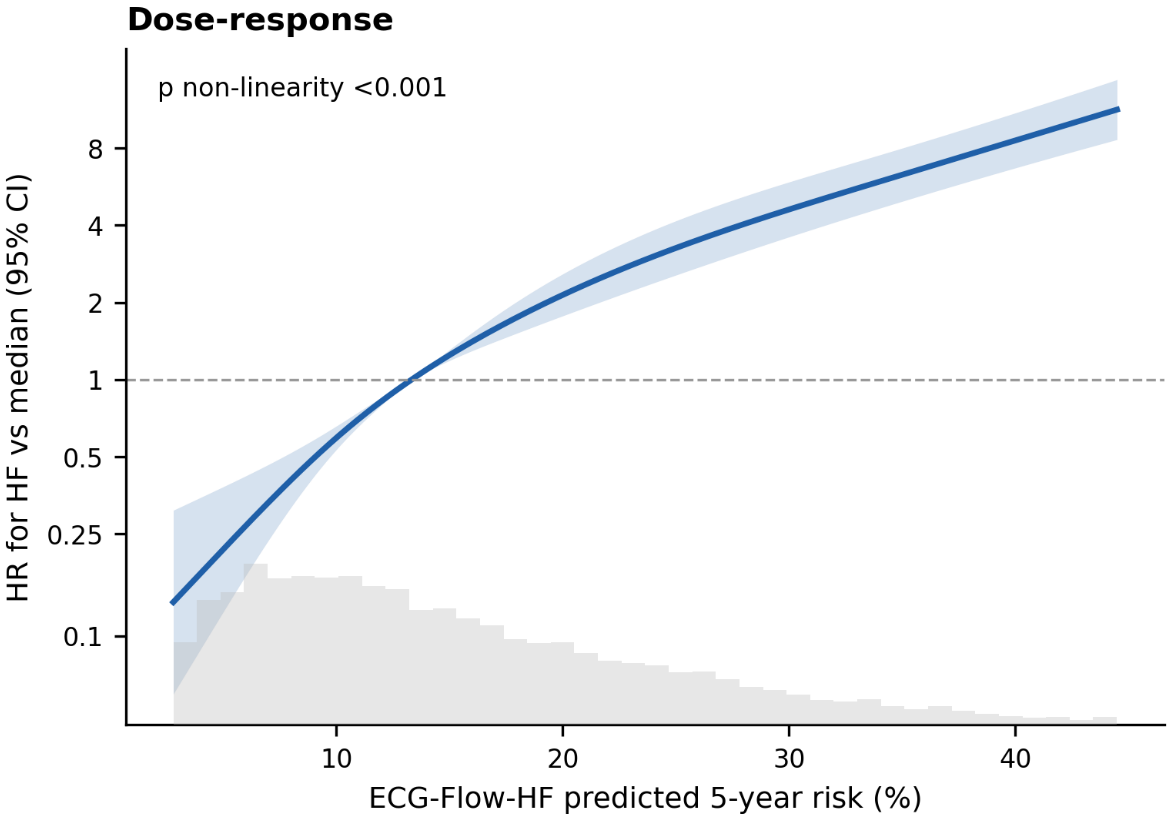

**Figure S1.** Association Between ECG-Flow-HF Predicted Risk and Incident Heart Failure

HRs (95% CI) for incident HF across the ECG-Flow-HF predicted 5-year risk, from a cause-specific Cox model with restricted cubic splines (knots at the 5th, 35th, 65th and 95th percentiles) adjusted for age and sex, with the median predicted risk as the reference. The shaded band shows the 95% CI and the grey histogram the distribution of predicted risk. P for non-linearity $<0.001$. The same analysis after complementary log–log transformation of the output is shown in Figure S2.

CI, confidence interval; HF, heart failure; HR, hazard ratio.

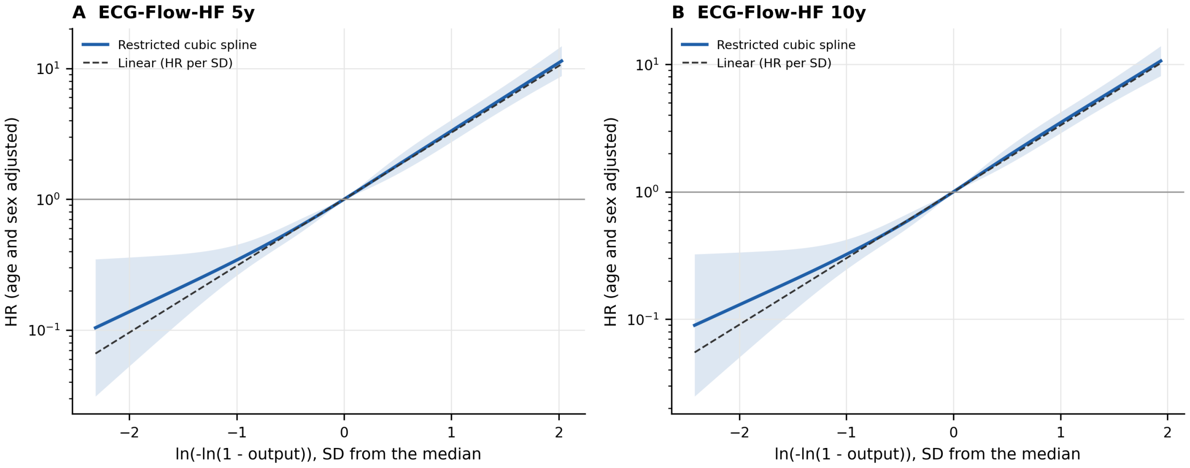

**Figure S2.** Association Between the ECG-Flow-HF Output and Incident Heart Failure on the Complementary Log–Log Scale

HRs (95% CI) for incident HF across $\ln(-\ln(1 - \text{output}))$, in SD from the median, for the 5-year (A) and 10-year (B) outputs, from Cox models with restricted cubic splines adjusted for age and sex. The dashed line shows the linear fit (HR per SD). HF, heart failure; HR, hazard ratio.

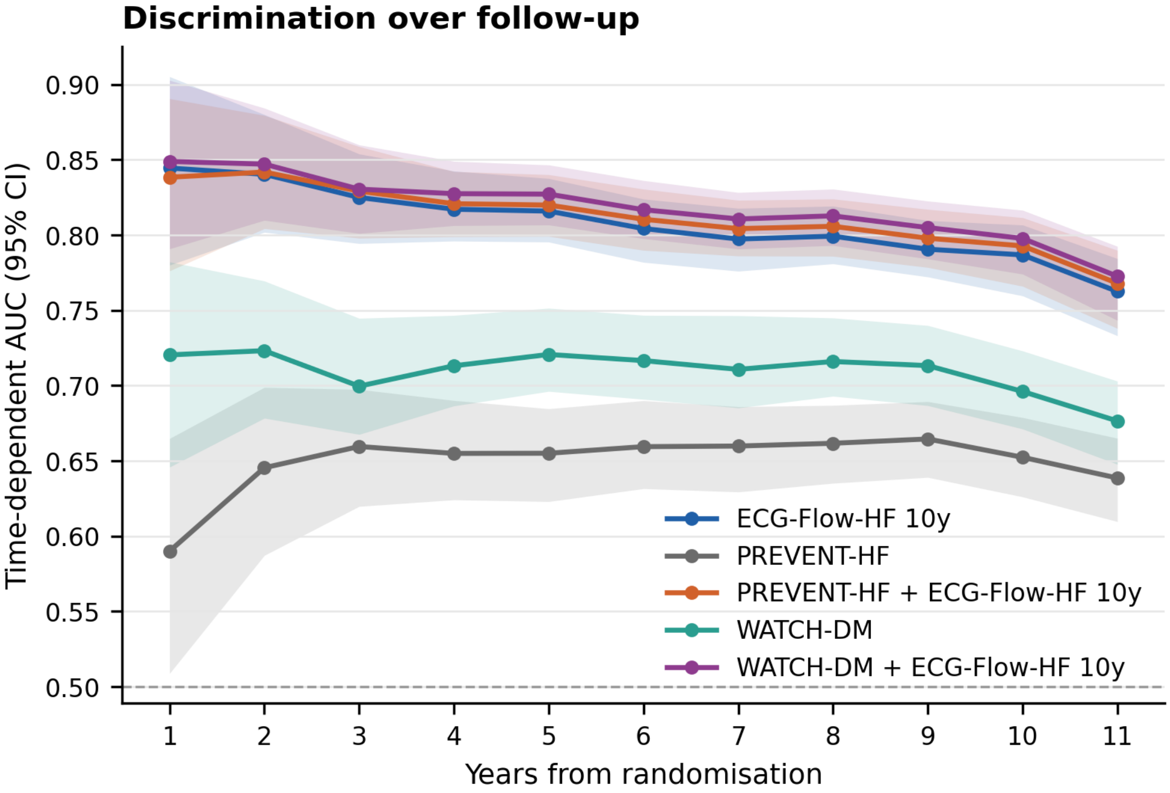

**Figure S3.** Time-Dependent AUC by Year of Follow-up

Time-dependent AUC of the ECG-Flow-HF 10-year output, PREVENT-HF, WATCH-DM and the combined models for each year of follow-up, with 95% bootstrap confidence bands. AUC, area under the receiver operating characteristic curve.

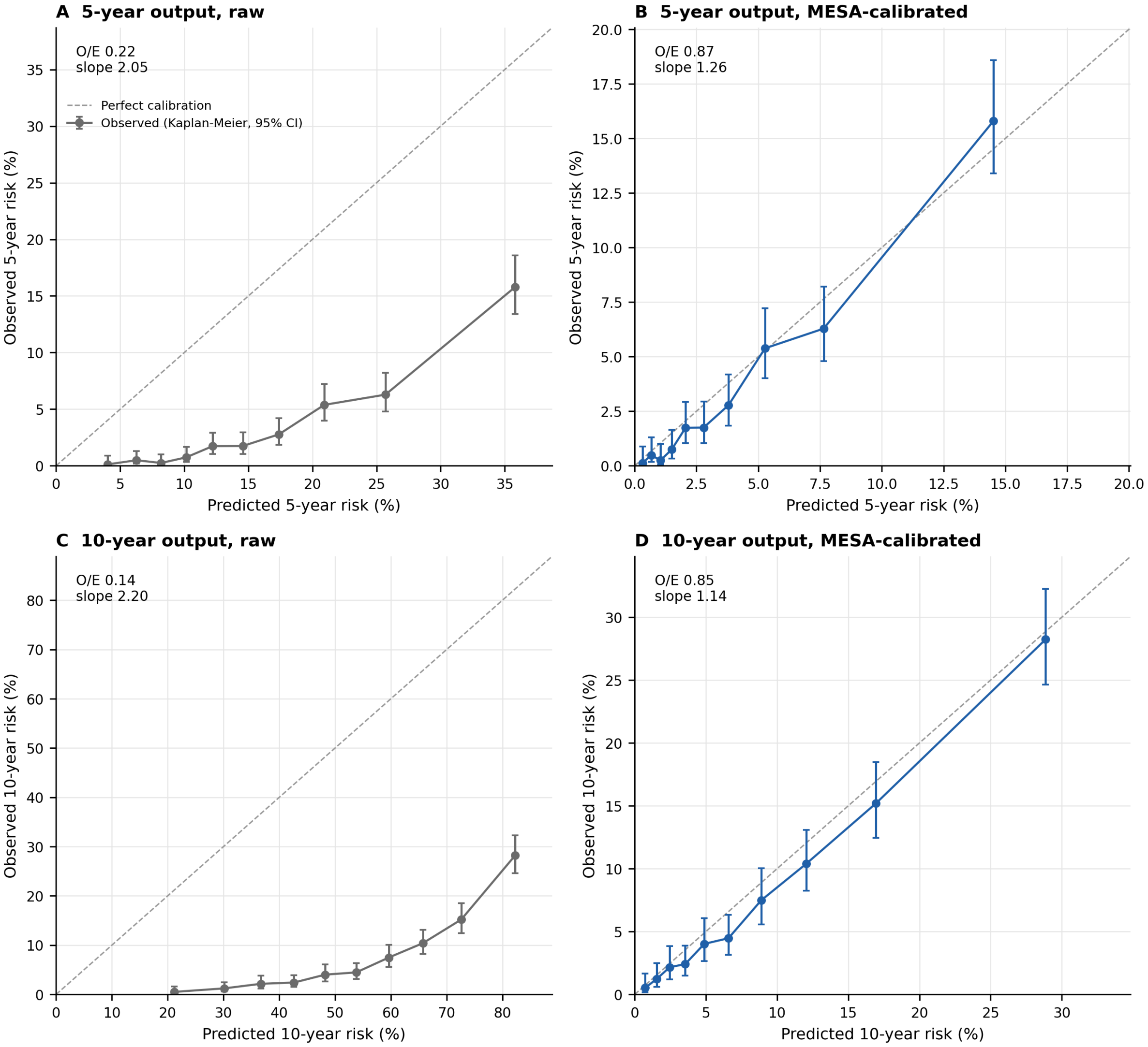

**Figure S4.** Calibration of ECG-Flow-HF Before and After External Recalibration

Observed against predicted risk by tenth of predicted risk for the raw ECG-Flow-HF output (A, C) and after conversion to absolute risk with the recalibration formula derived in MESA and applied without refitting (B, D), at 5 years (A, B) and 10 years (C, D). Points show the observed risk with 95% CIs; the dashed line shows perfect calibration. CI, confidence interval; MESA, Multi-Ethnic Study of Atherosclerosis; O/E, observed-to-expected ratio.

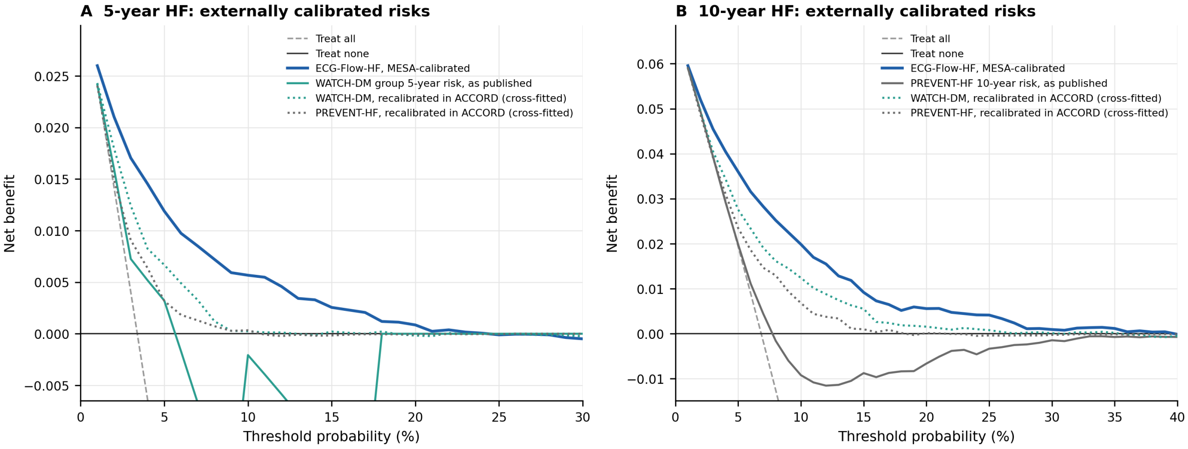

**Figure S5.** Decision Curves with Externally Calibrated Risks

Net benefit for 5-year (A) and 10-year (B) HF. ECG-Flow-HF risks are from the external (MESA) formula without refitting in ACCORD. Comparators are the published WATCH-DM group risk (5 years) or PREVENT-HF risk (10 years), and WATCH-DM and PREVENT-HF recalibrated in ACCORD by cross-fitting. Net benefit was estimated with the Aalen–Johansen cumulative incidence. HF, heart failure.

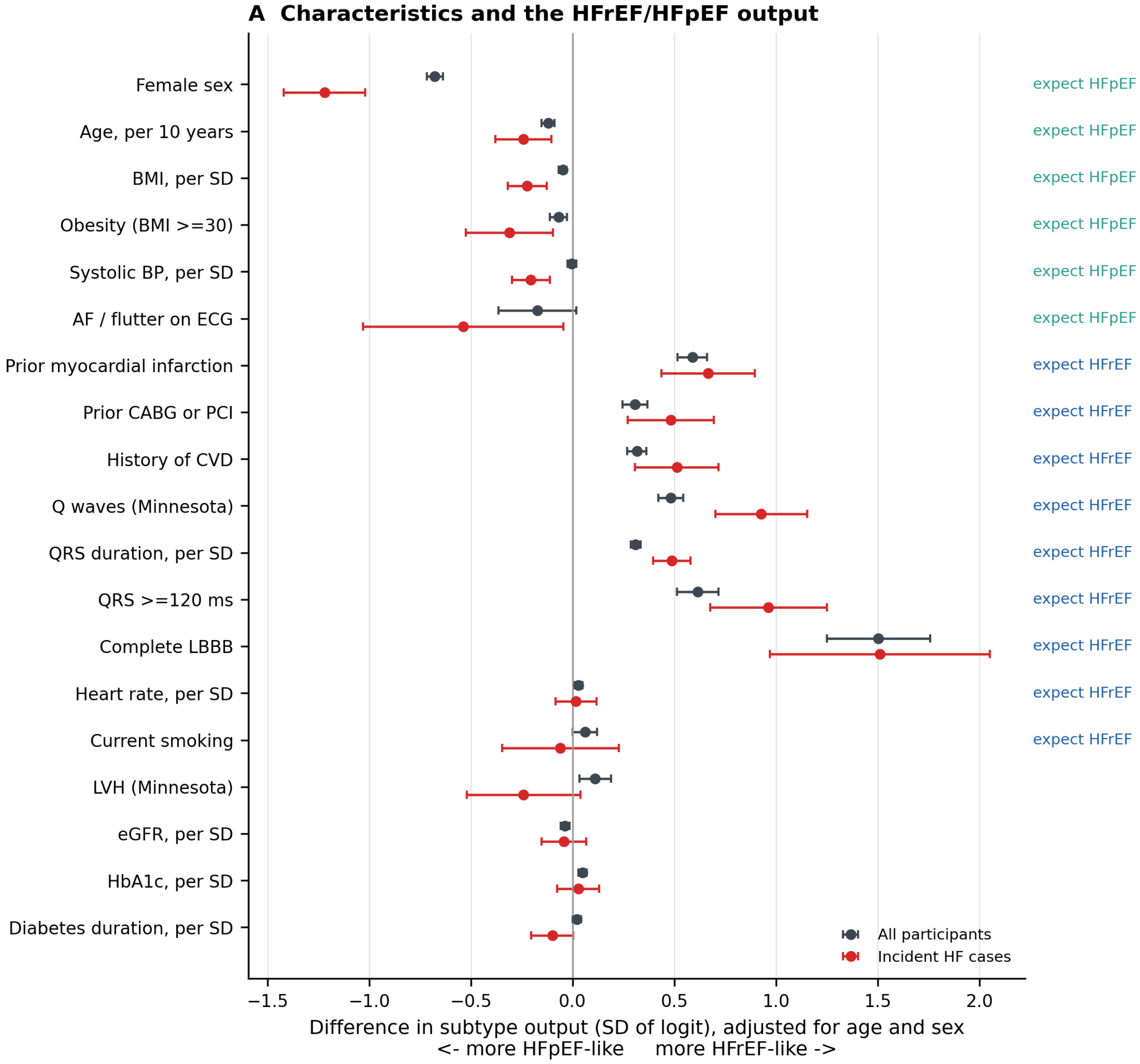

**Figure S6.** Construct Validity of the ECG-Flow-HF Subtype Output

(A) Age- and sex-adjusted differences in the standardized logit of the subtype output (probability of an HFrEF-like phenotype) by clinical and ECG characteristics, in all participants (black; n = 8,458) and in participants who developed HF (red; n = 521), with 95% CIs. Negative values indicate a more HFpEF-like output and positive values a more HFrEF-like output; the pre-specified expected direction is shown on the right.

AF, atrial fibrillation; AUC, area under the receiver operating characteristic curve; BMI, body mass index; BP, blood pressure; CABG, coronary artery bypass grafting; CI, confidence interval; CVD, cardiovascular disease; ECG, electrocardiogram; eGFR, estimated glomerular filtration rate; HbA1c, glycated hemoglobin; HF, heart failure; HFpEF, HF with preserved ejection fraction; HFrEF, HF with reduced ejection fraction; IQR, interquartile range; LBBB, left bundle branch block; LVH, left ventricular hypertrophy; MI, myocardial infarction; PCI, percutaneous coronary intervention; SD, standard deviation.

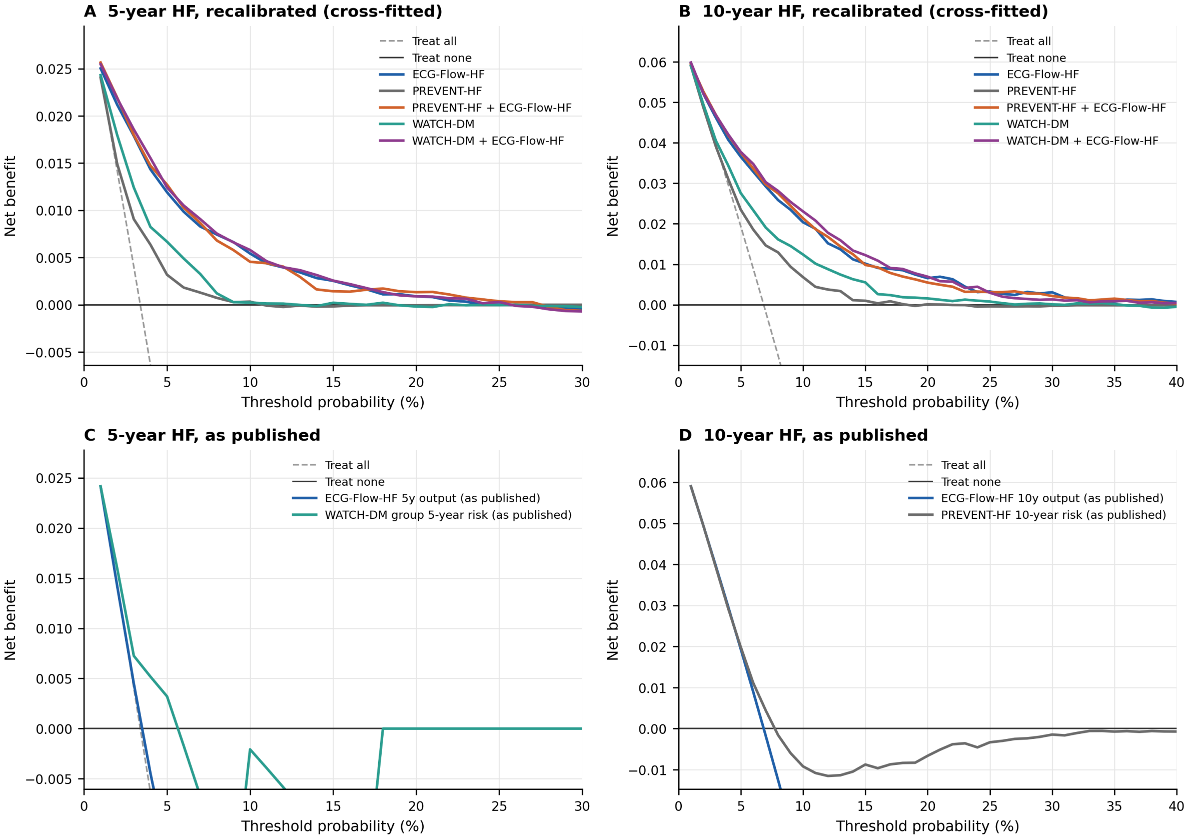

**Figure S7.** Decision Curve Analysis for 5-Year and 10-Year Heart Failure

Net benefit across threshold probabilities for 5-year (A, C) and 10-year (B, D) HF. Panels A and B use recalibrated, five-fold cross-fitted risks for ECG-Flow-HF, WATCH-DM, PREVENT-HF and the combined models; panels C and D use the published risks of the ECG-Flow-HF output, the WATCH-DM score group (5-year risk) and PREVENT-HF (10-year risk) without recalibration. Net benefit was estimated with the Aalen–Johansen cumulative incidence of HF, with death without HF as a competing event; treat-all and treat-none strategies are shown as references. Analyses include 8,371 participants with complete PREVENT-HF and WATCH-DM inputs.

HF, heart failure.

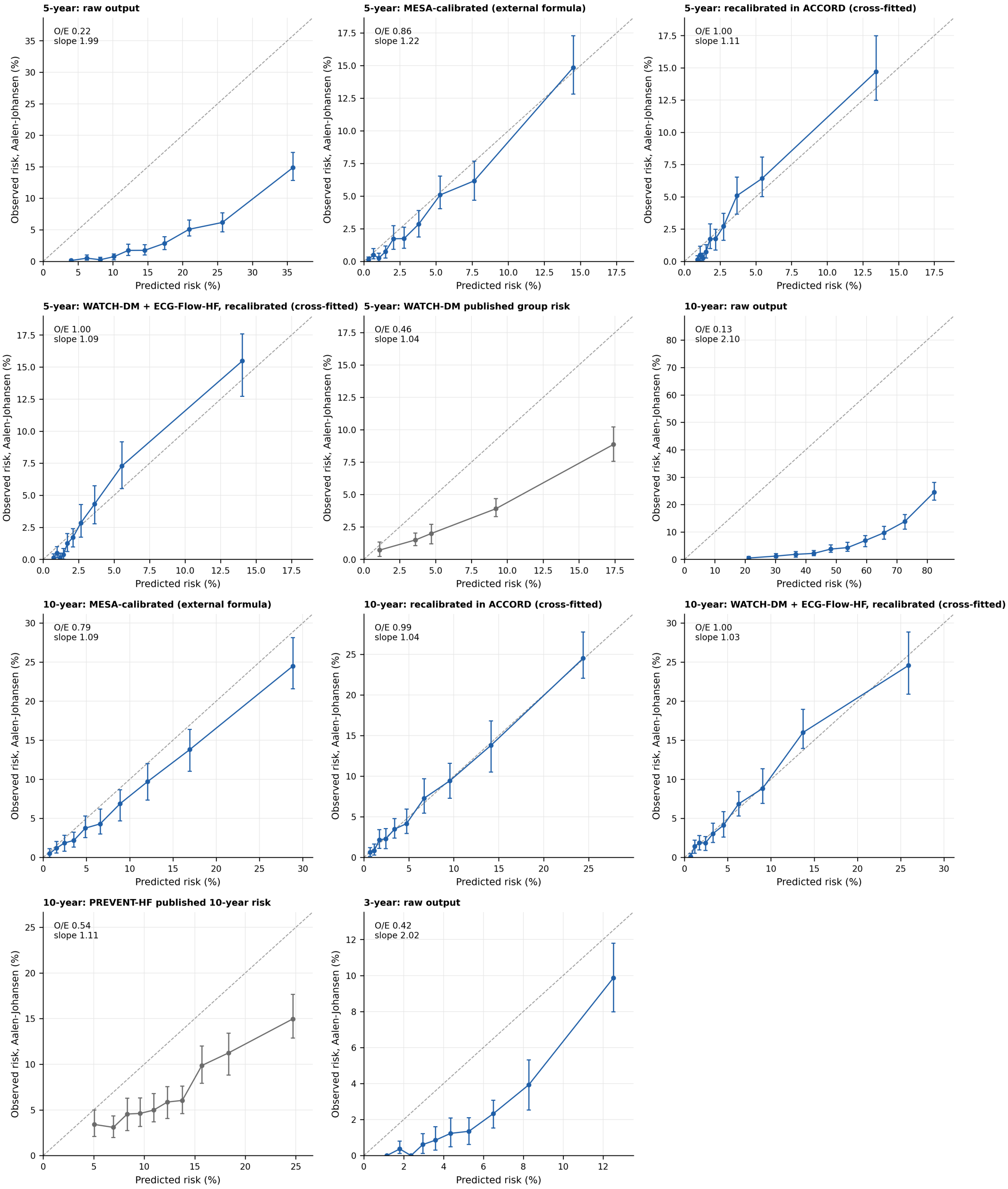

**Figure S8.** Calibration Before and After Recalibration

Observed against predicted risk by tenth of predicted risk for the raw ECG-Flow-HF output, the externally calibrated risk (MESA formula, not refitted) and the risk recalibrated in ACCORD by cross-fitting, together with the published WATCH-DM and PREVENT-HF risks. [Complete the panel descriptions from the figure.]
